# Incremental Value of Overnight Smart Ring Photoplethysmography Over Demographics for Cardiometabolic Blood Markers: Development and Evaluation Study

**DOI:** 10.64898/2026.12.04.26369673

**Authors:** Nihav Dhawale, Ankit Agarwal, Kanika Gupta, Arnesh Gade, Mukul Mittal, Mohit Kumar, Vinayak Narasimhan

## Abstract

**Background:** Wearables record the pulse waveform nightly, but its relation to cardiometabolic blood markers is poorly described. Few studies report what a model of this signal adds to demographics in the same people.

**Objective:** We aimed to measure what a model of overnight smart ring photoplethysmography (PPG) adds to demographics, defined as age, sex and body mass index (BMI), in classifying a raised hemoglobin A1c (HbA1c) or fasting glucose. We also aimed to relate the model’s PPG component to glycemic and lipid markers.

**Methods:** We developed a logistic regression model on age, sex, BMI and overnight ring PPG in 6,366 people and fixed its weights. We then evaluated it against their own laboratory results in 932 adults without reported diabetes, enrolled in an observational study, who took no part in its development. A raised result was an HbA1c of 5.7% or more or a fasting glucose of 100 mg/dL or more. The primary quantity was the difference in area under the receiver operating characteristic curve (AUC) between the model and a logistic regression on age, sex and BMI. In exploratory analyses, we related the model’s PPG component to HbA1c, fasting glucose and the standard lipid panel by partial rank correlation. We report 95% confidence intervals (CIs).

**Results:** A raised result was found in 218 of 932 adults (23.4%). Given age, sex and BMI, the PPG component was associated with HbA1c (partial rank correlation +0.14, 95% CI +0.07 to +0.20; n=774). It was also associated with triglycerides (+0.14, 95% CI +0.07 to +0.20; n=770) and high-density lipoprotein (HDL) cholesterol (−0.23, 95% CI −0.30 to −0.16; n=764). It was not associated with low-density lipoprotein cholesterol (−0.01, 95% CI −0.09 to +0.06; n=762) or total cholesterol (−0.03, 95% CI −0.11 to +0.04; n=774). The development holdout showed the same pattern, as did lipids in 242 adults outside both cohorts, less precisely. For classifying a raised result, the AUC was 0.740 (95% CI 0.706 to 0.773) for the model and 0.729 (95% CI 0.694 to 0.761) for age, sex and BMI (difference +0.011, 95% CI −0.006 to +0.027). The difference was +0.025 (95% CI 0.000 to +0.049) in the 472 adults with red and infrared light recorded throughout. In the main set, mean overnight heart rate gave similar correlations, and with it held fixed the component kept +0.08 with HbA1c and −0.15 with HDL cholesterol.

**Conclusions:** Overnight ring PPG was associated with HbA1c, triglycerides and HDL cholesterol beyond age, sex and BMI, partly through heart rate. For classifying a raised glucose marker, the model added +0.011 in AUC to demographics, with an interval including zero. To our knowledge, this is the first report relating a smart ring’s sleep pulse waveform to these laboratory markers.

**Trial Registration:** Clinical Trials Registry of India CTRI/2026/08/115584

## Introduction

In 2024, 43% of adults with diabetes worldwide were undiagnosed [1]. In the United States, 115 million adults had prediabetes in 2023, and about one in five of them had been told so [2]. Finding these people takes a blood test, and questionnaires help decide whom to test. The risk test of the American Diabetes Association reached an area under the receiver operating characteristic curve (AUC) of 0.72 to 0.74 for prediabetes in a national survey [3].

Raised glucose seldom occurs alone. It clusters with high triglycerides and low high-density lipoprotein (HDL) cholesterol, whose ratio helps to identify insulin resistance [4]. The autonomic nervous system is tied to the same cluster. Higher resting heart rate predicts type 2 diabetes [5, 6], and lower heart rate variability accompanies prediabetes as well as diabetes [7]. Heart rate also rises with triglycerides and falls with HDL cholesterol in the general population [8]. In ring data, nocturnal heart rate was associated with glucose [9], and a fitness estimate built on it with HbA1c, triglycerides and HDL cholesterol [10].

Heart rate and other signals from smartphones and wearables have been linked to diabetes, with AUCs of 0.74 to 0.88 for prevalent or self-reported diabetes [11–13]. Diagnosed diabetes is, however, a more advanced state than the raised hemoglobin A1c (HbA1c) or glucose that blood tests find in undiagnosed adults. Nor do these figures show what the sensor adds to age, sex and body mass index (BMI).

Age, sex and BMI already classify raised glucose markers moderately well, so a sensor model has to be compared with them in the same people. A study of wrist-worn devices did this against laboratory HbA1c of 5.7% or more in 778 people [14]. Demographics, there age, sex, BMI and race, reached an AUC of 0.731. Engineered features from five sensors raised it by 0.011, and a foundation model pretrained on 5 million people did not raise it. In a smartphone study, a photoplethysmography (PPG) score raised the AUC of age, sex, race and BMI from 0.801 to 0.830 [11]. Neither study gave an interval for the difference.

Two questions remain. The first is whether the wrist study’s small gain is specific to its models, which read one-minute summaries of the sensors and not the pulse waveform [14]. The second is what such a model responds to. A model trained on a glucose label may reflect the wider cardiometabolic state that heart rate marks, which can be tested against blood lipids. A smart ring records the waveform at the finger during sleep in green, red and infrared light, and the longer wavelengths reach deeper vessels [15–18]. We therefore also asked whether the red and infrared channels carry information that green light and heart rate do not.

We developed a model that combines age, sex, BMI and overnight ring PPG to classify raised HbA1c or fasting glucose, and fixed its weights. We then evaluated it in 932 adults who took no part in its development, against their own laboratory results. The primary quantity, named in the protocol, was the model’s gain over age, sex and BMI in discrimination. We also related the model’s PPG component to glycemic and lipid markers, and separated the contributions of heart rate and of the red and infrared channels.

## Methods

### Study Design

The study had two parts (Figure 1). In the first, a model was developed on data that Ultrahuman already held, and its weights were fixed. In the second, adults enrolled in an observational study inside the Ultrahuman app and contributed ring recordings during sleep. We evaluated the model in the second group against the participants’ own laboratory results.

**Figure 1.**
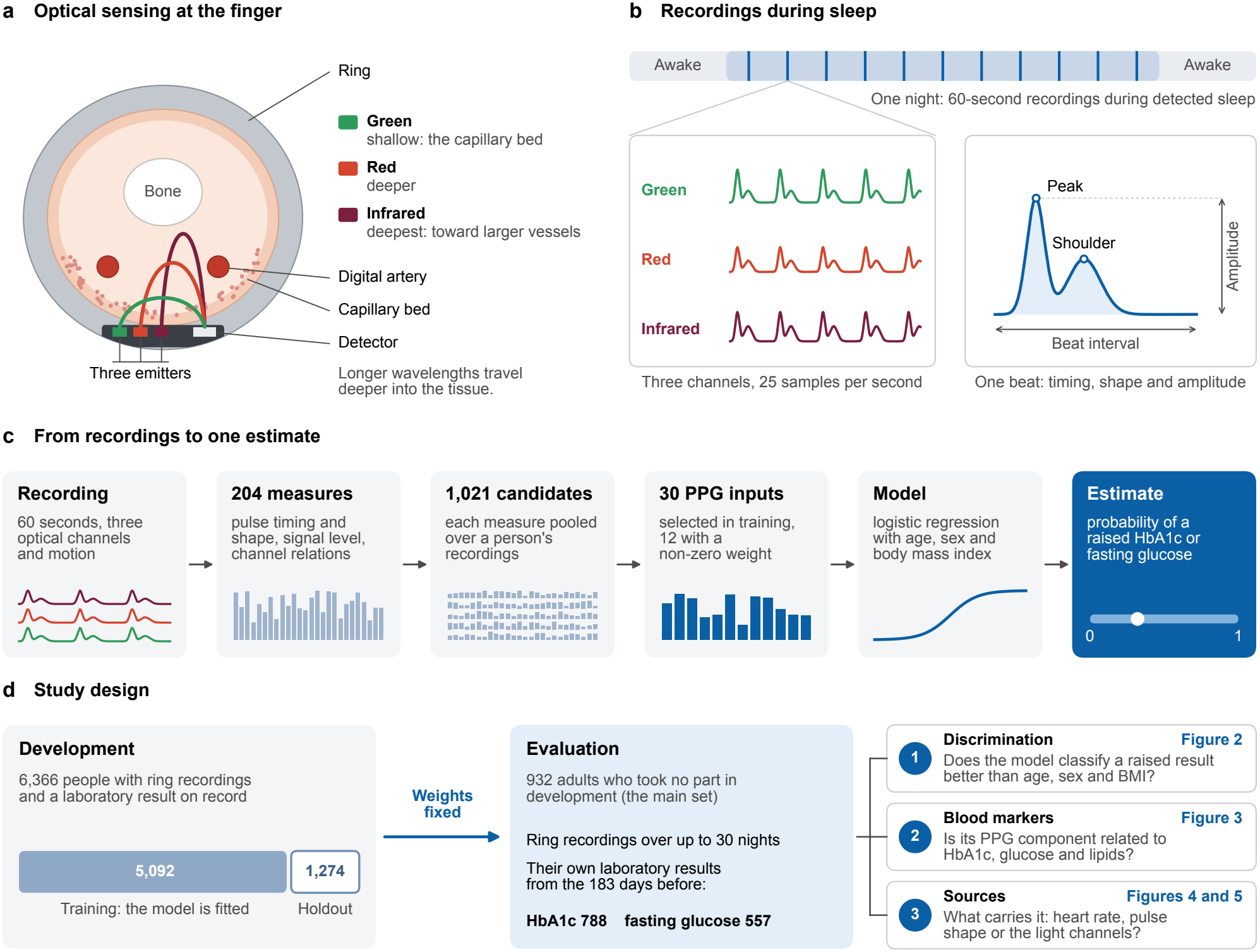
Study overview. **a**, The ring on the finger in section. Three emitters and one detector sit on the palm side, and longer wavelengths travel deeper into the tissue. **b**, One night with 60-second recordings during detected sleep, the three optical channels, and one beat with the kinds of measure taken from it. **c**, Steps from a recording to one estimate. **d**, The two cohorts and the three questions asked of the evaluation. The traces are synthetic and the drawings are not to scale.

Multimedia Appendix 1 holds further notes, figures and tables, cited with the prefix S, and its Note S1 gives the methods in more detail. Multimedia Appendices 2 and 3 hold the screened measures and the aggregate data behind each figure and table. Reporting follows the STROBE statement [19] (Multimedia Appendix 4) and the TRIPOD+AI statement [20] (Multimedia Appendix 5).

### Ethical Considerations

The Medstar Speciality Hospital Ethics Committee, Bengaluru, examined the protocol and its supporting documents and approved the study, with both of its parts, on 28 July 2026. The documents included a request for a waiver of consent for the retrospective part, which supplied the development cohort and the lipid-only group, under the 2017 national ethical guidelines [21]. Development was complete when the protocol was submitted, and the protocol said so. The enrolling part was registered with the Clinical Trials Registry of India on 11 August 2026 (registration CTRI/2026/08/115584).

Participants in the enrolling part gave electronic consent in the app. The protocol provided no payment for taking part. We report aggregate results only, with no count below 10 participants, and publish no participant-level data. Note S2 describes the protocol and deviations from it.

### Participants

Adults aged 18 years or older who used a ring and consented in the app from 21 August 2026 were eligible. The data were cut on 25 November 2026. Of 7,990 participants with current consent and an active enrollment who were not Ultrahuman staff, 6,647 had a model estimate. The main set held participants with an estimate and a reference result (Figure S1). We excluded participants who had been in the development cohort. We also excluded those who reported diabetes or its treatment, because the model targets raised results that people do not know of, and treatment lowers HbA1c and glucose. Users of a glucagon-like peptide-1 (GLP-1) receptor agonist were excluded too. These drugs lower glucose and raise heart rate, by day and at night [22–24]. We report both groups separately, scored with the same fixed model, and added the GLP-1 users back to the main set in a sensitivity analysis. Analyses that rescore individual recordings used the 926 main-set participants with at least seven recordings.

### Ring and Recordings

Participants wore an Ultrahuman Ring, whose optical sensor has green, red and infrared emitters and one detector on the palm side of the finger (Figure 1a). During detected sleep the ring made recordings of 60 seconds at 25 samples per second from the three optical channels and a three-axis accelerometer. The collection window ran from the day of joining for at most 30 days, and an estimate required 14 usable nights, or at least 15 recordings over 7 nights by day 30.

Recordings were made in one of two modes: with all three light channels, or with green light only. The mode in use varied over the enrollment period, in both directions. We grouped participants by whether infrared was on in all, some or none of their recordings.

### Reference Standard

The reference standard was the participant’s own laboratory testing, as uploaded to or ordered through the app (Note S3). We took the most recent HbA1c and the most recent fasting glucose drawn within 183 days before the nominal scoring date. A result was raised if HbA1c was 5.7% or more or fasting glucose was 100 mg/dL or more, the American Diabetes Association’s lower limits for prediabetes [25]. It was in range if every available one of the two tests was below its threshold.

We did not use an HbA1c reported with hemoglobin below 13 g/dL in men or 12 g/dL in women on the same draw, because anemia makes HbA1c unreliable [25]. We did not use a glucose value whose laboratory report did not state that it was fasting, and a sensitivity analysis counted such values.

### Signal Processing and Model Inputs

Each recording was reduced to 204 measures, whose definitions are proprietary (Data Availability). The light level of a channel is the mean raw detector count of a recording, a measure of the light reaching the detector. An independent implementation of this definition agreed with ours (Note S4). Up to 60 of a participant’s recordings, evenly spaced in time, were pooled into 1,021 candidate inputs. Of these, 30 were selected on the training participants only (Note S1).

### Model and Scoring

The model is a logistic regression with an L1 penalty on age, sex, BMI and the 30 PPG inputs, after median imputation and standardization. It kept 15 non-zero weights: age, sex, BMI and 12 PPG inputs (Table S1). An isotonic map, fitted to out-of-fold training predictions, turns the model’s output into a calibrated estimate (Note S1). The PPG component is the weighted sum of the PPG inputs in the model’s linear predictor (Note S1).

The development cohort held 6,366 people with at least seven recordings and a laboratory result, split at random within strata of sex and age into 5,092 training and 1,274 holdout participants (Figure S1). The development label was the most severe laboratory report on record (Note S3). Development recordings were made during sleep, and every one held all three light channels.

During enrollment, one change was made to the scoring: empty infrared channels are treated as missing (Note S4). Every estimate evaluated here used it, and the Results give the difference without it.

The fixed model also scored a lipid-only group of 242 adults with a lipid result and at least seven recordings, in neither the development cohort nor the study (Figure S1, Table S2). The development cohort required a glucose marker result, so the model had not seen them.

### Comparators

The demographics comparator used age, sex and BMI. To locate the source of the model’s gain, further models each added one group of inputs to these three, such as mean heart rate or the mean red and infrared light levels. Each was a logistic regression with an L2 penalty and balanced class weights, fitted on the training participants and fixed before it was applied to the main set (Notes S1 and S5).

### Statistical Analysis

The primary quantity, named in the protocol, was the difference in AUC between the model and the demographics comparator in the main set. Intervals for AUCs and their differences are 95% percentile intervals from 2,000 paired bootstrap resamples of participants. Differences were computed before rounding. The pooled AUC rises when men and women differ in the share with a raised result, so we also report a sex-adjusted AUC [26]. We report intervals without P values.

We assessed calibration by the ratio of observed to expected raised results and a smoothed calibration curve [27], and a closed testing procedure chose the extent of recalibration [28]. We computed net benefit [29] for the model, the demographics comparator, testing everyone, testing no one, and a guideline rule [30].

To ask whether any single measure carried information beyond heart rate, we screened 430 per-recording measures (Note S1). For each, we estimated the rank partial correlation of the participant’s median with HbA1c given age, sex and BMI, and controlled the false discovery rate at 5% [31]. We repeated this with heart rate added to the adjustment. To test what the red and infrared channels contribute, we rescored the recordings of participants with infrared on in all recordings, with those inputs treated as missing.

Exploratory analyses related blood markers to the model’s PPG component and to mean overnight heart rate, by rank partial correlation given age, sex and BMI, in both cohorts. Their 95% intervals come from Fisher’s z transformation. The main text reports HbA1c, fasting glucose and the standard lipid panel, and Table S3 gives every marker examined. Further exploratory analyses held the mean green, red and infrared light levels fixed, then heart rate, and covered the lipid-only group (Note S1).

Repeatability was the intraclass correlation between the PPG component rebuilt from a participant’s odd nights and from their even nights. It used all scored adults outside development with at least 14 nights, a laboratory result and no reported diabetes, a wider group than the main set. We tested no difference between subgroups and made no adjustment for their number. We report a result only for a group of at least 100 participants with at least 20 in each outcome class.

### Missing Data, Precision and Software

In the model, missing BMI was replaced by the training median, as for any missing input, and in the marker analyses by the median of the participants analyzed. The sample size was fixed by enrollment at the data cut, and we made no power calculation.

Analyses used Python 3.12 (Note S1). Claude (Anthropic) was used to write analysis code and to draft text. The authors reviewed all code, results and text and take responsibility for them.

## Results

### Participants

We evaluated the model in 932 of 7,990 eligible enrolled adults, the main set (Figure S1, Table 1). A raised result was found in 218 (23.4%): in 31.2% of men and 12.2% of women. Participants with a usable result were more often men, and more often reported a previous diagnosis of prediabetes, than scored adults without one (Table S4, Note S6).

### Discrimination of a Raised Glucose Marker

In the development holdout, the model reached an AUC of 0.735 and the demographics comparator reached 0.716. The difference was +0.018 (+0.005 to +0.031; Figure 2). In the main set, the model reached 0.740 (0.706 to 0.773) and the demographics comparator 0.729 (0.694 to 0.761). The difference, the primary quantity, was +0.011 (−0.006 to +0.027).

**Figure 2.**
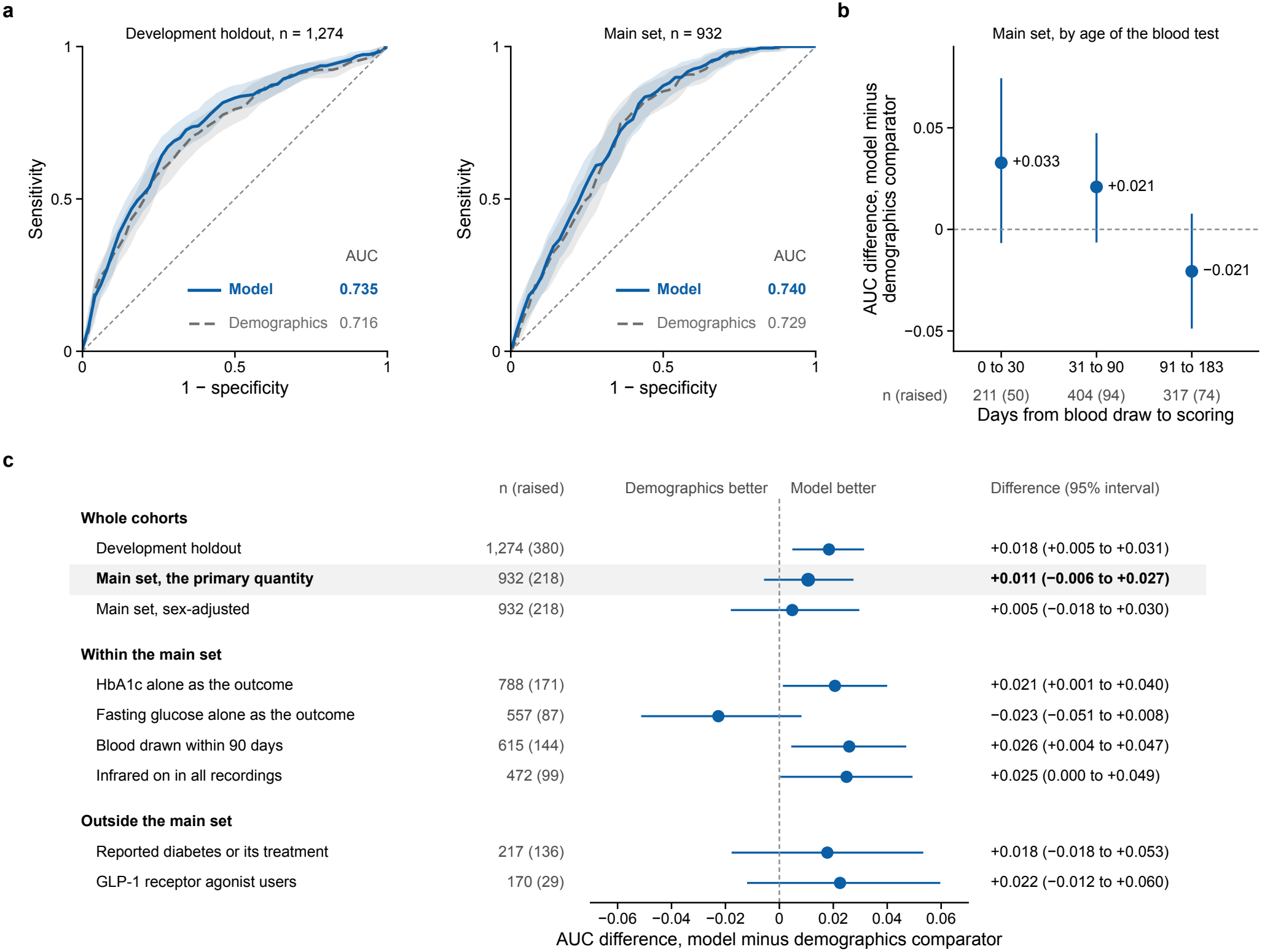
Discrimination of a raised glucose marker. **a**, Receiver operating characteristic curves of the model and the demographics comparator in the development holdout and in the main set, with 95% bootstrap bands and each area under the curve (AUC). A raised result was an HbA1c of 5.7% or more or a fasting glucose of 100 mg/dL or more. **b**, Difference in AUC, model minus demographics comparator, in the main set by the time from the blood draw to scoring, with the number of participants (raised results). **c**, The same difference in the two cohorts, in subsets of the main set and in two groups outside it, with 95% bootstrap intervals. The groups outside the main set are adults who reported diabetes or its treatment, and users of a glucagon-like peptide-1 (GLP-1) receptor agonist without reported diabetes. The shaded row is the primary quantity. The rows for HbA1c and fasting glucose take that test alone as the outcome, and the other rows use a raised result on either test.

With HbA1c alone as the outcome, the model exceeded the demographics comparator by +0.021 (+0.001 to +0.040) in 788 participants. With fasting glucose alone, the difference was −0.023 (−0.051 to +0.008) in 557 (Table S5). It was +0.026 (+0.004 to +0.047) for blood drawn within 90 days of scoring (Figure 2b,c), and +0.025 (0.000 to +0.049) with infrared on in all recordings (Figure 2c, Tables S6 and S7). Each interval overlapped the primary interval, and we did not test the differences.

Adjusted for sex, the difference between the model and the demographics comparator was +0.005 (−0.018 to +0.030). Sensitivity analyses gave similar or smaller differences. They used wider sets, weights that make participants resemble all scored adults, a flexible comparator, and models refitted to the main set (Note S6, Figure S2, Tables S7 and S8).

**Table 1.** Participants.

|  | Development<sup>b</sup> |  |  |  |
| Characteristic<sup>a</sup> | Training | Holdout | Main set | No usable result<sup>c</sup> |
|---|---|---|---|---|
| Participants | 5,092 | 1,274 | 932 | 3,840 |
| Age, years | 35.2 (29.2 to 43.3) | 35.2 (29.0 to 43.2) | 37.0 (30.0 to 44.0) | 35.0 (28.0 to 46.0) |
| Men | 2,482 (48.7%) | 621 (48.7%) | 548 (58.8%) | 1,755 (45.7%) |
| BMI<sup>d</sup>, kg/m<sup>2</sup> | 25.9 (23.1 to 29.5) | 25.9 (23.0 to 29.5) | 25.4 (23.0 to 28.4) | 25.1 (22.6 to 28.4) |
| Raised result | 1,591 (31.2%) | 380 (29.8%) | 218 (23.4%) |  |
| HbA1c<sup>e</sup> available | 3,793 (74.5%) | 940 (73.8%) | 788 (84.5%) |  |
| HbA1c, % | 5.3 (5.1 to 5.7) | 5.3 (5.1 to 5.7) | 5.4 (5.1 to 5.6) |  |
| Fasting glucose available | 4,688 (92.1%) | 1,184 (92.9%) | 557 (59.8%) |  |
| Fasting glucose, mg/dL | 89 (81 to 97) | 89 (82 to 97) | 89 (84 to 96) |  |
| Days from blood draw to scoring |  |  | 64 (33 to 113) |  |
| Blood drawn before joining |  |  | 675 (72.4%) |  |
| Reported prediabetes |  |  | 156 (16.7%) | 314 (8.2%) |
| Family history of diabetes |  |  | 489 (52.5%) | 1,751 (45.6%) |
| Usable nights |  |  | 28 (25 to 29) | 28 (24 to 29) |
| Recordings pooled | 60 (60 to 60) | 60 (60 to 60) | 60 (60 to 60) | 60 (60 to 60) |
| Infrared on in all recordings | 5,092 (100.0%) | 1,274 (100.0%) | 472 (50.6%) | 1,952 (50.8%) |
| Infrared off in some |  |  | 237 (25.4%) | 990 (25.8%) |
| Infrared off in all |  |  | 223 (23.9%) | 898 (23.4%) |
| Estimated probability of a raised result |  |  | 0.31 (0.21 to 0.42) | 0.26 (0.14 to 0.42) |

<sup>a</sup>Values are counts (%) or medians (interquartile range).
<sup>b</sup>Development columns describe the cohort the model was fitted and first tested on, where a glucose value counted whether or not it was labelled fasting.
<sup>c</sup>Scored adults with the same exclusions and no usable laboratory result.
<sup>d</sup>BMI: body mass index.
<sup>e</sup>HbA1c: hemoglobin A1c.

### Adults With Reported Diabetes or Using a GLP-1 Receptor Agonist

The main set excluded two groups, which we scored separately with the same fixed model (Methods). Of the adults who reported diabetes or its treatment, 217 were outside the development cohort, and 136 of them had a raised result. The model reached an AUC of 0.689 and the demographics comparator 0.671, a difference of +0.018 (−0.018 to +0.053; Figure 2c). Of the 170 users of a GLP-1 receptor agonist without reported diabetes, 29 had a raised result. Their AUCs were 0.703 and 0.681, a difference of +0.022 (−0.012 to +0.060; Table S7). Both intervals overlapped the primary interval and were wider.

### Association of the PPG Component With Glycemic and Lipid Markers

We related the PPG component to HbA1c, fasting glucose, and the standard lipid panel of triglycerides and HDL, low-density lipoprotein (LDL) and total cholesterol (Figure 3a, Table S3). Given age, sex and BMI, its partial rank correlation in the main set was +0.14 (+0.07 to +0.20) with HbA1c, +0.14 (+0.07 to +0.20) with triglycerides and −0.23 (−0.30 to −0.16) with HDL cholesterol. It was −0.01 (−0.09 to +0.06) with LDL cholesterol, −0.03 (−0.11 to +0.04) with total cholesterol and +0.01 (−0.07 to +0.09) with fasting glucose.

**Figure 3.**
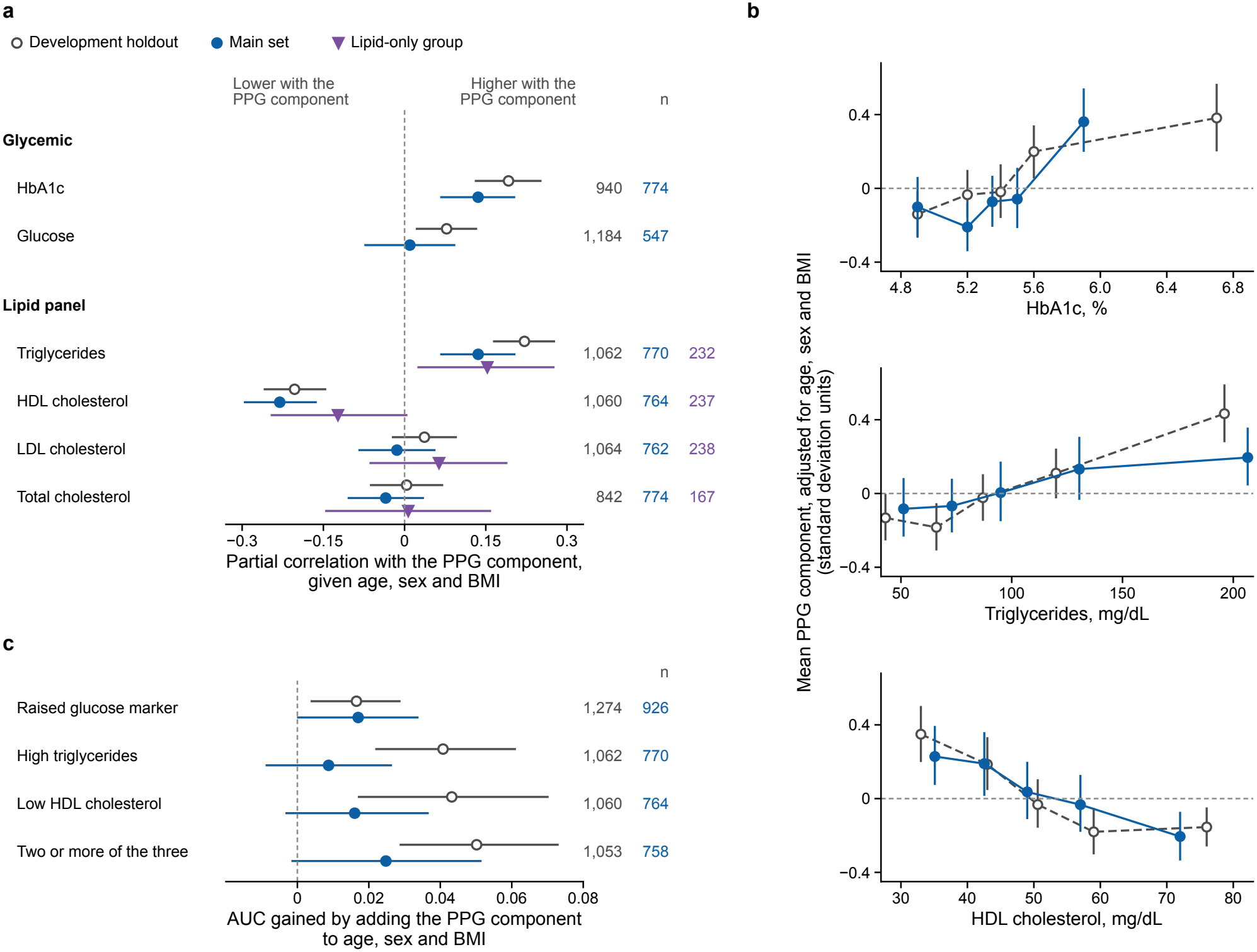
The model’s PPG component and blood markers. **a**, Rank partial correlation of the PPG component with the glycemic tests and the standard lipid panel, given age, sex and BMI, in the development holdout and in the main set. The lipid-only group holds adults with a lipid result who were in neither. Bars are 95% intervals, and n is the number of people with each marker. Glucose is fasting glucose in the main set and any glucose value in the development holdout. **b**, Mean PPG component by level of HbA1c, triglycerides and HDL cholesterol. The component is adjusted for age, sex and BMI and scaled to a standard deviation of one within each cohort. Points sit at the median of each band or fifth, and bars are 95% bootstrap intervals. **c**, AUC gained by adding the PPG component to age, sex and BMI, with 95% bootstrap intervals. The outcomes are a raised glucose marker, triglycerides of 150 mg/dL or more, HDL cholesterol below 40 mg/dL in men or 50 mg/dL in women, and two or more of the three. In the main set, markers are the most recent value in the 183 days before scoring. All analyses are exploratory.

The development holdout showed the same pattern, with correlations of +0.19 (+0.13 to +0.25) with HbA1c, +0.22 (+0.16 to +0.28) with triglycerides and −0.20 (−0.26 to −0.14) with HDL cholesterol. LDL and total cholesterol again showed no association (Table S9).

In the lipid-only group, the correlations were +0.15 (+0.02 to +0.28) with triglycerides and −0.12 (−0.25 to +0.01) with HDL cholesterol, and the intervals for LDL and total cholesterol included zero (Figure 3a, Table S2).

Among the other markers examined in the main set, hemoglobin and gamma-glutamyl transferase were also associated with the component. Fasting insulin and the homeostatic model assessment of insulin resistance, available for 218 and 153 participants, were not (Table S3).

The mean component rose across levels of triglycerides and fell across levels of HDL cholesterol. For HbA1c in the main set, it was raised in the band of 5.7% or more and flat below it (Figure 3b, Table S10). A combined outcome counted two or more of a raised glucose marker, high triglycerides and low HDL cholesterol. For it, the component added +0.050 (+0.029 to +0.073) in AUC to age, sex and BMI in the development holdout and +0.025 (−0.002 to +0.052) in the main set (Figure 3c, Table S11). Heart rate alone added +0.009 (−0.001 to +0.019) and +0.031 (−0.001 to +0.059).

### Sources of the Signal

Mean overnight heart rate was one source. Given age, sex and BMI, heart rate alone gave correlations close to the component’s in the main set: +0.13 with HbA1c, +0.19 with triglycerides and −0.21 with HDL cholesterol (Table S3). In the 926 main-set participants with recordings, adding heart rate to age, sex and BMI raised the AUC by +0.015 (+0.006 to +0.024). The model differed from demographics plus heart rate by 0.000 (−0.015 to +0.015; Figure 4a, Table S12). With heart rate also held fixed, the component kept +0.08 (+0.01 to +0.15) with HbA1c, −0.15 (−0.21 to −0.08) with HDL cholesterol and +0.05 (−0.02 to +0.12) with triglycerides. In the development holdout, holding heart rate fixed changed the component’s correlations little (Table S9).

**Figure 4.**
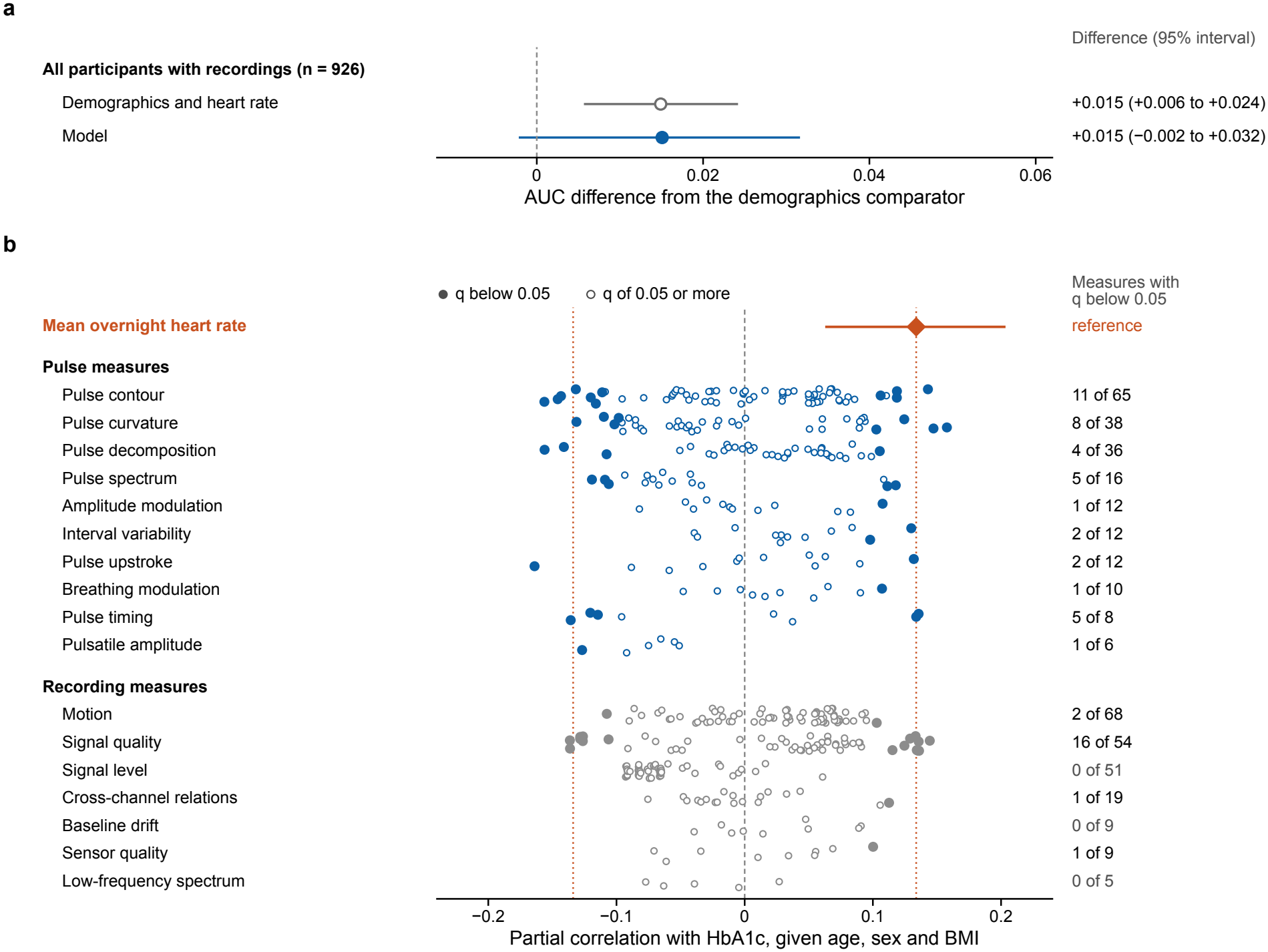
Heart rate and single measures of the recording. **a**, AUC difference from the demographics comparator in main-set participants with recordings, for mean overnight heart rate added to the comparator and for the model, with 95% bootstrap intervals. **b**, Rank partial correlation of each per-recording measure with HbA1c, given age, sex and BMI, in up to 783 main-set participants. Each point is one measure, in the row of its family (Table S13). Filled points passed a false discovery rate of 5%, and the right column counts them. Dotted lines mark the correlation of mean overnight heart rate with either sign, and its bar is a 95% interval.

Many measures of the pulse were related to HbA1c, and in the main set none beyond heart rate. Of 430 per-recording measures, 60 were associated with HbA1c given age, sex and BMI (Figure 4b, Tables S13 and S14). With heart rate also held fixed none passed the same threshold, and none was associated with fasting glucose. In the larger development cohort, 56 of the 60 kept their sign, and 32 also passed the threshold with heart rate held fixed (Note S6). The red and infrared channels were a second source. Where infrared was on in all recordings (470 participants with recordings), the model exceeded demographics plus heart rate by +0.022 (+0.001 to +0.044). Removing the infrared inputs from the same recordings changed the model’s AUC by −0.023 (−0.044 to −0.003; Figure 5a). The mean infrared light level alone was related to the same markers in both cohorts, and the red level more weakly (Figure 5b, Table S15).

**Figure 5.**
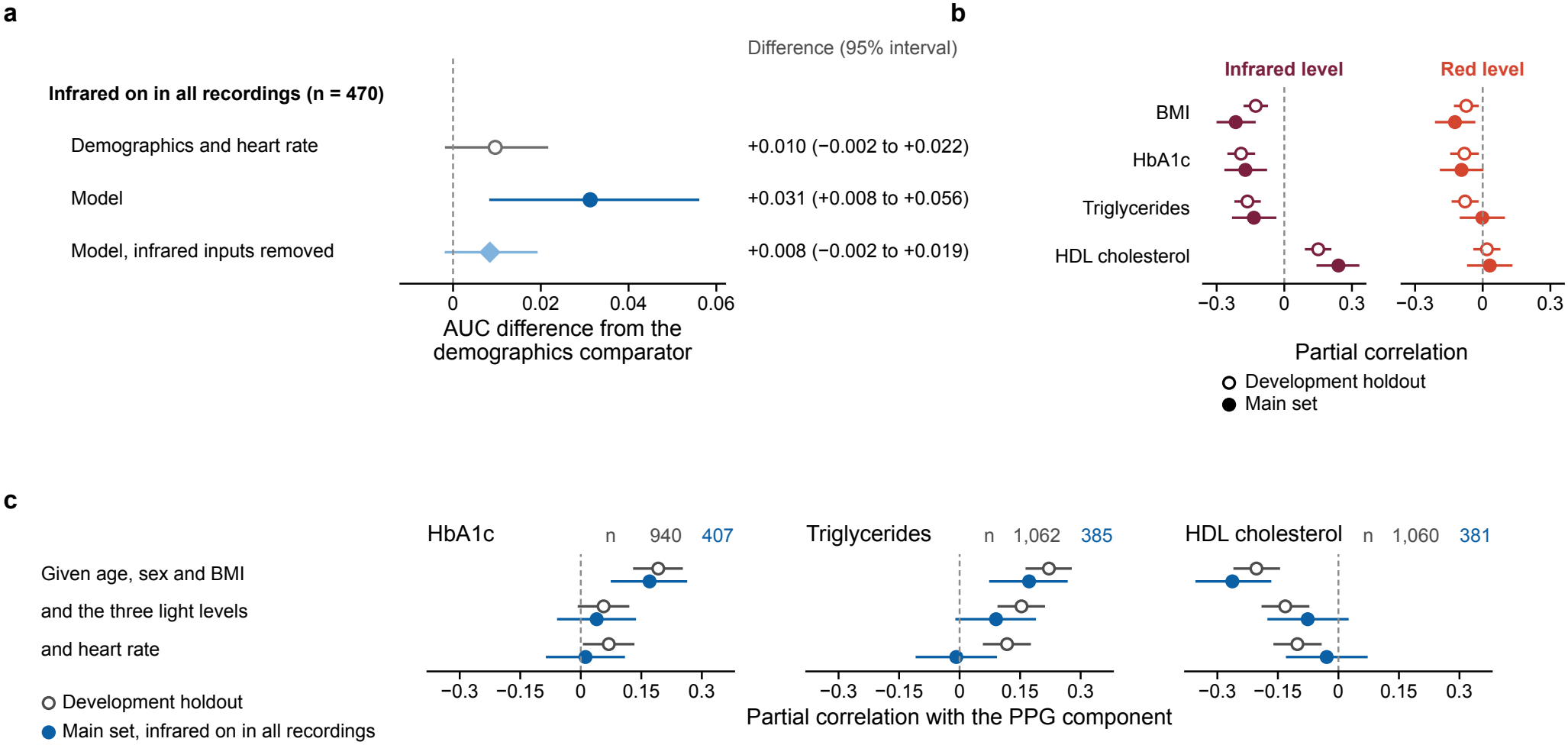
The red and infrared channels. **a**, AUC difference from the demographics comparator in main-set participants with infrared on in all recordings, for mean overnight heart rate added to the comparator, for the model, and for the model with its infrared inputs removed. Each was rescored from the recordings of 470 participants, so the model’s value differs slightly from the stored estimate in Figure 2c. **b**, Rank partial correlation of the mean infrared and red light levels with BMI, given age and sex, and with three blood markers, given age, sex and BMI. **c**, Rank partial correlation of the PPG component with three blood markers, given age, sex and BMI, then also the three mean light levels, then also mean heart rate. **b** and **c** are exploratory, and their main-set values come from participants with infrared on in all recordings. Bars are 95% intervals.

With the green, red and infrared light levels also held fixed, the component’s correlation with HbA1c fell to +0.06 (−0.01 to +0.12) in the development holdout. In main-set participants with infrared on in all recordings, it fell from +0.17 to +0.04 (−0.06 to +0.14; Figure 5c, Table S16). The development holdout kept +0.15 (+0.09 to +0.21) with triglycerides and −0.13 (−0.19 to −0.07) with HDL cholesterol. In the main set, all three correlations were near zero once heart rate was also held fixed.

### Calibration and Net Benefit

Both the model and the demographics comparator overestimated the share of participants with a raised result. The ratio of observed to expected results was 0.72 and 0.71 (Figure S3). Both had been calibrated on the development label, which counted more people as raised (Note S3). An intercept update, which leaves the ranking of participants unchanged, brought the model’s ratio to 1.00.

Across threshold probabilities of 5% to 20%, the model’s net benefit exceeded the comparator’s only at 15%, by +0.007 (+0.002 to +0.011). With both models recalibrated, no difference remained (Table S17).

### Subgroups, Repeatability and Recording Mode

Estimates in subgroups had wide intervals (Figure S4, Table S18). The intraclass correlation between the component from odd nights and from even nights, which is 1 when the halves agree exactly, was 0.69 in 1,258 scored adults with at least 14 nights. It was 0.85 in the 618 of them with infrared on in all recordings.

Without the rule that treats an empty light channel as missing, the model differed from the demographics comparator by −0.024 (−0.054 to +0.006) in the 926 participants with recordings (Note S4, Figure S5).

## Discussion

### Principal Findings

A model of overnight ring PPG, trained on a glucose label, was associated with HbA1c, triglycerides and HDL cholesterol beyond age, sex and BMI. These associations appeared in the development holdout and again in 932 adults outside development. Neither cohort showed an association with LDL or total cholesterol. The lipid pattern repeated in 242 adults outside both. For classifying a raised glucose marker, the model exceeded age, sex and BMI by +0.011 in AUC (95% interval −0.006 to +0.027). To our knowledge, this is the first report relating the pulse waveform that a smart ring records during sleep to laboratory HbA1c, triglycerides and HDL cholesterol (Note S7).

The two lipids that followed the PPG component are those in the definition of the metabolic syndrome, which includes neither LDL nor total cholesterol [32]. Both also follow insulin resistance, in which the liver receives more fatty acids and secretes more large very-low-density lipoproteins, raising triglycerides and lowering HDL cholesterol [33, 34]. In a clamp study, insulin-resistant adults had higher triglycerides but not higher LDL cholesterol [35]. Fasting insulin and the homeostatic model assessment of insulin resistance, measured in only 218 and 153 participants, were not associated with the component. A fasting insulin is a single measurement, and insulin assays are not standardized [36].

Mean overnight heart rate alone gave a similar marker pattern in the main set, and a link through the autonomic nervous system is plausible. Sympathetic nerve activity is raised in the metabolic syndrome [37], and heart rate during sleep rose with insulin resistance [38]. A higher heart rate predicted a fall in HDL cholesterol [39] and accompanied the metabolic syndrome [40]. The component therefore appears to mark a cardiometabolic state, of which a raised HbA1c is one sign.

The red and infrared channels added to heart rate. These wavelengths reach deeper into the finger than green light [15, 16], so their light levels also sample deeper vessels. The steady infrared level fell as BMI rose, and simulations of wrist PPG show a smaller pulsatile share of the signal in obesity [41, 42]. Skin microvascular function falls with insulin resistance and in obesity [43, 44], which may change the light level. In 3,997 adults, overnight finger oximetry, which uses red and infrared light, found pulse wave differences in diabetes [45].

With the light levels held fixed, the component’s correlation with HbA1c fell by more than half in both cohorts (Figure 5c). Overnight heart rate and the steady light level therefore carry most of the HbA1c signal, and both are simple for others to measure and check. Light levels also depend on skin pigmentation, finger size and ring fit, and this study cannot separate them. Heart rate carried less of the signal in the development holdout. There it added +0.004 (−0.002 to +0.010) to age, sex and BMI, and the component’s correlations changed little with heart rate held fixed. All development recordings held red and infrared light, which fits a larger role for these channels where they are present.

The estimate is neither a diagnosis nor a measure of glucose.

### Comparison With Prior Work

The small gain reported for wrist-worn devices does not appear to be specific to their models. For HbA1c of 5.7% or more, neither engineered features nor a foundation model added more than 0.011 to demographics [14]. Our model reads the pulse waveform at another body site, in another population. It added +0.011 for a raised result on either test, and +0.021 (+0.001 to +0.040) with HbA1c alone as the outcome. This agreement suggests a limit of the signal at this threshold, and not of one device or model. Unlike the wrist study, we give a 95% confidence interval for the gain (Note S7). The gain was the primary quantity in our protocol, and the model’s weights were fixed before the evaluation.

Larger gains have been reported at the diabetes threshold. For HbA1c of 6.5% or more, a PPG foundation model alone reached 0.829, against 0.737 for age, sex, BMI and behavior variables [46]. We could not test it in the main set, which excluded reported diabetes. In adults who reported diabetes or its treatment, the gain for a raised result was +0.018, with a wide interval. Treatment lowers HbA1c, and 81 of these 217 adults had no raised result. The component’s rise in the highest HbA1c band is consistent with a stronger signal there (Figure 3b).

### Limitations

The laboratory values were the participants’ own tests, from laboratories and assays that were not harmonized. Participants chose to be tested, and those tested differed from those not tested. Weighting the main set to resemble all scored adults left the gain at +0.010 (−0.005 to +0.025; Note S6). Only 47 of 384 women had a raised result, so the estimates by sex are imprecise. The study covers one manufacturer’s rings. Skin tone and country of residence were recorded for too few participants to analyze. Recording mode was not randomized. The lipid-only group was small, with 167 to 238 people per marker, and its interval for HDL cholesterol included zero.

Several features of the study may lower the gain we measured. HbA1c reflects mean glucose over the preceding 8 to 12 weeks [47], and the gain was absent for blood drawn more than 90 days before scoring (Figure 2b). Fasting glucose varies more between visits than HbA1c [48], and about half the participants had recordings without red and infrared light. Medication can change both the laboratory result and the pulse, and its use was self-reported.

### Conclusions

Overnight PPG from a ring was associated with HbA1c, triglycerides and HDL cholesterol beyond age, sex and BMI, partly through heart rate. As a classifier of a single raised glucose marker it added +0.011 in AUC (95% interval −0.006 to +0.027). Whether fresher blood tests, all three wavelengths or outcomes that combine several markers can enlarge that gain is open. Reports of such models should give the gain over age, sex and BMI with its interval, and the gain over heart rate.

## Supporting information

Multimedia Appendix 1: Notes S1 to S8, Figures S1 to S7 and Tables S1 to S34

Multimedia Appendix 2: Screen of the per-recording measures

Multimedia Appendix 3: Aggregate source data for every figure and table

Multimedia Appendix 4: STROBE checklist

Multimedia Appendix 5: TRIPOD+AI checklist

## Acknowledgments

We thank the participants. Claude (Anthropic), a generative artificial intelligence tool, was used to write analysis code and to draft text. The authors reviewed all code, results and text and take responsibility for them.

## Data Availability

Participant-level data cannot be shared under the consent given. Aggregate source data for every figure and table are provided in Multimedia Appendix 3, and the full table of screened measures in Multimedia Appendix 2. Requests for further aggregate analyses can be sent to the corresponding author. Code for the statistical analysis and the figures is available from the corresponding author on reasonable request, and Note S5 gives the demographics comparator in full. The weights of the evaluated model and the definitions of its per-recording measures are not public, because a patent application is pending.

## Authors’ Contributions

N.D.: conceptualization, methodology, formal analysis, investigation, writing (original draft), writing (review and editing). A.A.: conceptualization, methodology, software, formal analysis, investigation. K.G.: investigation, data curation and project administration, including building the opt-in study in the Ultrahuman app through which the data were collected. A.G.: writing (review and editing). M.M.: clinical input and writing (review and editing). M.K.: conceptualization, methodology (early models) and resources. V.N.: conceptualization, supervision and writing (review and editing). All authors approved the final manuscript.

## Abbreviations

AUC: area under the receiver operating characteristic curve
BMI: body mass index
HbA1c: hemoglobin A1c
HDL: high-density lipoprotein
LDL: low-density lipoprotein
PPG: photoplethysmography
STROBE: Strengthening the Reporting of Observational Studies in Epidemiology
TRIPOD+AI: Transparent Reporting of a Multivariable Prediction Model for Individual Prognosis or Diagnosis plus Artificial Intelligence

## Multimedia Appendix 1

Notes S1 to S8, Figures S1 to S7 and Tables S1 to S34.

## Multimedia Appendix 2

Screen of the per-recording measures: one row for each measure.

## Multimedia Appendix 3

Aggregate source data for every figure and table.

## Multimedia Appendix 4

STROBE checklist.

## Multimedia Appendix 5

TRIPOD+AI checklist.

