## Supplementary material for "Incremental Value of Overnight Smart Ring Photoplethysmography Over Demographics for Cardiometabolic Blood Markers: Development and Evaluation Study": Multimedia Appendix 1: Notes S1 to S8, Figures S1 to S7 and Tables S1 to S34

#### Contents



| | |
|---|---|
| **Note S1. Methods in detail** | **1** |
| **Note S2. Protocol and deviations** | **3** |
| **Note S3. The two label rules** | **3** |
| **Note S4. The light channels recorded** | **4** |
| **Note S5. Comparators** | **5** |
| **Note S6. Sensitivity analyses and additional results** | **5** |
| **Note S7. Literature search** | **6** |
| **Note S8. Development of the model** | **7** |
| **Figures S1 to S7** | **8** |
| **Tables S1 to S34** | **14** |



#### Note S1. Methods in detail

This note gives the details that the Methods of the main text state in brief, and three results that the main text gives without their numbers.

**Inputs.** The 204 measures of a recording describe the signal level and its spread in each channel, relations between channels, the timing and shape of the pulse, spectral power, heart rate and motion. Up to 60 of a participant's recordings, evenly spaced in time, were pooled by the mean, standard deviation, median, minimum and maximum of each measure. With a count of recordings this gave 1,021 candidate inputs. Inputs were selected on the training participants only. We dropped inputs missing in more than 40% of participants and kept those with a univariate AUC above 0.53. We then removed one of each pair with a correlation above 0.90 and kept the 30 inputs ranked highest by a tree ensemble.

**The PPG component.** For participant $i$, the model's output before calibration is the linear predictor

$$\eta_i = \beta_0 + \sum_{d \in \{\text{age},\, \text{sex},\, \text{BMI}\}} \beta_d \, z_{id} + \underbrace{\sum_{j=1}^{J} \beta_j \, z_{ij}}_{c_i} . \tag{1}$$

Here $z$ are the inputs after imputation and standardization with the training values, $\beta$ are the fixed weights, and $J$ is the number of selected PPG inputs. The second sum, $c_i$, is the PPG component, the only part of the output that the recordings can change.

**Comparators.** A flexible demographics comparator used restricted cubic splines of age and BMI, sex, and their interactions with sex. Every comparator and further model was a logistic regression with an L2 penalty and balanced class weights, after median imputation and standardization. Figure S5 shows the models that each add one group of inputs to age, sex and BMI.

**Discrimination.** We computed AUCs on the estimate before calibration, because the isotonic map creates ties. Bootstrap resampling was stratified by outcome for AUCs and net benefit, and unstratified otherwise. The sex-adjusted AUC is the average of the within-sex AUCs, weighted by the number of raised results.

**Calibration and net benefit.** We assessed calibration by the ratio of observed to expected raised results, the calibration intercept and slope, and a calibration curve smoothed with a restricted cubic spline. Recalibration of the intercept, and of the intercept and slope, was cross-fitted in 10 folds. An intercept update moves every estimate by the same amount on the log-odds scale, so that the mean estimate matches the observed share. Net benefit counts the raised results that a model’s flags find, less the unneeded tests, weighted by how many unneeded tests one would accept to find one raised result. A threshold probability sets that weight, and we varied it from 5% to 20%. The guideline rule tests adults aged 35 to 70 years with a BMI of 25 or more.

**Screen of measures.** We took each participant’s median of every per-recording measure over usable recordings in the first 30 days. The screen used the 449 measures that describe the pulse or the recording, of which 430 had a value in at least 100 participants. The Benjamini–Hochberg procedure controlled the false discovery rate across measures. Fasting glucose was analyzed in the same way as HbA1c. To test what the red and infrared channels contribute, we removed the infrared inputs, or the infrared and red inputs, of participants with infrared on in all recordings. We then rescored the same recordings, with the removed inputs treated as missing.

**Markers, subgroups and weights.** In the main set, each blood marker was its most recent value in the 183 days before scoring. The marker analyses read the full laboratory results table, and the other analyses read the value used for the label. The two sources differ for a few participants, so 774 participants have an HbA1c in the marker analyses and up to 788 elsewhere. For the combined outcome, triglycerides were high at 150 mg/dL or more, and HDL cholesterol was low below 40 mg/dL in men and 50 mg/dL in women. Subgroups were defined by sex, age, BMI, recording group, test type, days from the draw, reported prediabetes and family history of diabetes. A sensitivity analysis weighted the main set to resemble all scored adults, by stabilized inverse probabilities of having a usable result (Note S6).

**Exploratory analyses.** Several analyses go beyond those named in the protocol and are exploratory. They are the refit in the study, two further comparators, the selection weights refitted in every resample, development participants added back, and a wider window for the reference result. So are the screen in participants with infrared on in all recordings, the screen in the development cohort, and the order of recording modes within a participant. Every analysis of blood markers and light levels, and the lipid-only group, is exploratory too.

The refit used nested cross-validation with 5 outer folds, 10 repeats and 5 inner folds. The inputs were each participant’s medians of the per-recording measures present in at least 80% of participants. The learners were a logistic regression with an L2 penalty chosen in the inner loop and gradient-boosted trees. The comparators on age, sex and BMI, with and without mean heart rate, were refitted in the same folds. Intervals resample participants over the out-of-fold predictions, so they omit the variation from refitting. For the marker levels, the PPG component was adjusted for age, sex and BMI, scaled to a standard deviation of one, and averaged within bands of HbA1c and fifths of triglycerides and HDL cholesterol. The lipid outcomes were raised triglycerides, low HDL cholesterol, a raised glucose marker, and two or more of the three. Their models were fitted by cross-validation with 5 folds and 10 repeats. Light levels were each participant’s mean red and infrared level, related to BMI and the blood markers by rank partial correlation. A further version of the model held every PPG input at its training median, which isolates the model’s own use of age, sex and BMI. Three more comparators added to age, sex and BMI the inputs that are not signal-level statistics, the green-channel inputs, or used the PPG inputs alone.

For the analyses that held light levels fixed and for the lipid-only group, a missing BMI, light level or heart rate took the median of the participants analyzed. The lipid-only group held 242 of the 5,599 people with a lipid result and at least seven recordings. The other 5,357 were in the development cohort or the study. The fixed model scored the group with its training medians, scaling and weights unchanged (Table S2).

**Software.** Analyses used Python 3.12 with scikit-learn 1.8, statsmodels 0.14 and SciPy 1.17.

**Results given in brief in the main text.** In the main set, participants with an HbA1c of 5.7% or more had a mean adjusted PPG component of +0.36 standard deviations (+0.20 to +0.54). It was +0.20 (+0.04 to +0.36) in the highest fifth of triglycerides, and +0.23 (+0.07 to +0.39) in the lowest fifth of HDL cholesterol (Table S10). Using 21 nights in place of 7 did not change discrimination (Figure S6). The main set held 17 results in the diabetes range, too few to analyze the threshold of HbA1c 6.5% or more.

#### Note S2. Protocol and deviations

The approved protocol has two aims. The first is an opt-in observational cohort of ring users who contribute overnight recordings, questionnaire answers and reference values. The second is a retrospective analysis of recordings and laboratory results that Ultrahuman already held, to develop the model evaluated here. For the model, the protocol names the increment of photoplethysmography over age, sex and body mass index as the primary reported quantity.

Deviations from the protocol and their consequences.

| Protocol | What was done, and its consequence |
| --- | --- |
| Development cohort: recordings within 90 days of a laboratory draw | Up to 60 recordings spread over each person's history were used. The nearest recording was within 90 days of the draw in 75.4% of people. The development label and recordings are therefore further apart in time than the protocol describes. |
| Reference standard as in development | The evaluation uses the most recent result of each test within 183 days and does not use a glucose value that is not labelled fasting. Development used the most severe report on record and counted every glucose value. Note S3 compares the two. |
| Scoring as fixed in development | One change to the scoring, treating an empty infrared channel as missing, was made during enrollment (Note S4). Results are reported with and without it. |
| Results by geography where data support it | Country is known for about one participant in five. No analysis by region was done. |
| Analyses named in the protocol | Analyses beyond those named in the protocol are reported as exploratory. They include the lipid-only group, whose recordings and laboratory results Ultrahuman already held. |

#### Note S3. The two label rules

The label used in development and the reference standard used in the evaluation differ in which result is taken, which glucose values count, and whether known diabetes is excluded.

Label in development and reference standard in the evaluation.

| | Development | Evaluation |
| --- | --- | --- |
| Which result | The most severe laboratory report on record since January 2022 | The most recent HbA1c and the most recent fasting glucose within 183 days before the nominal scoring date |
| Glucose | Any glucose value, whether or not the report labelled it fasting | Only a glucose labelled fasting |

Label in development and reference standard in the evaluation.

| | Development | Evaluation |
|---|---|---|
| HbA1c with low hemoglobin | Not used when hemoglobin on the same report was below 13 g/dL in men or 12 g/dL in women | The same rule |
| Known diabetes or treatment | Not excluded | Reported diabetes, treatment for diabetes and use of a glucagon-like peptide-1 (GLP-1) receptor agonist excluded |
| Share raised | 31.0% | 23.4% |

In the evaluation, most values came from the laboratory results saved with each participant's model estimate. Where none had been saved, they came from Ultrahuman's database of uploaded laboratory results, by the same rule. Where both sources held a result, they gave the same label in more than 99% of 918 participants.

A third, broader rule takes the single most recent laboratory report within 180 days and counts any glucose value on it, whether or not the report stated fasting. Under that rule 1,328 scored adults had a usable result (305 raised). The main set is the subset with an HbA1c or a glucose labelled fasting who reported no GLP-1 use. Table S19 gives the results in participants with a hemoglobin value, and Table S7 gives the results in the wider sets.

#### Note S4. The light channels recorded

Over the enrollment period the ring recorded in one of two modes, with all three light channels or with green light only, and the mode in use changed in both directions. Because the model's weights were already fixed, this allowed a test of what the red and infrared inputs contribute. The share of recordings without an infrared signal was 13% in the week of 7 September, peaked at 83% in the week of 2 November, and was 69% in the week of 16 November (Figure S5a). In the main set, infrared was on in all recordings for 472 participants, off in some for 237, and off in all for 223 (Table S20).

The model's scoring treats an empty infrared channel as missing. Infrared measures are averaged over the recordings that had infrared, and a participant with fewer than seven such recordings has them set to missing, which the model fills with training medians. Measures that read the red channel are pooled over all recordings. Without this change, the model has no rule for a channel that was not recorded. It was adopted because, with empty channels read as zeros, the same participants received higher estimates from recordings without infrared (below).

With empty channels read as zeros, the model did not exceed the demographics comparator. In the 926 participants with recordings it reached 0.707, a difference of −0.024 (−0.054 to +0.006) from the demographics comparator in the same participants (Table S21). Read as zeros, they gave a mean estimate of 0.32 with infrared on in all recordings, 0.43 with it off in some, and 0.62 with it off in all (Figure S5b). The share with a raised result in these groups was 21.0%, 26.6% and 25.1%. Treated as missing, they gave mean estimates of 0.32, 0.34 and 0.32.

To test what the infrared and red inputs contribute, we removed the infrared inputs of the 470 participants with infrared on in all recordings and per-recording measures, and scored the same recordings again. The model's AUC changed by −0.023 (−0.044 to −0.003), and by −0.021 (−0.044 to −0.001) with the red inputs also removed. In the same participants, a model refitted on every measure differed from age, sex and BMI refitted the same way by +0.008 (−0.045 to +0.060).

The same participants gave different estimates in the two modes. We scored twice the 918 enrolled adults who had at least seven recordings of each kind, whether or not they had a laboratory result. With empty channels read as zeros, the estimate from recordings without infrared differed from that from recordings with it by +0.262 (+0.257 to +0.268). With them treated as missing, it differed by −0.026 (−0.031 to −0.022). The recordings with infrared came first in 900 of them, by a median of 15 days, so this comparison cannot separate mode from time (Table S22).

Between recording groups, the increment over the demographics comparator did not differ clearly (Figure S5c, Table S6). It was +0.025 (0.000 to +0.049) with infrared on in all recordings, −0.016 (−0.052 to +0.019) with it off in some, and +0.017 (+0.002 to +0.033) with it off in all. Balanced on age, sex, BMI, test type and days from the draw, it was +0.025 (+0.002 to +0.050) with infrared on in all recordings and −0.003 (−0.023 to +0.018) with it off in some or all. The difference was −0.028 (−0.061 to +0.003; Table S23). Mode was not randomized, so participants recorded in each mode may also differ in other ways.

Where infrared was on in all recordings, two mean light levels gave as much as the model. A comparator with the mean red and infrared levels exceeded the demographics comparator by +0.031 (+0.008 to +0.056) in 470 participants, and the model differed from it by 0.000 (−0.011 to +0.011). In the development cohort, the two light levels explained 77.1% of the variance of the model’s PPG component. The PPG inputs alone recovered sex with an AUC of 0.801 and age with an $R^2$ of 0.32 (Table S24). The mean infrared level fell as BMI rose, with a partial correlation of −0.22 (−0.30 to −0.13) given age and sex in the main set and −0.13 in the development holdout. Given age, sex and BMI, it remained related to HbA1c, triglycerides and HDL cholesterol in both cohorts, and the red level less so (Table S15). In the 407 participants with infrared on in all recordings, all 60 measures found in the main screen kept their sign, and 13 passed the same threshold.

The light level of a channel is the mean raw detector count of a recording, and a participant’s light level is its mean over the pooled recordings. To check this definition, we compared it with an independent implementation of the steady level, taken as each participant’s median over recordings. In 6,336 development participants, the Spearman correlation between the two was 0.98 for green, 0.98 for red and 0.99 for infrared light.

We then held the mean green, red and infrared light levels fixed in the partial correlations of the model’s PPG component with the blood markers (Figure 5c, Table S16). In the development holdout, the correlation with HbA1c fell from +0.19 to +0.06 (−0.01 to +0.12), and it was +0.07 (+0.01 to +0.13) with heart rate also held fixed. In main-set participants with infrared on in all recordings, it fell from +0.17 to +0.04 (−0.06 to +0.14), and to +0.01 (−0.09 to +0.11) with heart rate also held fixed. With light levels and heart rate held fixed, the development holdout kept +0.12 (+0.06 to +0.18) with triglycerides and −0.10 (−0.16 to −0.04) with HDL cholesterol. The main set gave −0.01 (−0.11 to +0.09) and −0.03 (−0.13 to +0.07).

As a variant, we held fixed the steady level and the perfusion index of each channel from the independent implementation, in place of our light levels. The perfusion index is the pulsatile part of the signal as a fraction of its steady level. The development holdout then gave +0.07 (0.00 to +0.13) with HbA1c, +0.15 (+0.09 to +0.20) with triglycerides and −0.15 (−0.21 to −0.09) with HDL cholesterol. Holding a light level fixed removes part of the optical signal itself, so these results locate the signal and do not show whether its origin is vascular or anatomical.

### Note S5. Comparators

The demographics comparator is given in full below.

**The demographics comparator.**

| Input | Training mean | Training SD | Training median | Coefficient |
| --- | ---: | ---: | ---: | ---: |
| Age, years | 37.09 | 10.51 | 35.17 | 0.3246 |
| Male sex (1 or 0) | 0.49 | 0.50 | 0.00 | 0.3893 |
| BMI, $kg/m^2$ | 26.84 | 5.63 | 25.87 | 0.3362 |
| Intercept | | | | −0.0873 |

The linear predictor is the intercept plus the sum of each coefficient times the standardized input, (value minus mean) divided by SD. A missing value takes the training median. Fitted on the 5,092 training participants with balanced class weights and an L2 penalty (C = 0.01).

### Note S6. Sensitivity analyses and additional results

The main set leaves out users of GLP-1 receptor agonists and glucose values whose laboratory report did not state that they were fasting. With GLP-1 users kept, the increment over the demographics comparator was +0.012 (−0.004 to +0.027; 1,102 participants). With glucose values counted whether or not their report stated fasting, it was +0.008 (−0.007 to +0.023; 1,119), and with both changes +0.007 (−0.006 to +0.020; 1,328). Without the participants who reported a previous diagnosis of prediabetes in the questionnaire, it was +0.004 (−0.016 to +0.025; 776). Table S7 gives every set.

Participants with a usable laboratory result differed from scored adults without one (Table S4). We therefore weighted the main set so that participants with a result resembled all scored adults (Note S1).

The weights were stabilized inverse probabilities of having a usable result, truncated at the 1st and 99th percentiles. The probabilities came from a logistic model of age and BMI as splines, sex, missing BMI and usable nights. The model also included the estimate, any recording without infrared, family history, reported prediabetes and waist size. After weighting, every standardized difference between the two groups was below 0.1 (Figure S7), and the increment was +0.010 (−0.005 to +0.025; Table S25). With the selection model refitted in every bootstrap resample, it was +0.010 (−0.006 to +0.026; Table S26).

The model exceeded a demographics comparator refitted without a penalty by +0.010 (−0.006 to +0.027), and one with waist band and family history of diabetes added by +0.006 (−0.017 to +0.028; Table S27). With results drawn up to 90 days after scoring also counted, the increment was +0.006 (−0.010 to +0.023) in 976 participants (Table S28). With development participants added back, it was +0.011 (−0.004 to +0.026) in 1,105 (Table S29).

At the operating point fixed on training data, the model's sensitivity and specificity were 71.3% and 52.3% in men, and 19.1% and 96.1% in women. In the 1,326 participants with recordings and a laboratory result, estimates rebuilt from recordings agreed with the stored estimates (Spearman correlation 0.994). Table S30 gives likelihood-based measures of the information that the PPG component adds. Fasting insulin was available for 218 participants. It was related to heart rate (+0.16, +0.03 to +0.29) and not clearly to the PPG component (+0.04, −0.09 to +0.18).

Among per-recording measures, 40 of 215 pulse measures and 20 of 215 recording measures were associated with HbA1c. The largest partial correlation was −0.16 (−0.23 to −0.09). One measure had been singled out beforehand, the interval from the pulse peak to the first shoulder on its falling limb. It ranked 4th (−0.14, −0.21 to −0.07), and its correlation was −0.09 with heart rate held fixed. Recording metadata alone did not classify the outcome (AUC 0.502, 0.458 to 0.542). Multimedia Appendix 2 lists every measure.

We repeated the screen in the development cohort, in the 4,733 people with an HbA1c on record. Their recordings were the ones the model was developed on, up to 60 spread over a person's history. The measures were computed by the same code as in the study. Of 429 measures tested, 275 were associated with HbA1c at a false discovery rate of 5%, and 274 with heart rate also held fixed. This cohort is about six times larger, so smaller correlations pass the threshold, and the largest was 0.15 in absolute value. Of the 60 measures found in the main set, 56 kept their sign and 47 also passed the threshold, 32 of them with heart rate held fixed. Their median absolute correlation was 0.05, against 0.13 in the main set. Across all measures, the correlations in the two cohorts had a rank correlation of 0.77. The interval from the pulse peak to the first shoulder had a correlation of −0.12 (−0.15 to −0.09), and −0.11 with heart rate held fixed. Heart rate itself was only weakly related to HbA1c in these recordings (0.04, 0.01 to 0.07). Multimedia Appendix 3 lists every measure.

We also repeated the marker analysis in the development cohort (Table S9). The PPG component was read in the holdout only, because the weights were fitted on the training participants. Its partial correlation was +0.19 (+0.13 to +0.25) with HbA1c, +0.22 (+0.16 to +0.28) with triglycerides, −0.20 (−0.26 to −0.14) with HDL cholesterol and +0.04 (−0.02 to +0.10) with LDL cholesterol. With heart rate held fixed, its correlation with HbA1c was +0.20 (+0.14 to +0.26). Mean heart rate in these recordings was related to triglycerides (+0.15 (+0.09 to +0.21)) and to HDL cholesterol (−0.11 (−0.17 to −0.05)), and not clearly to HbA1c (+0.02 (−0.05 to +0.08)).

Table S10 gives the PPG component by level of HbA1c, triglycerides and HDL cholesterol.

For the lipid outcomes, the PPG component added more than heart rate in the development holdout. Beyond age, sex, BMI and heart rate, it raised the AUC by +0.026 (+0.009 to +0.043) for raised triglycerides. For low HDL cholesterol the gain was +0.032 (+0.010 to +0.055), and for two or more abnormalities +0.040 (+0.021 to +0.060). In the main set the same three gains were −0.004, +0.006 and +0.005, each with an interval that includes or touches zero (Table S11).

#### Note S7. Literature search

On 24 November 2026 we searched PubMed for studies that report what a wearable's signal adds to age, sex and body mass index for classifying laboratory hemoglobin A1c of 5.7% or more, with an interval for the increment. Four search strings were used. They combined terms for photoplethysmography or pulse wave, wearable, smartwatch or ring, prediabetes or glycated hemoglobin, and added value or body mass index with area under the curve. They returned 2, 33, 5 and 5 records. Two web searches with the same terms were added. No study met the description in full. One preprint, found through the web searches, compared wrist-worn devices with demographics against laboratory hemoglobin A1c and gave no interval for the difference. Preprint servers were not searched directly, so a preprint may have been missed. The differences between a combined model and demographics that the main text quotes were computed from the AUCs reported in each paper, and none came with an interval.

On 4 December 2026 we searched for earlier reports relating the pulse waveform of a smart ring to laboratory hemoglobin A1c or lipids. Two PubMed strings combined terms for a smart ring or a ring with photoplethysmography with terms for glycated hemoglobin, prediabetes, glucose, triglycerides, cholesterol or the metabolic syndrome, and returned 47 and 6 records. A wider search of journals, preprints, conference abstracts, trial registries, patents and company pages on the same day was not exhaustive. No report from another group related a ring’s pulse signal to laboratory hemoglobin A1c, triglycerides or HDL cholesterol. The nearest were a scoping review that found three ring studies in diabetes, none of this kind (doi:10.1007/s40200-026-02027-x); a study of ring-measured sleep and activity against blood lipids and glucose (doi:10.1111/sms.14710); studies of ring heart rate against self-reported diabetes or sensor glucose; and a prototype ring that compared photoplethysmography in 25 people with diabetes and 21 without (doi:10.3390/s24247882). One study estimated vascular age from a ring’s pulse waveform during sleep and examined no blood marker (doi:10.1371/journal.pdig.0001329). Outside rings, a population study compared pulse wave features from overnight finger oximetry across 3,997 people grouped by glycemic status (doi:10.1016/j.sleep.2024.08.016). A study of a wrist-worn device related resting heart rate variability to hemoglobin A1c and triglycerides in adults with type 1 diabetes (doi:10.3390/s25237147). Our own earlier reports related estimates built on the ring’s overnight heart rate, and not the pulse waveform, to laboratory glucose and lipid markers, and one is cited in the main text. Several registered studies pair a ring with these laboratory tests and had posted no results. A report in press or a conference abstract may have been missed.

### Note S8. Development of the model

The model was developed on 6,366 people who had at least seven ring recordings and a laboratory result on record, and Figure S1 shows how they were selected. Their median age was 35.2 years (interquartile range 29.2 to 43.3), 51.3% were women, and their median body mass index was 25.9 $kg/m^2$. The recordings were made during sleep, with a median of 271.0 recordings a person, of which up to 60 were pooled. The nearest recording lay a median of 17.5 days from the laboratory draw. The 344,558 usable recordings fell on a median of 50 dates a person (interquartile range 18 to 60) and spanned a median of 150 days (29 to 293). All held green, red and infrared light.

The cohort was split into 5,092 training participants (1,591 raised, 31.2%) and 1,274 holdout participants (380 raised, 29.8%).

In repeated cross-validation on the training participants (5 folds, 25 repeats, with inputs reselected inside each fold), the model exceeded the demographics comparator by a mean of +0.011 in AUC, and by more than zero in 94% of the 125 folds. The penalty strength was fixed beforehand from tuning on all training participants, so this figure is slightly optimistic. In the holdout the model reached an AUC of 0.735 (95% interval 0.703 to 0.765) and the demographics comparator 0.716 (0.685 to 0.748), a difference of +0.018 (+0.005 to +0.031). The holdout was scored more than once during development, so it is an internal estimate.

Other models were tried during development. In cross-validation on the training participants (5 folds, 25 repeats), boosted trees on the same inputs added +0.007 to age, sex and body mass index. Two self-supervised waveform models added +0.009 and +0.015 (5 folds). A model of the ring’s daily metrics (heart rate, heart rate variability, skin temperature, sleep and steps) added +0.007 in the 5,589 participants with both kinds of data (5 folds, 20 repeats). These gains and that of the model evaluated here lie within 0.01 of each other.

### Figures

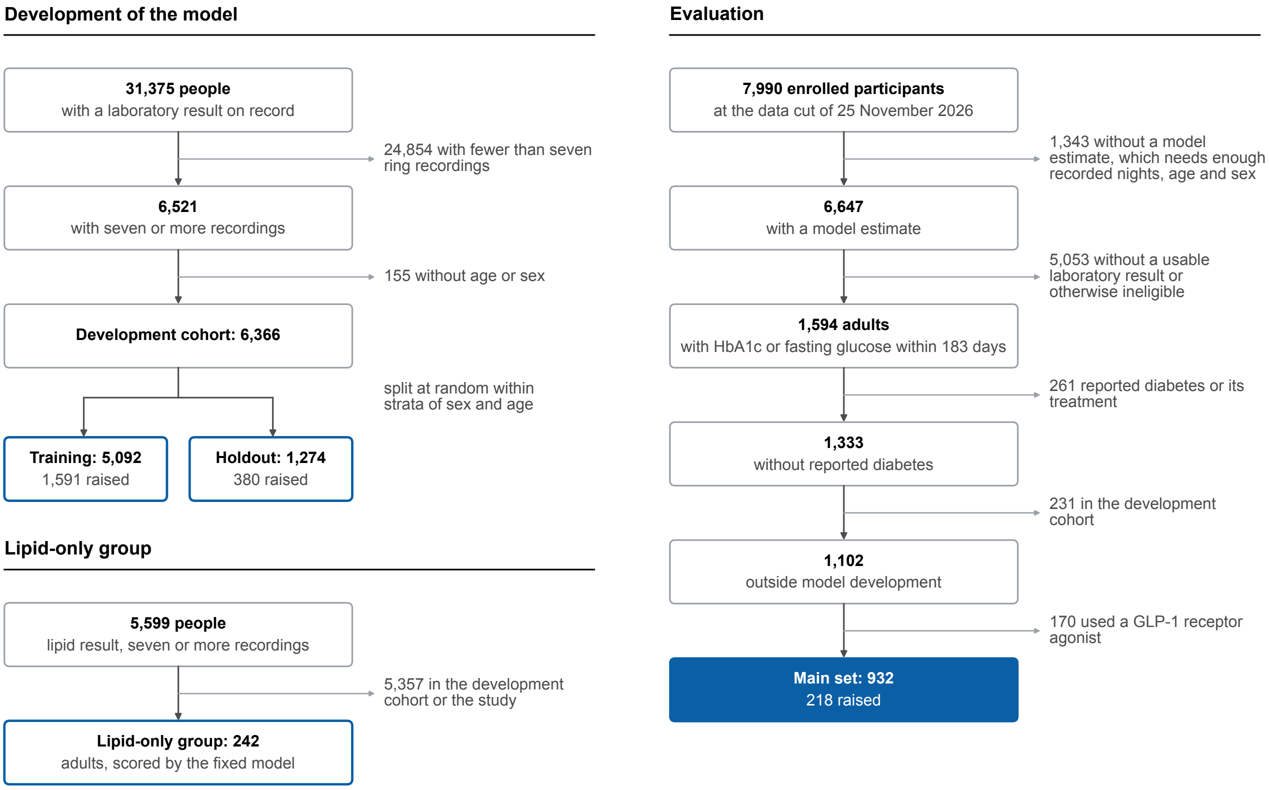


Figure S1. Participant flow. Left, the development cohort, from people with a laboratory result on record to the training and holdout sets. Below it, the lipid-only group, adults with a lipid result who were in neither the development cohort nor the study. Right, the evaluation, from adults eligible at the data cut to the main set. Eligible adults had current consent and an active enrollment and were not Ultrahuman staff. Numbers in parentheses are participants with a raised result.

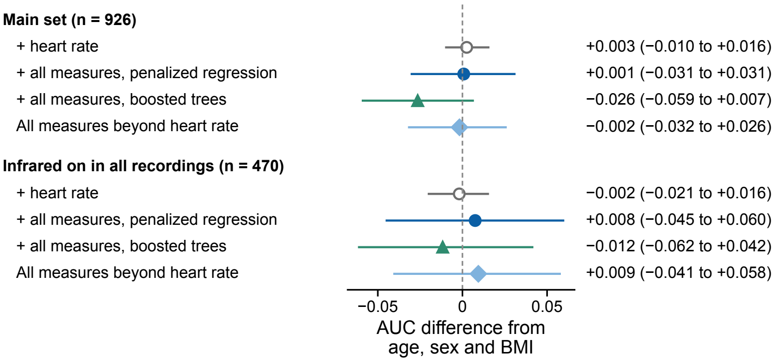


Figure S2. Models refitted to the study’s own participants. Difference in AUC from age, sex and BMI for models refitted to the main set by nested cross-validation, in participants with recordings and in those with infrared on in all recordings. Every model was refitted in the same folds, and so was the reference regression on age, sex and BMI. Bars are 95% bootstrap intervals over participants. Table S8 gives every row. Exploratory.

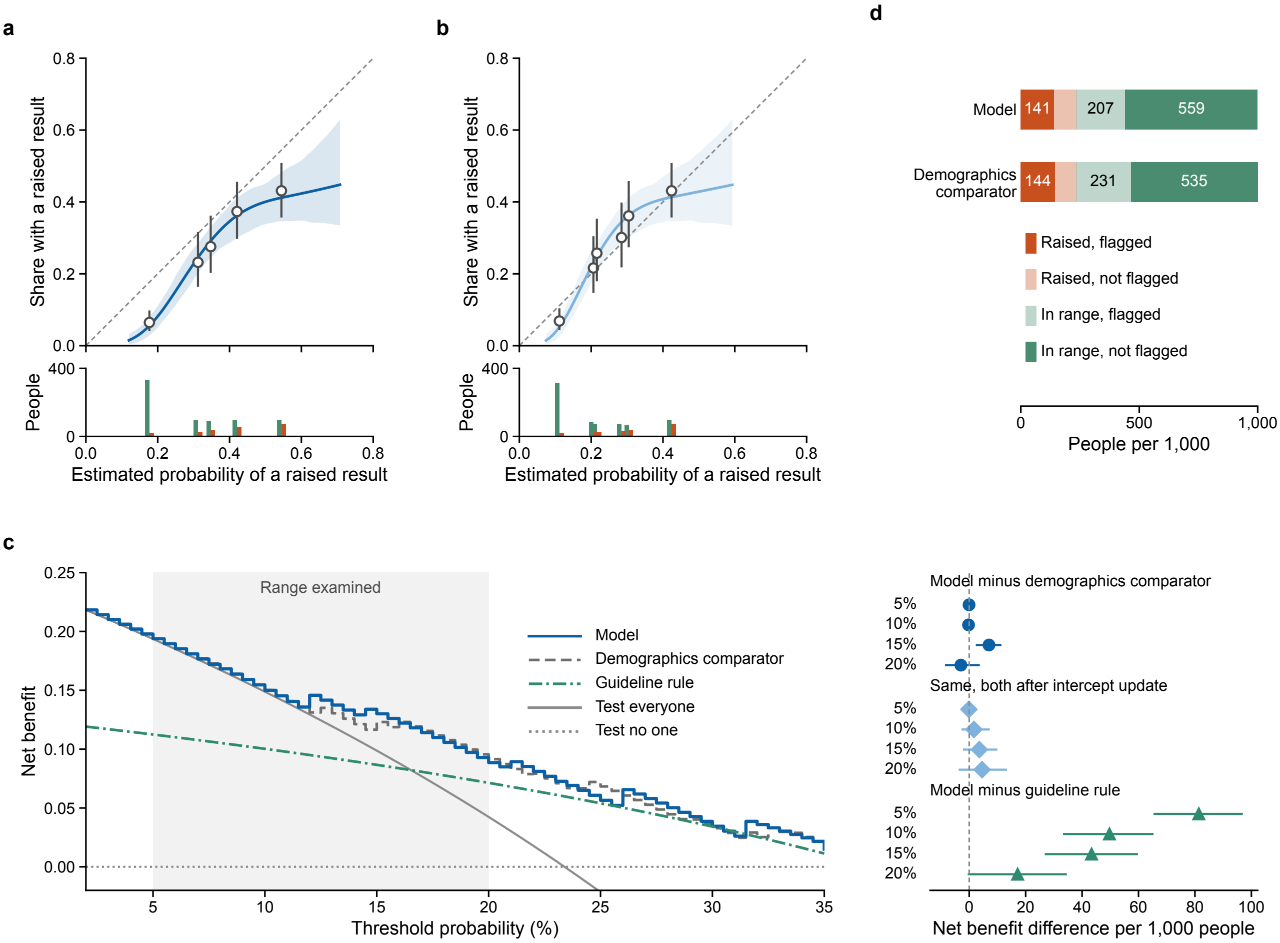


Figure S3. Calibration and net benefit in the main set. **a**, Calibration of the estimate. The line is a smoothed curve with its 95% bootstrap band. Points are the estimate's own levels, merged until each holds at least 100 participants and 20 raised results, with 95% intervals. Bars below show participants in range (green) and raised (orange) at each level. **b**, The same after a cross-fitted update of the intercept. **c**, Net benefit by threshold probability for the model, the demographics comparator, a guideline rule (adults aged 35 to 70 years with a body mass index of 25 or more), testing everyone and testing no one. Right, differences in net benefit per 1,000 people with 95% intervals. **d**, Outcomes per 1,000 people at the operating point fixed on training data at 75% specificity. There the model flagged 34.8% of the main set, with a sensitivity of 60.1% and a specificity of 73.0%. The demographics comparator at the same training specificity had a sensitivity of 61.5% and a specificity of 69.9%. Tables S31, S17 and S32 give calibration, net benefit and the operating point in full.

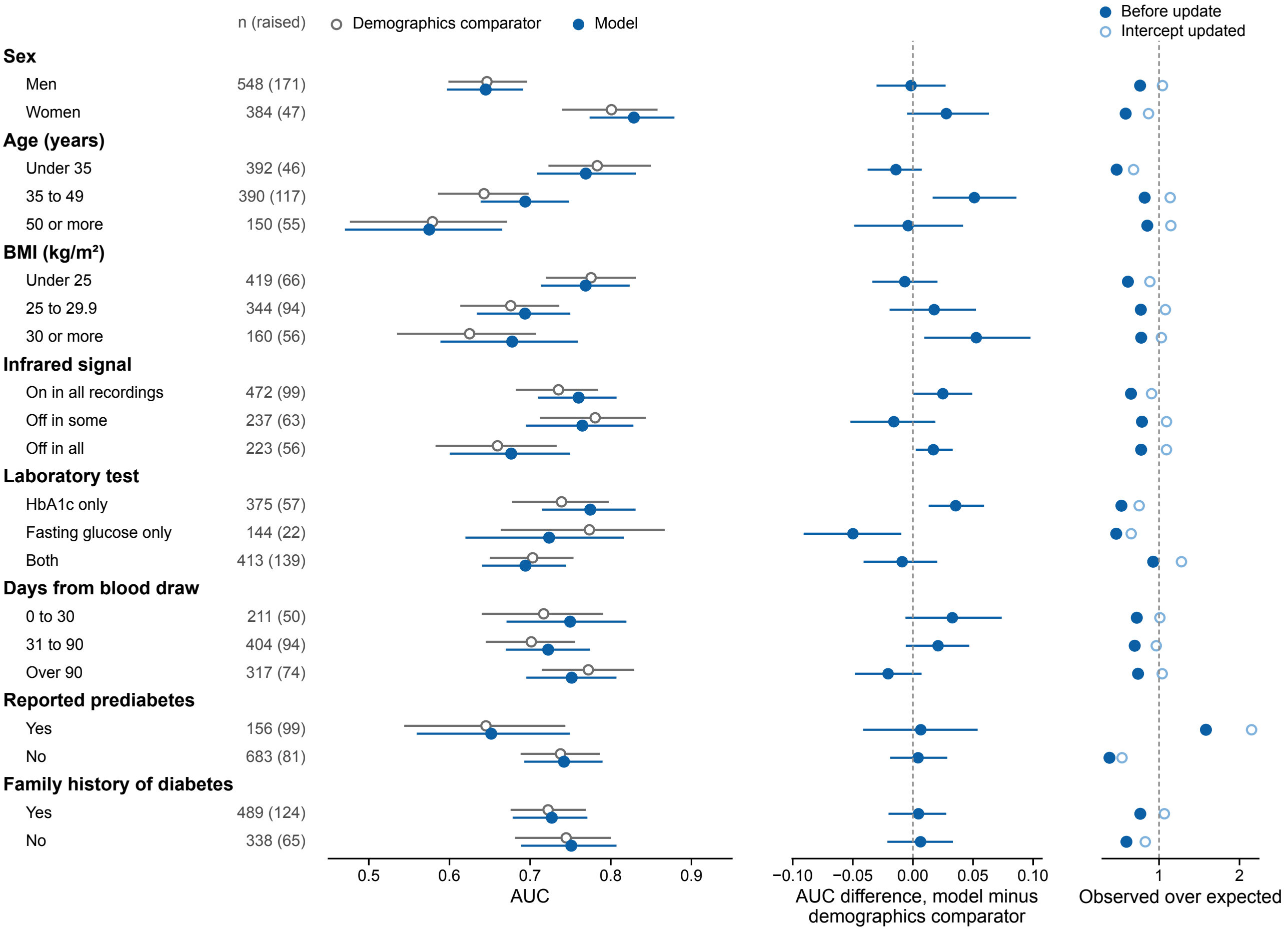



Figure S4. Subgroups of the main set. Columns give participants (raised results), the AUC of the demographics comparator (open) and of the model (filled), and their difference. The last column gives the ratio of observed to expected raised results before (filled) and after the intercept update (open). Bars are 95% bootstrap intervals. A group with fewer than 100 participants or fewer than 20 in either outcome class has no estimate. The rows of a group sum to fewer than 932 where a value was not recorded. No difference between subgroups was tested, and no adjustment was made for their number.

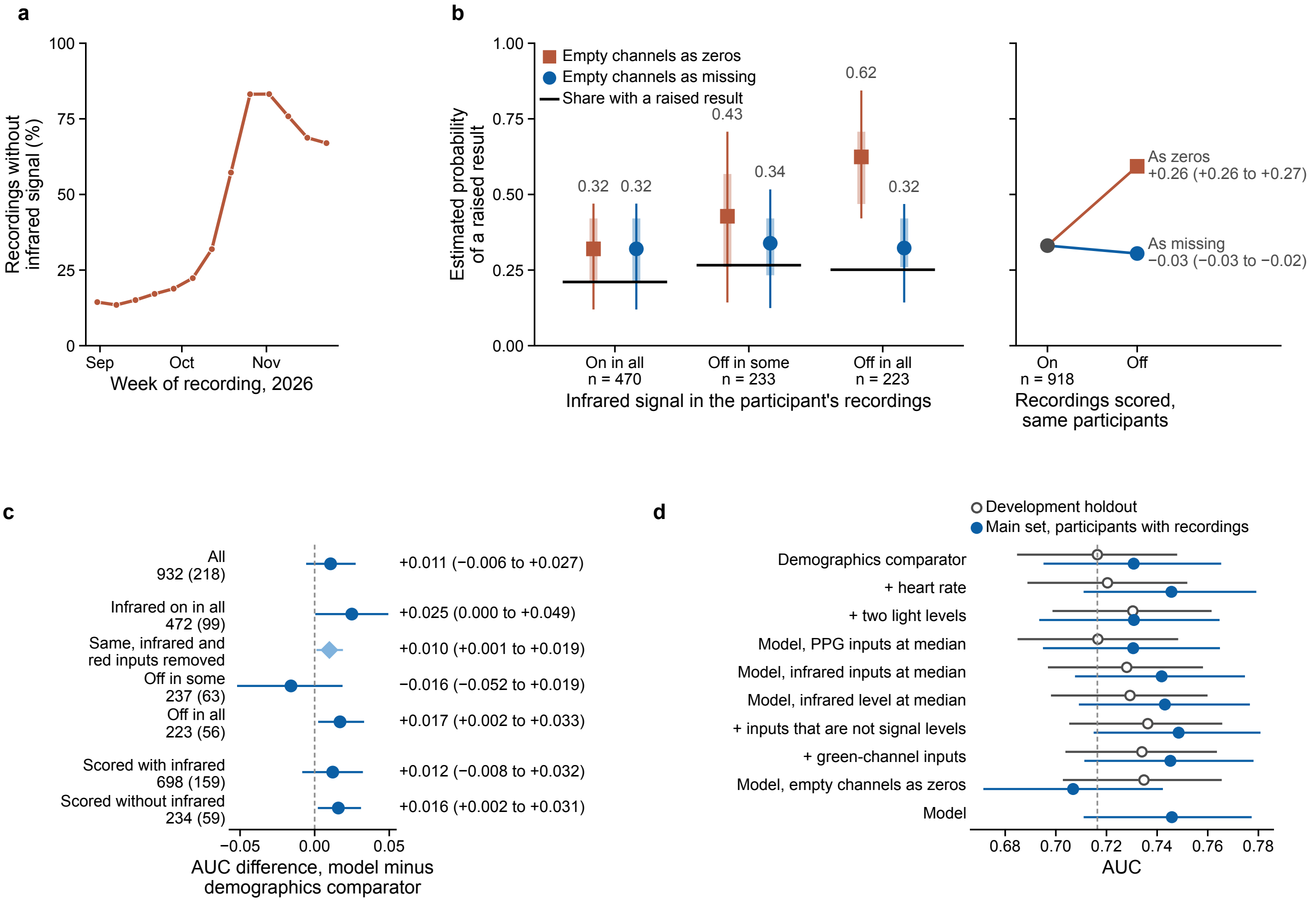


Figure S5. The light channels recorded. **a**, Share of recordings without an infrared signal, by week. **b**, Left, the estimated probability of a raised result by the infrared signal in a participant’s recordings, with empty channels read as zeros (squares) and treated as missing (circles). Markers show means, thick bars the 25th to 75th percentiles and thin bars the 10th to 90th. Horizontal lines show the share with a raised result. Right, participants recorded in both modes, scored from their recordings with and without infrared, with the paired change and its 95% interval. **c**, Difference in AUC between the model and the demographics comparator by recording group, with participants (raised results). The diamond shows the same recordings scored without their infrared and red inputs. **d**, AUC of the demographics comparator, the ablation models, and the model with empty channels read as zeros and treated as missing, in the development holdout and in the main set with recordings.

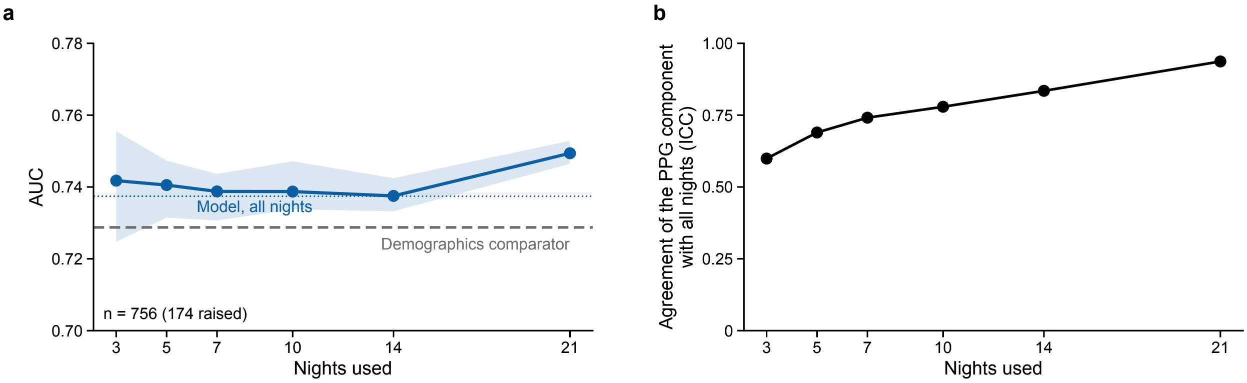


Figure S6. Nights needed. Main-set participants with recordings and at least 21 usable nights were rescored from 3 to 21 nights drawn at random, 20 draws each. **a**, AUC of the model. The band spans the draws. With 3 and 5 nights some participants had fewer than seven recordings and were not scored. **b**, Agreement of the PPG component with the component from all nights (intraclass correlation). Tables S33 and S34 give repeatability and the nights needed in full.

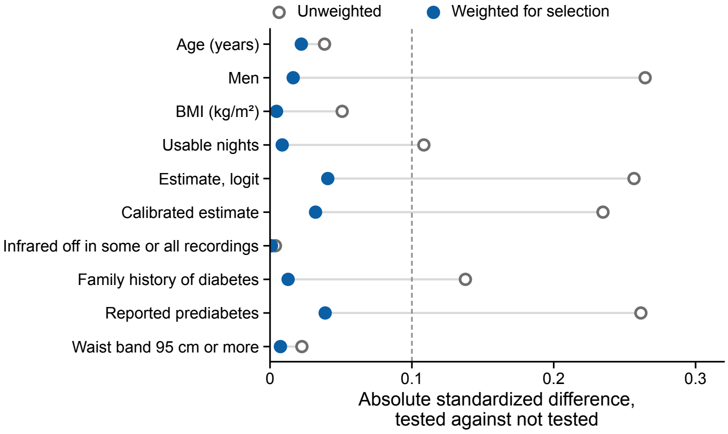


Figure S7. Selection into testing. Absolute standardized differences between scored adults with a usable laboratory result (the main set) and scored adults without one, before and after weighting by the inverse probability of having a result. The dashed line marks 0.1. Table S25 gives the weighted results.

### Tables

Names used in the tables. The main set is defined in Methods. “With recordings” means participants of the main set with at least seven recordings. The model treats an empty light channel as missing, and rows marked “empty channels read as zeros” show the model reading it as zeros instead. “Rescored” means computed by the authors from recordings, where the stored estimate was computed by the scoring system. The flexible demographics comparator uses splines of age and BMI with sex interactions. A row marked “as recorded at scoring” groups participants by the scoring path recorded when they were scored.

Table S1. The PPG inputs of the model, by family. Each input is a summary over a participant’s recordings of one per-recording measure.

| Family | Example | Selected inputs | Inputs with a non-zero weight |
| --- | --- | ---: | ---: |
| Statistics of a light channel | Signal level | 12 | 2 |
| Relations between channels | Coherence, correlation, ratio | 6 | 3 |
| Shape of the beat | Symmetry of the beat | 5 | 4 |
| Time-domain measures of the pulse | | 4 | 2 |
| Heart rate | Mean heart rate | 1 | 1 |
| Frequency-domain measures | | 1 | 0 |
| Motion | From the accelerometer | 1 | 0 |
| Total | | 30 | 12 |

Table S2. The lipid-only group: adults with a lipid result and seven or more recordings who were in neither the development cohort nor the study. The fixed model scored them unchanged. Correlations are rank partial correlations of the model’s PPG component with each lipid, given age, sex and BMI. Exploratory.

| Quantity | n | Value |
| --- | ---: | ---: |
| Age, years, median (interquartile range) | 242 | 35.0 (28.8 to 43.8) |
| BMI, $kg/m^2$, median (interquartile range) | 242 | 25.4 (22.8 to 28.7) |
| Women, number (%) | 242 | 132 (54.5) |
| Men, number (%) | 242 | 110 (45.5) |
| PPG component and triglycerides, partial correlation (95% CI) | 232 | +0.15 (+0.02 to +0.28) |
| PPG component and HDL cholesterol, partial correlation (95% CI) | 237 | −0.12 (−0.25 to +0.01) |
| PPG component and LDL cholesterol, partial correlation (95% CI) | 238 | +0.06 (−0.06 to +0.19) |
| PPG component and total cholesterol, partial correlation (95% CI) | 167 | +0.01 (−0.15 to +0.16) |

Table S3. Other blood markers in the main set: rank partial correlation, given age, sex and BMI, with the model’s PPG component, mean overnight heart rate and the model’s estimate. The most recent value of each marker in the 183 days before the nominal scoring date. Exploratory.

| Marker | Correlated with | n | Partial correlation (95% CI) |
| --- | --- | ---: | ---: |
| HbA1c | PPG component | 774 | +0.14 (+0.07 to +0.20) |
| HbA1c | Mean overnight heart rate | 774 | +0.13 (+0.06 to +0.20) |
| HbA1c | Model’s estimate | 779 | +0.13 (+0.06 to +0.20) |

| Marker | Correlated with | n | Partial correlation (95% CI) |
| --- | --- | ---: | ---: |
| HbA1c | PPG component, heart rate held fixed | 774 | +0.08 (+0.01 to +0.15) |
| Fasting glucose | PPG component | 547 | +0.01 (−0.07 to +0.09) |
| Fasting glucose | Mean overnight heart rate | 547 | +0.11 (+0.02 to +0.19) |
| Fasting glucose | Model’s estimate | 550 | +0.04 (−0.04 to +0.13) |
| Fasting glucose | PPG component, heart rate held fixed | 547 | −0.05 (−0.13 to +0.03) |
| Fasting insulin | PPG component | 218 | +0.04 (−0.09 to +0.18) |
| Fasting insulin | Mean overnight heart rate | 218 | +0.16 (+0.03 to +0.29) |
| Fasting insulin | Model’s estimate | 219 | +0.06 (−0.08 to +0.19) |
| Fasting insulin | PPG component, heart rate held fixed | 218 | −0.04 (−0.17 to +0.10) |
| HOMA-IR | PPG component | 153 | −0.05 (−0.21 to +0.11) |
| HOMA-IR | Mean overnight heart rate | 153 | +0.02 (−0.14 to +0.18) |
| HOMA-IR | Model’s estimate | 154 | −0.01 (−0.17 to +0.15) |
| HOMA-IR | PPG component, heart rate held fixed | 153 | −0.07 (−0.23 to +0.09) |
| Triglycerides | PPG component | 770 | +0.14 (+0.07 to +0.20) |
| Triglycerides | Mean overnight heart rate | 770 | +0.19 (+0.12 to +0.25) |
| Triglycerides | Model’s estimate | 776 | +0.06 (−0.01 to +0.13) |
| Triglycerides | PPG component, heart rate held fixed | 770 | +0.05 (−0.02 to +0.12) |
| HDL cholesterol | PPG component | 764 | −0.23 (−0.30 to −0.16) |
| HDL cholesterol | Mean overnight heart rate | 764 | −0.21 (−0.28 to −0.14) |
| HDL cholesterol | Model’s estimate | 770 | −0.17 (−0.23 to −0.10) |
| HDL cholesterol | PPG component, heart rate held fixed | 764 | −0.15 (−0.21 to −0.08) |
| Triglycerides to HDL cholesterol | PPG component | 758 | +0.20 (+0.13 to +0.26) |
| Triglycerides to HDL cholesterol | Mean overnight heart rate | 758 | +0.23 (+0.16 to +0.29) |
| Triglycerides to HDL cholesterol | Model’s estimate | 764 | +0.11 (+0.04 to +0.18) |
| Triglycerides to HDL cholesterol | PPG component, heart rate held fixed | 758 | +0.10 (+0.02 to +0.17) |
| LDL cholesterol | PPG component | 762 | −0.01 (−0.09 to +0.06) |
| LDL cholesterol | Mean overnight heart rate | 762 | −0.02 (−0.09 to +0.05) |
| LDL cholesterol | Model’s estimate | 768 | −0.05 (−0.12 to +0.02) |
| LDL cholesterol | PPG component, heart rate held fixed | 762 | −0.01 (−0.08 to +0.07) |
| Total cholesterol | PPG component | 774 | −0.03 (−0.11 to +0.04) |
| Total cholesterol | Mean overnight heart rate | 774 | −0.01 (−0.09 to +0.06) |
| Total cholesterol | Model’s estimate | 780 | −0.07 (−0.14 to 0.00) |
| Total cholesterol | PPG component, heart rate held fixed | 774 | −0.03 (−0.10 to +0.04) |
| Non-HDL cholesterol | PPG component | 756 | +0.04 (−0.03 to +0.12) |
| Non-HDL cholesterol | Mean overnight heart rate | 756 | +0.05 (−0.02 to +0.12) |
| Non-HDL cholesterol | Model’s estimate | 762 | −0.01 (−0.08 to +0.06) |
| Non-HDL cholesterol | PPG component, heart rate held fixed | 756 | +0.02 (−0.05 to +0.09) |
| Uric acid | PPG component | 574 | +0.07 (−0.02 to +0.15) |
| Uric acid | Mean overnight heart rate | 574 | +0.08 (0.00 to +0.16) |
| Uric acid | Model’s estimate | 576 | +0.03 (−0.05 to +0.11) |

| Marker | Correlated with | n | Partial correlation (95% CI) |
| --- | --- | ---: | ---: |
| Uric acid | PPG component, heart rate held fixed | 574 | +0.03 (−0.05 to +0.11) |
| Gamma-glutamyl transferase | PPG component | 569 | +0.14 (+0.05 to +0.22) |
| Gamma-glutamyl transferase | Mean overnight heart rate | 569 | +0.19 (+0.11 to +0.26) |
| Gamma-glutamyl transferase | Model’s estimate | 573 | +0.12 (+0.04 to +0.20) |
| Gamma-glutamyl transferase | PPG component, heart rate held fixed | 569 | +0.05 (−0.03 to +0.14) |
| Hemoglobin | PPG component | 792 | −0.13 (−0.20 to −0.06) |
| Hemoglobin | Mean overnight heart rate | 792 | −0.09 (−0.16 to −0.02) |
| Hemoglobin | Model’s estimate | 797 | −0.05 (−0.12 to +0.02) |
| Hemoglobin | PPG component, heart rate held fixed | 792 | −0.10 (−0.17 to −0.03) |

Table S4. Selection into testing: participants in the main set against scored adults without a usable laboratory result.

| Variable | Main set | No usable result | Standardized difference | Main set, weighted | After weighting |
| --- | ---: | ---: | ---: | ---: | ---: |
| Age (years) | 38.129 | 37.685 | 0.038 | 37.940 | 0.022 |
| Men | 0.588 | 0.457 | 0.264 | 0.465 | 0.016 |
| BMI (kg/m2) | 26.246 | 25.975 | 0.051 | 25.999 | 0.005 |
| Usable nights | 25.866 | 25.277 | 0.108 | 25.323 | 0.009 |
| Estimate, logit | −0.020 | −0.204 | 0.257 | −0.174 | 0.041 |
| Calibrated estimate | 0.326 | 0.290 | 0.235 | 0.295 | 0.032 |
| Infrared off in some or all recordings | 0.494 | 0.492 | 0.004 | 0.492 | 0.001 |
| Family history of diabetes | 0.525 | 0.456 | 0.138 | 0.462 | 0.013 |
| Reported prediabetes | 0.167 | 0.082 | 0.261 | 0.094 | 0.039 |
| Waist band 95 cm or more | 0.171 | 0.162 | 0.022 | 0.165 | 0.007 |
| Fallback scoring path | 0.031 | 0.051 | −0.099 | 0.042 | −0.047 |

Table S5. Each laboratory test as its own outcome.

| Set | Model | n | Raised | AUC (95% CI) | Difference |
| --- | ---: | ---: | ---: | ---: | ---: |
| outcome: HbA1c of 5.7% or more, in people with an HbA1c | Model | 788 | 171 | 0.745 (0.706 to 0.782) | +0.021 (+0.001 to +0.040) |
| outcome: HbA1c of 5.7% or more, in people with an HbA1c | Demographics comparator | 788 | 171 | 0.724 (0.685 to 0.761) | |
| outcome: HbA1c of 5.7% or more, in people with an HbA1c | Flexible demographics comparator | 788 | 171 | 0.722 (0.682 to 0.759) | −0.002 (−0.006 to +0.002) |
| outcome: HbA1c of 5.7% or more, in people with an HbA1c | Model, PPG inputs at training median | 788 | 171 | 0.724 (0.685 to 0.761) | 0.000 (−0.001 to +0.001) |
| outcome: fasting glucose of 100 mg/dL or more, in people with a fasting glucose | Model | 557 | 87 | 0.685 (0.632 to 0.738) | −0.023 (−0.051 to +0.008) |

| Set | Model | n | Raised | AUC (95% CI) | Difference |
|---|---|---|---|---|---|
| outcome: fasting glucose of 100 mg/dL or more, in people with a fasting glucose | Demographics comparator | 557 | 87 | 0.708 (0.653 to 0.760) | |
| outcome: fasting glucose of 100 mg/dL or more, in people with a fasting glucose | Flexible demographics comparator | 557 | 87 | 0.707 (0.651 to 0.759) | −0.001 (−0.006 to +0.003) |
| outcome: fasting glucose of 100 mg/dL or more, in people with a fasting glucose | Model, PPG inputs at training median | 557 | 87 | 0.707 (0.652 to 0.759) | −0.001 (−0.002 to +0.001) |
| outcome: both tests agree (both raised against both in range) | Model | 314 | 40 | 0.763 (0.695 to 0.825) | +0.002 (−0.045 to +0.049) |
| outcome: both tests agree (both raised against both in range) | Demographics comparator | 314 | 40 | 0.761 (0.693 to 0.830) | |
| outcome: both tests agree (both raised against both in range) | Flexible demographics comparator | 314 | 40 | 0.755 (0.685 to 0.827) | −0.006 (−0.014 to +0.002) |
| outcome: both tests agree (both raised against both in range) | Model, PPG inputs at training median | 314 | 40 | 0.760 (0.691 to 0.829) | −0.001 (−0.004 to +0.002) |

Table S6. Differences between groups in the increment over the demographics comparator.

| Contrast | n, first | n, second | Difference of increments | lower | upper |
|---|---|---|---|---|---|
| Infrared on in all recordings minus off in all | 472 | 223 | 0.008 | −0.020 | 0.036 |
| Infrared on in all recordings minus off in some | 472 | 237 | 0.041 | −0.004 | 0.084 |
| Infrared on in all recordings minus the rest | 472 | 460 | 0.024 | −0.009 | 0.058 |
| scored with infrared minus scored without (as recorded at scoring) | 698 | 234 | −0.004 | −0.029 | 0.022 |
| women minus men | 384 | 548 | 0.029 | −0.011 | 0.073 |

Table S7. Discrimination in every set. Differences are from the demographics comparator unless the set names another reference.

| Set | Model | n | Raised | AUC (95% CI) | Difference from the demographics comparator | Sex-adjusted |
|---|---|---|---|---|---|---|
| Main set | Model | 932 | 218 | 0.740 (0.706 to 0.773) | +0.011 (−0.006 to +0.027) | +0.005 (−0.018 to +0.030) |
| Main set | Demographics comparator | 932 | 218 | 0.729 (0.694 to 0.761) | | |
| Main set | Flexible demographics comparator | 932 | 218 | 0.728 (0.693 to 0.760) | −0.001 (−0.005 to +0.002) | 0.000 (−0.003 to +0.003) |
| Main set | Model, PPG inputs at training median | 932 | 218 | 0.729 (0.694 to 0.761) | 0.000 (−0.001 to +0.001) | 0.000 (−0.001 to +0.001) |
| Main set, model against the flexible demographics comparator | Model | 932 | 218 | 0.740 (0.706 to 0.773) | +0.012 (−0.005 to +0.030) | +0.005 (−0.019 to +0.031) |
| Main set, model against its own demographic part | Model | 932 | 218 | 0.740 (0.706 to 0.773) | +0.011 (−0.006 to +0.028) | +0.005 (−0.018 to +0.030) |
| Infrared on in all recordings | Model | 472 | 99 | 0.760 (0.711 to 0.806) | +0.025 (0.000 to +0.049) | +0.024 (−0.012 to +0.059) |
| Infrared on in all recordings | Demographics comparator | 472 | 99 | 0.735 (0.684 to 0.783) | | |
| Infrared on in all recordings | Flexible demographics comparator | 472 | 99 | 0.736 (0.684 to 0.784) | 0.000 (−0.005 to +0.006) | 0.000 (−0.004 to +0.005) |
| Infrared on in all recordings | Model, PPG inputs at training median | 472 | 99 | 0.735 (0.684 to 0.783) | 0.000 (−0.001 to +0.001) | +0.001 (−0.001 to +0.002) |

| Set | Model | n | Raised | AUC (95% CI) | Difference from the demographics comparator | Sex-adjusted |
| --- | ---: | ---: | ---: | ---: | ---: | ---: |
| Infrared off in some recordings | Model | 237 | 63 | 0.765 (0.696 to 0.827) | −0.016 (−0.052 to +0.019) | −0.035 (−0.089 to +0.017) |
| Infrared off in some recordings | Demographics comparator | 237 | 63 | 0.781 (0.714 to 0.842) | | |
| Infrared off in some recordings | Flexible demographics comparator | 237 | 63 | 0.780 (0.714 to 0.841) | 0.000 (−0.007 to +0.008) | −0.001 (−0.009 to +0.008) |
| Infrared off in some recordings | Model, PPG inputs at training median | 237 | 63 | 0.781 (0.716 to 0.843) | 0.000 (−0.002 to +0.003) | +0.001 (−0.003 to +0.005) |
| Infrared off in all recordings | Model | 223 | 56 | 0.677 (0.602 to 0.748) | +0.017 (+0.002 to +0.033) | +0.021 (+0.002 to +0.043) |
| Infrared off in all recordings | Demographics comparator | 223 | 56 | 0.660 (0.584 to 0.732) | | |
| Infrared off in all recordings | Flexible demographics comparator | 223 | 56 | 0.651 (0.578 to 0.722) | −0.008 (−0.018 to 0.000) | −0.003 (−0.011 to +0.004) |
| Infrared off in all recordings | Model, PPG inputs at training median | 223 | 56 | 0.658 (0.583 to 0.730) | −0.001 (−0.004 to +0.001) | −0.002 (−0.005 to +0.002) |
| scored with infrared (as recorded at scoring) | Model | 698 | 159 | 0.763 (0.727 to 0.801) | +0.012 (−0.008 to +0.032) | +0.005 (−0.026 to +0.037) |
| scored with infrared (as recorded at scoring) | Demographics comparator | 698 | 159 | 0.751 (0.710 to 0.788) | | |
| scored with infrared (as recorded at scoring) | Flexible demographics comparator | 698 | 159 | 0.750 (0.709 to 0.788) | −0.001 (−0.005 to +0.003) | −0.001 (−0.005 to +0.002) |
| scored with infrared (as recorded at scoring) | Model, PPG inputs at training median | 698 | 159 | 0.751 (0.710 to 0.788) | 0.000 (−0.001 to +0.001) | 0.000 (−0.001 to +0.001) |
| scored without infrared (as recorded at scoring) | Model | 234 | 59 | 0.681 (0.609 to 0.749) | +0.016 (+0.002 to +0.031) | +0.019 (+0.001 to +0.040) |
| scored without infrared (as recorded at scoring) | Demographics comparator | 234 | 59 | 0.665 (0.592 to 0.738) | | |
| scored without infrared (as recorded at scoring) | Flexible demographics comparator | 234 | 59 | 0.659 (0.586 to 0.732) | −0.006 (−0.015 to +0.002) | −0.001 (−0.008 to +0.007) |
| scored without infrared (as recorded at scoring) | Model, PPG inputs at training median | 234 | 59 | 0.664 (0.591 to 0.736) | −0.001 (−0.003 to +0.002) | −0.001 (−0.004 to +0.002) |
| men | Model | 548 | 171 | 0.645 (0.598 to 0.690) | −0.002 (−0.030 to +0.027) | |
| men | Demographics comparator | 548 | 171 | 0.646 (0.600 to 0.695) | | |
| men | Flexible demographics comparator | 548 | 171 | 0.647 (0.601 to 0.696) | +0.001 (−0.002 to +0.004) | |
| men | Model, PPG inputs at training median | 548 | 171 | 0.646 (0.600 to 0.695) | 0.000 (−0.001 to +0.001) | |
| women | Model | 384 | 47 | 0.829 (0.775 to 0.878) | +0.028 (−0.005 to +0.063) | |
| women | Demographics comparator | 384 | 47 | 0.801 (0.741 to 0.857) | | |
| women | Flexible demographics comparator | 384 | 47 | 0.797 (0.735 to 0.853) | −0.004 (−0.012 to +0.005) | |
| women | Model, PPG inputs at training median | 384 | 47 | 0.801 (0.742 to 0.857) | +0.001 (−0.001 to +0.002) | |
| HbA1c available | Model | 788 | 196 | 0.745 (0.710 to 0.780) | +0.018 (−0.001 to +0.035) | +0.016 (−0.010 to +0.041) |
| HbA1c available | Demographics comparator | 788 | 196 | 0.727 (0.689 to 0.763) | | |
| HbA1c available | Flexible demographics comparator | 788 | 196 | 0.724 (0.687 to 0.761) | −0.003 (−0.006 to +0.001) | −0.002 (−0.005 to +0.002) |
| HbA1c available | Model, PPG inputs at training median | 788 | 196 | 0.727 (0.689 to 0.764) | 0.000 (−0.001 to +0.001) | 0.000 (−0.001 to +0.001) |
| glucose available | Model | 557 | 161 | 0.702 (0.655 to 0.746) | −0.012 (−0.037 to +0.013) | −0.027 (−0.059 to +0.004) |
| glucose available | Demographics comparator | 557 | 161 | 0.714 (0.669 to 0.758) | | |
| glucose available | Flexible demographics comparator | 557 | 161 | 0.712 (0.667 to 0.757) | −0.002 (−0.005 to +0.002) | +0.001 (−0.003 to +0.005) |
| glucose available | Model, PPG inputs at training median | 557 | 161 | 0.714 (0.669 to 0.758) | 0.000 (−0.001 to +0.001) | 0.000 (−0.001 to +0.001) |
| both tests | Model | 413 | 139 | 0.694 (0.642 to 0.743) | −0.009 (−0.041 to +0.020) | −0.022 (−0.061 to +0.013) |
| both tests | Demographics comparator | 413 | 139 | 0.703 (0.651 to 0.752) | | |
| both tests | Flexible demographics comparator | 413 | 139 | 0.699 (0.647 to 0.749) | −0.004 (−0.008 to 0.000) | −0.001 (−0.006 to +0.003) |
| both tests | Model, PPG inputs at training median | 413 | 139 | 0.703 (0.651 to 0.752) | 0.000 (−0.001 to +0.001) | 0.000 (−0.001 to +0.002) |
| draw within 30 days | Model | 211 | 50 | 0.750 (0.672 to 0.818) | +0.033 (−0.006 to +0.074) | +0.041 (−0.009 to +0.094) |
| draw within 30 days | Demographics comparator | 211 | 50 | 0.717 (0.641 to 0.789) | | |
| draw within 30 days | Flexible demographics comparator | 211 | 50 | 0.719 (0.643 to 0.791) | +0.002 (−0.007 to +0.012) | +0.003 (−0.006 to +0.012) |
| draw within 30 days | Model, PPG inputs at training median | 211 | 50 | 0.717 (0.642 to 0.789) | +0.001 (−0.002 to +0.003) | +0.001 (−0.002 to +0.004) |

| Set | Model | n | Raised | AUC (95% CI) | Difference from the demographics comparator | Sex-adjusted |
| --- | --- | --- | --- | --- | --- | --- |
| draw 31 to 90 days | Model | 404 | 94 | 0.722 (0.671 to 0.773) | +0.021 (−0.006 to +0.047) | +0.014 (−0.027 to +0.053) |
| draw 31 to 90 days | Demographics comparator | 404 | 94 | 0.701 (0.646 to 0.754) | | |
| draw 31 to 90 days | Flexible demographics comparator | 404 | 94 | 0.693 (0.638 to 0.746) | −0.008 (−0.013 to −0.003) | −0.007 (−0.012 to −0.002) |
| draw 31 to 90 days | Model, PPG inputs at training median | 404 | 94 | 0.700 (0.646 to 0.753) | −0.001 (−0.002 to 0.000) | −0.001 (−0.003 to 0.000) |
| draw over 90 days | Model | 317 | 74 | 0.752 (0.697 to 0.806) | −0.021 (−0.048 to +0.007) | −0.041 (−0.081 to −0.003) |
| draw over 90 days | Demographics comparator | 317 | 74 | 0.772 (0.716 to 0.828) | | |
| draw over 90 days | Flexible demographics comparator | 317 | 74 | 0.776 (0.720 to 0.830) | +0.004 (−0.002 to +0.011) | +0.007 (+0.001 to +0.014) |
| draw over 90 days | Model, PPG inputs at training median | 317 | 74 | 0.774 (0.717 to 0.829) | +0.001 (0.000 to +0.003) | +0.003 (0.000 to +0.005) |
| draw within 90 days | Model | 615 | 144 | 0.733 (0.691 to 0.774) | +0.026 (+0.004 to +0.047) | +0.026 (−0.006 to +0.056) |
| draw within 90 days | Demographics comparator | 615 | 144 | 0.707 (0.665 to 0.749) | | |
| draw within 90 days | Flexible demographics comparator | 615 | 144 | 0.703 (0.661 to 0.746) | −0.004 (−0.008 to +0.001) | −0.003 (−0.007 to +0.001) |
| draw within 90 days | Model, PPG inputs at training median | 615 | 144 | 0.706 (0.665 to 0.748) | −0.001 (−0.002 to 0.000) | −0.001 (−0.002 to 0.000) |
| draw on or after joining | Model | 257 | 57 | 0.759 (0.693 to 0.823) | +0.035 (−0.002 to +0.073) | +0.030 (−0.019 to +0.081) |
| draw on or after joining | Demographics comparator | 257 | 57 | 0.724 (0.657 to 0.788) | | |
| draw on or after joining | Flexible demographics comparator | 257 | 57 | 0.725 (0.658 to 0.789) | +0.001 (−0.008 to +0.010) | +0.001 (−0.007 to +0.010) |
| draw on or after joining | Model, PPG inputs at training median | 257 | 57 | 0.724 (0.656 to 0.787) | −0.001 (−0.003 to +0.001) | −0.001 (−0.004 to +0.002) |
| without the fallback scoring path | Model | 903 | 212 | 0.739 (0.704 to 0.773) | +0.009 (−0.009 to +0.025) | +0.003 (−0.023 to +0.027) |
| without the fallback scoring path | Demographics comparator | 903 | 212 | 0.731 (0.696 to 0.765) | | |
| without the fallback scoring path | Flexible demographics comparator | 903 | 212 | 0.729 (0.694 to 0.763) | −0.001 (−0.005 to +0.002) | 0.000 (−0.003 to +0.003) |
| without the fallback scoring path | Model, PPG inputs at training median | 903 | 212 | 0.731 (0.696 to 0.765) | 0.000 (−0.001 to +0.001) | 0.000 (−0.001 to +0.001) |
| Scored before the scoring change | Model | 243 | 54 | 0.709 (0.639 to 0.775) | +0.030 (−0.010 to +0.071) | +0.031 (−0.024 to +0.084) |
| Scored before the scoring change | Demographics comparator | 243 | 54 | 0.679 (0.606 to 0.748) | | |
| Scored before the scoring change | Flexible demographics comparator | 243 | 54 | 0.676 (0.605 to 0.747) | −0.003 (−0.011 to +0.006) | 0.000 (−0.008 to +0.008) |
| Scored before the scoring change | Model, PPG inputs at training median | 243 | 54 | 0.679 (0.607 to 0.749) | 0.000 (−0.002 to +0.003) | +0.001 (−0.002 to +0.005) |
| Scored after the scoring change | Model | 689 | 164 | 0.750 (0.711 to 0.786) | +0.005 (−0.013 to +0.022) | −0.003 (−0.028 to +0.023) |
| Scored after the scoring change | Demographics comparator | 689 | 164 | 0.745 (0.704 to 0.781) | | |
| Scored after the scoring change | Flexible demographics comparator | 689 | 164 | 0.745 (0.704 to 0.780) | −0.001 (−0.005 to +0.003) | 0.000 (−0.003 to +0.004) |
| Scored after the scoring change | Model, PPG inputs at training median | 689 | 164 | 0.746 (0.705 to 0.781) | 0.000 (−0.001 to +0.001) | 0.000 (−0.001 to +0.002) |
| Main set without reported prediabetes | Model | 776 | 119 | 0.732 (0.690 to 0.777) | +0.004 (−0.016 to +0.025) | −0.003 (−0.032 to +0.027) |
| Main set without reported prediabetes | Demographics comparator | 776 | 119 | 0.729 (0.686 to 0.771) | | |
| Main set without reported prediabetes | Flexible demographics comparator | 776 | 119 | 0.728 (0.685 to 0.770) | −0.001 (−0.005 to +0.003) | 0.000 (−0.004 to +0.005) |
| Main set without reported prediabetes | Model, PPG inputs at training median | 776 | 119 | 0.729 (0.686 to 0.771) | 0.000 (−0.001 to +0.001) | 0.000 (−0.001 to +0.001) |
| Main set without reported prediabetes or unsure | Model | 683 | 81 | 0.742 (0.694 to 0.788) | +0.004 (−0.019 to +0.029) | −0.005 (−0.039 to +0.030) |
| Main set without reported prediabetes or unsure | Demographics comparator | 683 | 81 | 0.738 (0.690 to 0.785) | | |
| Main set without reported prediabetes or unsure | Flexible demographics comparator | 683 | 81 | 0.736 (0.688 to 0.784) | −0.001 (−0.005 to +0.003) | −0.001 (−0.005 to +0.004) |
| Main set without reported prediabetes or unsure | Model, PPG inputs at training median | 683 | 81 | 0.738 (0.690 to 0.785) | 0.000 (−0.001 to +0.001) | 0.000 (−0.002 to +0.001) |
| wider set: labelled tests, GLP-1 users kept | Model | 1,102 | 247 | 0.732 (0.701 to 0.763) | +0.012 (−0.004 to +0.027) | +0.010 (−0.012 to +0.032) |
| wider set: labelled tests, GLP-1 users kept | Demographics comparator | 1,102 | 247 | 0.720 (0.688 to 0.751) | | |
| wider set: labelled tests, GLP-1 users kept | Flexible demographics comparator | 1,102 | 247 | 0.719 (0.686 to 0.750) | −0.001 (−0.005 to +0.002) | 0.000 (−0.003 to +0.003) |
| wider set: labelled tests, GLP-1 users kept | Model, PPG inputs at training median | 1,102 | 247 | 0.720 (0.688 to 0.751) | 0.000 (−0.001 to 0.000) | 0.000 (−0.001 to +0.001) |

| Set | Model | n | Raised | AUC (95% CI) | Difference from the demographics comparator | Sex-adjusted |
|---|---|---|---|---|---|---|
| wider set: any glucose, without GLP-1 users | Model | 1,119 | 271 | 0.704 (0.669 to 0.736) | +0.008 (−0.007 to +0.023) | −0.001 (−0.022 to +0.020) |
| wider set: any glucose, without GLP-1 users | Demographics comparator | 1,119 | 271 | 0.696 (0.663 to 0.729) | | |
| wider set: any glucose, without GLP-1 users | Flexible demographics comparator | 1,119 | 271 | 0.695 (0.662 to 0.727) | −0.001 (−0.004 to +0.002) | +0.001 (−0.002 to +0.004) |
| wider set: any glucose, without GLP-1 users | Model, PPG inputs at training median | 1,119 | 271 | 0.696 (0.662 to 0.728) | 0.000 (−0.001 to 0.000) | 0.000 (−0.001 to +0.001) |
| wider set: everyone with a usable result | Model | 1,328 | 305 | 0.704 (0.673 to 0.735) | +0.007 (−0.006 to +0.020) | +0.002 (−0.018 to +0.022) |
| wider set: everyone with a usable result | Demographics comparator | 1,328 | 305 | 0.698 (0.667 to 0.728) | | |
| wider set: everyone with a usable result | Flexible demographics comparator | 1,328 | 305 | 0.697 (0.666 to 0.727) | −0.001 (−0.004 to +0.002) | +0.001 (−0.002 to +0.003) |
| wider set: everyone with a usable result | Model, PPG inputs at training median | 1,328 | 305 | 0.697 (0.667 to 0.728) | 0.000 (−0.001 to 0.000) | 0.000 (−0.001 to +0.001) |
| GLP-1 users with labelled tests | Model | 170 | 29 | 0.703 (0.608 to 0.787) | +0.022 (−0.012 to +0.060) | |
| GLP-1 users with labelled tests | Demographics comparator | 170 | 29 | 0.681 (0.583 to 0.767) | | |
| GLP-1 users with labelled tests | Flexible demographics comparator | 170 | 29 | 0.683 (0.585 to 0.769) | +0.002 (−0.009 to +0.014) | |
| GLP-1 users with labelled tests | Model, PPG inputs at training median | 170 | 29 | 0.680 (0.581 to 0.767) | −0.001 (−0.005 to +0.003) | |
| Reported diabetes or its treatment | Model | 217 | 136 | 0.689 (0.614 to 0.763) | +0.018 (−0.018 to +0.053) | |
| Reported diabetes or its treatment | Demographics comparator | 217 | 136 | 0.671 (0.592 to 0.747) | | |
| Reported diabetes or its treatment | Flexible demographics comparator | 217 | 136 | 0.669 (0.592 to 0.745) | −0.002 (−0.012 to +0.007) | |
| Reported diabetes or its treatment | Model, PPG inputs at training median | 217 | 136 | 0.674 (0.594 to 0.750) | +0.002 (0.000 to +0.005) | |

Table S8. Models refitted to the study’s own participants by nested cross-validation (5 folds, 10 repeats). Inputs are each participant’s medians of the screened per-recording measures. The comparators are refitted in the same folds. Intervals resample participants over the out-of-fold predictions and do not include the variation from refitting. Exploratory.

| Set | Quantity | Model | Minus | n | Raised | Estimate (95% CI) |
|---|---|---|---|---|---|---|
| main set with recordings | AUC | age, sex and BMI | | 926 | 217 | 0.722 (0.687 to 0.756) |
| main set with recordings | AUC | age, sex, BMI and heart rate | | 926 | 217 | 0.725 (0.691 to 0.756) |
| main set with recordings | AUC | age, sex, BMI and all measures (penalized regression) | | 926 | 217 | 0.723 (0.688 to 0.755) |
| main set with recordings | AUC | age, sex and BMI (boosted trees) | | 926 | 217 | 0.642 (0.607 to 0.675) |
| main set with recordings | AUC | age, sex, BMI and all measures (boosted trees) | | 926 | 217 | 0.696 (0.661 to 0.727) |
| main set with recordings | AUC | model under evaluation | | 926 | 217 | 0.742 (0.708 to 0.774) |
| main set with recordings | difference in AUC | age, sex, BMI and heart rate | age, sex and BMI | 926 | 217 | +0.003 (−0.010 to +0.016) |
| main set with recordings | difference in AUC | age, sex, BMI and all measures (penalized regression) | age, sex and BMI | 926 | 217 | +0.001 (−0.031 to +0.031) |
| main set with recordings | difference in AUC | age, sex, BMI and all measures (penalized regression) | age, sex, BMI and heart rate | 926 | 217 | −0.002 (−0.032 to +0.026) |
| main set with recordings | difference in AUC | age, sex, BMI and all measures (boosted trees) | age, sex and BMI (boosted trees) | 926 | 217 | +0.054 (+0.018 to +0.089) |
| main set with recordings | difference in AUC | age, sex, BMI and all measures (boosted trees) | age, sex and BMI | 926 | 217 | −0.026 (−0.059 to +0.007) |
| main set with recordings | difference in AUC | model under evaluation | age, sex and BMI | 926 | 217 | +0.020 (+0.003 to +0.037) |
| main set with recordings | difference in AUC | age, sex, BMI and all measures (penalized regression) | model under evaluation | 926 | 217 | −0.019 (−0.048 to +0.008) |
| infrared on in all recordings | AUC | age, sex and BMI | | 470 | 99 | 0.711 (0.664 to 0.761) |
| infrared on in all recordings | AUC | age, sex, BMI and heart rate | | 470 | 99 | 0.709 (0.661 to 0.758) |
| infrared on in all recordings | AUC | age, sex, BMI and all measures (penalized regression) | | 470 | 99 | 0.719 (0.671 to 0.767) |

| Set | Quantity | Model | Minus | n | Raised | Estimate (95% CI) |
| --- | --- | --- | --- | --- | --- | --- |
| infrared on in all recordings | AUC | age, sex and BMI (boosted trees) | | 470 | 99 | 0.645 (0.596 to 0.691) |
| infrared on in all recordings | AUC | age, sex, BMI and all measures (boosted trees) | | 470 | 99 | 0.700 (0.652 to 0.745) |
| infrared on in all recordings | AUC | model under evaluation | | 470 | 99 | 0.761 (0.715 to 0.808) |
| infrared on in all recordings | difference in AUC | age, sex, BMI and heart rate | age, sex and BMI | 470 | 99 | −0.002 (−0.021 to +0.016) |
| infrared on in all recordings | difference in AUC | age, sex, BMI and all measures (penalized regression) | age, sex and BMI | 470 | 99 | +0.008 (−0.045 to +0.060) |
| infrared on in all recordings | difference in AUC | age, sex, BMI and all measures (penalized regression) | age, sex, BMI and heart rate | 470 | 99 | +0.009 (−0.041 to +0.058) |
| infrared on in all recordings | difference in AUC | age, sex, BMI and all measures (boosted trees) | age, sex and BMI (boosted trees) | 470 | 99 | +0.055 (+0.009 to +0.103) |
| infrared on in all recordings | difference in AUC | age, sex, BMI and all measures (boosted trees) | age, sex and BMI | 470 | 99 | −0.012 (−0.062 to +0.042) |
| infrared on in all recordings | difference in AUC | model under evaluation | age, sex and BMI | 470 | 99 | +0.050 (+0.024 to +0.080) |
| infrared on in all recordings | difference in AUC | age, sex, BMI and all measures (penalized regression) | model under evaluation | 470 | 99 | −0.043 (−0.085 to −0.001) |

Table S9. Blood markers in the development cohort: rank partial correlation, given age, sex and BMI, with the model’s PPG component and with mean heart rate. The component is shown in the holdout only, because the model’s weights were fitted on the training participants. HbA1c and glucose are the values of the development label, and lipids are the values on record for the same people. Exploratory.

| Marker | People | Correlated with | n | Partial correlation (95% CI) |
| --- | --- | --- | --- | --- |
| HbA1c | Holdout | PPG component | 940 | +0.19 (+0.13 to +0.25) |
| HbA1c | Holdout | Mean heart rate | 940 | +0.02 (−0.05 to +0.08) |
| HbA1c | Holdout | PPG component, heart rate held fixed | 940 | +0.20 (+0.14 to +0.26) |
| HbA1c | Whole cohort | Mean heart rate | 4,733 | +0.04 (+0.01 to +0.07) |
| Glucose, fasting or not | Holdout | PPG component | 1,184 | +0.08 (+0.02 to +0.13) |
| Glucose, fasting or not | Holdout | Mean heart rate | 1,184 | +0.05 (0.00 to +0.11) |
| Glucose, fasting or not | Holdout | PPG component, heart rate held fixed | 1,184 | +0.06 (+0.01 to +0.12) |
| Glucose, fasting or not | Whole cohort | Mean heart rate | 5,872 | +0.06 (+0.03 to +0.09) |
| Triglycerides | Holdout | PPG component | 1,062 | +0.22 (+0.16 to +0.28) |
| Triglycerides | Holdout | Mean heart rate | 1,062 | +0.15 (+0.09 to +0.21) |
| Triglycerides | Holdout | PPG component, heart rate held fixed | 1,062 | +0.18 (+0.12 to +0.24) |
| Triglycerides | Whole cohort | Mean heart rate | 5,284 | +0.14 (+0.12 to +0.17) |
| HDL cholesterol | Holdout | PPG component | 1,060 | −0.20 (−0.26 to −0.14) |
| HDL cholesterol | Holdout | Mean heart rate | 1,060 | −0.11 (−0.17 to −0.05) |
| HDL cholesterol | Holdout | PPG component, heart rate held fixed | 1,060 | −0.17 (−0.23 to −0.11) |
| HDL cholesterol | Whole cohort | Mean heart rate | 5,281 | −0.10 (−0.13 to −0.07) |
| LDL cholesterol | Holdout | PPG component | 1,064 | +0.04 (−0.02 to +0.10) |
| LDL cholesterol | Holdout | Mean heart rate | 1,064 | +0.03 (−0.03 to +0.09) |
| LDL cholesterol | Holdout | PPG component, heart rate held fixed | 1,064 | +0.03 (−0.03 to +0.09) |
| LDL cholesterol | Whole cohort | Mean heart rate | 5,278 | −0.02 (−0.04 to +0.01) |
| Total cholesterol | Holdout | PPG component | 842 | 0.00 (−0.06 to +0.07) |
| Total cholesterol | Holdout | Mean heart rate | 842 | +0.02 (−0.05 to +0.08) |

| Marker | People | Correlated with | n | Partial correlation (95% CI) |
|---|---|---|---|---|
| Total cholesterol | Holdout | PPG component, heart rate held fixed | 842 | 0.00 (−0.07 to +0.06) |
| Total cholesterol | Whole cohort | Mean heart rate | 4,216 | −0.02 (−0.05 to +0.01) |
| Non-HDL cholesterol | Holdout | PPG component | 836 | +0.06 (0.00 to +0.13) |
| Non-HDL cholesterol | Holdout | Mean heart rate | 836 | +0.05 (−0.02 to +0.12) |
| Non-HDL cholesterol | Holdout | PPG component, heart rate held fixed | 836 | +0.05 (−0.02 to +0.12) |
| Non-HDL cholesterol | Whole cohort | Mean heart rate | 4,192 | +0.01 (−0.02 to +0.04) |

Table S10. The model's PPG component by level of three blood markers. The component is adjusted for age, sex and BMI and scaled to a standard deviation of one within each cohort. HbA1c is grouped in fixed bands, merged where a band held fewer than 100 people, and triglycerides and HDL cholesterol in fifths. Exploratory.

| People | Marker | Level | n | Median of the marker | PPG component, SD units (95% CI) |
|---|---|---|---|---|---|
| Main set | HbA1c, % | 5.0 or less | 130 | 4.9 | −0.10 (−0.27 to +0.06) |
| Main set | HbA1c, % | 5.1 to 5.2 | 170 | 5.2 | −0.21 (−0.34 to −0.08) |
| Main set | HbA1c, % | 5.3 to 5.4 | 165 | 5.3 | −0.07 (−0.21 to +0.07) |
| Main set | HbA1c, % | 5.5 to 5.6 | 147 | 5.5 | −0.06 (−0.22 to +0.11) |
| Main set | HbA1c, % | 5.7 or more | 171 | 5.9 | +0.36 (+0.20 to +0.54) |
| Main set | Triglycerides, mg/dL | Fifth 1 | 154 | 51.2 | −0.08 (−0.23 to +0.08) |
| Main set | Triglycerides, mg/dL | Fifth 2 | 154 | 73.0 | −0.07 (−0.21 to +0.08) |
| Main set | Triglycerides, mg/dL | Fifth 3 | 154 | 95.0 | 0.00 (−0.15 to +0.17) |
| Main set | Triglycerides, mg/dL | Fifth 4 | 154 | 130.5 | +0.13 (−0.03 to +0.31) |
| Main set | Triglycerides, mg/dL | Fifth 5 | 154 | 206.5 | +0.20 (+0.04 to +0.36) |
| Main set | HDL cholesterol, mg/dL | Fifth 1 | 153 | 35.1 | +0.23 (+0.07 to +0.39) |
| Main set | HDL cholesterol, mg/dL | Fifth 2 | 153 | 42.5 | +0.19 (+0.01 to +0.36) |
| Main set | HDL cholesterol, mg/dL | Fifth 3 | 152 | 49.0 | +0.04 (−0.11 to +0.20) |
| Main set | HDL cholesterol, mg/dL | Fifth 4 | 153 | 57.0 | −0.03 (−0.18 to +0.13) |
| Main set | HDL cholesterol, mg/dL | Fifth 5 | 153 | 72.0 | −0.21 (−0.34 to −0.07) |
| Development holdout | HbA1c, % | 5.0 or less | 199 | 4.9 | −0.14 (−0.26 to −0.01) |
| Development holdout | HbA1c, % | 5.1 to 5.2 | 182 | 5.2 | −0.03 (−0.16 to +0.10) |
| Development holdout | HbA1c, % | 5.3 to 5.4 | 199 | 5.4 | −0.02 (−0.16 to +0.13) |
| Development holdout | HbA1c, % | 5.5 to 5.9 | 210 | 5.6 | +0.20 (+0.05 to +0.34) |
| Development holdout | HbA1c, % | 6.0 or more | 139 | 6.7 | +0.38 (+0.20 to +0.57) |
| Development holdout | Triglycerides, mg/dL | Fifth 1 | 213 | 43.0 | −0.13 (−0.25 to 0.00) |
| Development holdout | Triglycerides, mg/dL | Fifth 2 | 212 | 66.0 | −0.18 (−0.31 to −0.05) |
| Development holdout | Triglycerides, mg/dL | Fifth 3 | 212 | 87.0 | −0.02 (−0.15 to +0.10) |
| Development holdout | Triglycerides, mg/dL | Fifth 4 | 212 | 120.0 | +0.11 (−0.03 to +0.24) |
| Development holdout | Triglycerides, mg/dL | Fifth 5 | 213 | 196.0 | +0.43 (+0.28 to +0.59) |
| Development holdout | HDL cholesterol, mg/dL | Fifth 1 | 212 | 33.0 | +0.35 (+0.20 to +0.50) |
| Development holdout | HDL cholesterol, mg/dL | Fifth 2 | 212 | 43.0 | +0.19 (+0.05 to +0.33) |

| People | Marker | Level | n | Median of the marker | PPG component, SD units (95% CI) |
|---|---|---|---|---|---|
| Development holdout | HDL cholesterol, mg/dL | Fifth 3 | 212 | 50.6 | −0.03 (−0.16 to +0.10) |
| Development holdout | HDL cholesterol, mg/dL | Fifth 4 | 212 | 59.0 | −0.18 (−0.30 to −0.05) |
| Development holdout | HDL cholesterol, mg/dL | Fifth 5 | 212 | 76.0 | −0.15 (−0.26 to −0.05) |

Table S11. Glycemic and lipid outcomes. Each row adds the model's PPG component, mean heart rate, or the component beyond heart rate to a logistic regression on age, sex and BMI, fitted by cross-validation within the cohort (5 folds, 10 repeats). Triglycerides were raised at 150 mg/dL or more, and HDL cholesterol was low below 40 mg/dL in men and 50 mg/dL in women. Intervals resample participants over the out-of-fold predictions. Exploratory.

| People | Outcome | Added | n | With the outcome | AUC of age, sex and BMI | AUC difference (95% CI) |
|---|---|---|---|---|---|---|
| Main set | Raised HbA1c or fasting glucose | PPG component, added to age, sex and BMI | 926 | 217 | 0.728 | +0.017 (0.000 to +0.034) |
| Main set | Raised HbA1c or fasting glucose | Mean heart rate, added to age, sex and BMI | 926 | 217 | 0.728 | +0.022 (+0.005 to +0.040) |
| Main set | Raised HbA1c or fasting glucose | PPG component, added to age, sex, BMI and heart rate | 926 | 217 | 0.728 | +0.002 (−0.008 to +0.012) |
| Main set | Triglycerides of 150 mg/dL or more | PPG component, added to age, sex and BMI | 770 | 170 | 0.680 | +0.009 (−0.009 to +0.026) |
| Main set | Triglycerides of 150 mg/dL or more | Mean heart rate, added to age, sex and BMI | 770 | 170 | 0.680 | +0.029 (+0.001 to +0.056) |
| Main set | Triglycerides of 150 mg/dL or more | PPG component, added to age, sex, BMI and heart rate | 770 | 170 | 0.680 | −0.004 (−0.007 to 0.000) |
| Main set | Low HDL cholesterol | PPG component, added to age, sex and BMI | 764 | 215 | 0.683 | +0.016 (−0.003 to +0.037) |
| Main set | Low HDL cholesterol | Mean heart rate, added to age, sex and BMI | 764 | 215 | 0.683 | +0.010 (−0.012 to +0.032) |
| Main set | Low HDL cholesterol | PPG component, added to age, sex, BMI and heart rate | 764 | 215 | 0.683 | +0.006 (−0.004 to +0.016) |
| Main set | Two or more of the three | PPG component, added to age, sex and BMI | 758 | 144 | 0.706 | +0.025 (−0.002 to +0.052) |
| Main set | Two or more of the three | Mean heart rate, added to age, sex and BMI | 758 | 144 | 0.706 | +0.031 (−0.001 to +0.059) |
| Main set | Two or more of the three | PPG component, added to age, sex, BMI and heart rate | 758 | 144 | 0.706 | +0.005 (−0.007 to +0.019) |
| Development holdout | Raised HbA1c or fasting glucose | PPG component, added to age, sex and BMI | 1,274 | 380 | 0.715 | +0.017 (+0.004 to +0.029) |
| Development holdout | Raised HbA1c or fasting glucose | Mean heart rate, added to age, sex and BMI | 1,274 | 380 | 0.715 | +0.003 (−0.004 to +0.009) |
| Development holdout | Raised HbA1c or fasting glucose | PPG component, added to age, sex, BMI and heart rate | 1,274 | 380 | 0.715 | +0.013 (+0.002 to +0.023) |
| Development holdout | Triglycerides of 150 mg/dL or more | PPG component, added to age, sex and BMI | 1,062 | 202 | 0.734 | +0.041 (+0.022 to +0.061) |
| Development holdout | Triglycerides of 150 mg/dL or more | Mean heart rate, added to age, sex and BMI | 1,062 | 202 | 0.734 | +0.015 (+0.002 to +0.027) |
| Development holdout | Triglycerides of 150 mg/dL or more | PPG component, added to age, sex, BMI and heart rate | 1,062 | 202 | 0.734 | +0.026 (+0.009 to +0.043) |
| Development holdout | Low HDL cholesterol | PPG component, added to age, sex and BMI | 1,060 | 336 | 0.619 | +0.043 (+0.017 to +0.070) |
| Development holdout | Low HDL cholesterol | Mean heart rate, added to age, sex and BMI | 1,060 | 336 | 0.619 | +0.008 (−0.010 to +0.026) |
| Development holdout | Low HDL cholesterol | PPG component, added to age, sex, BMI and heart rate | 1,060 | 336 | 0.619 | +0.032 (+0.010 to +0.055) |
| Development holdout | Two or more of the three | PPG component, added to age, sex and BMI | 1,053 | 218 | 0.725 | +0.050 (+0.029 to +0.073) |
| Development holdout | Two or more of the three | Mean heart rate, added to age, sex and BMI | 1,053 | 218 | 0.725 | +0.009 (−0.001 to +0.019) |
| Development holdout | Two or more of the three | PPG component, added to age, sex, BMI and heart rate | 1,053 | 218 | 0.725 | +0.040 (+0.021 to +0.060) |

Table S12. What carries the increment, in participants of the main set with recordings. Comparators add heart rate, the two mean light levels or the green-channel inputs to age, sex and BMI. In the masking experiment, infrared inputs, or infrared and red inputs, were removed and the same recordings scored again.

| Set | Comparison | n | Raised | AUC difference (95% CI) |
|:---|---:|---:|---:|---:|
| main set with recordings | model minus demographics plus heart rate | 926 | 217 | 0.000 (−0.015 to +0.015) |
| main set with recordings | demographics plus heart rate minus demographics comparator | 926 | 217 | +0.015 (+0.006 to +0.024) |
| main set with recordings | model minus demographics plus two light levels | 926 | 217 | +0.015 (+0.003 to +0.027) |
| main set with recordings | demographics plus two light levels minus demographics comparator | 926 | 217 | 0.000 (−0.022 to +0.021) |
| main set with recordings | model with infrared inputs removed minus model | 926 | 217 | −0.004 (−0.018 to +0.011) |
| main set with recordings | model with infrared and red inputs removed minus model | 926 | 217 | −0.003 (−0.017 to +0.012) |
| main set with recordings | model with infrared and red inputs removed minus demographics comparator | 926 | 217 | +0.012 (+0.006 to +0.019) |
| main set with recordings | age, sex, BMI and green-channel inputs minus demographics comparator | 926 | 217 | +0.014 (+0.002 to +0.025) |
| infrared on in all recordings | model minus demographics plus heart rate | 470 | 99 | +0.022 (+0.001 to +0.044) |
| infrared on in all recordings | demographics plus heart rate minus demographics comparator | 470 | 99 | +0.010 (−0.002 to +0.022) |
| infrared on in all recordings | model minus demographics plus two light levels | 470 | 99 | 0.000 (−0.011 to +0.011) |
| infrared on in all recordings | demographics plus two light levels minus demographics comparator | 470 | 99 | +0.031 (+0.008 to +0.056) |
| infrared on in all recordings | model with infrared inputs removed minus model | 470 | 99 | −0.023 (−0.044 to −0.003) |
| infrared on in all recordings | model with infrared and red inputs removed minus model | 470 | 99 | −0.021 (−0.044 to −0.001) |
| infrared on in all recordings | model with infrared and red inputs removed minus demographics comparator | 470 | 99 | +0.010 (+0.001 to +0.019) |
| infrared on in all recordings | age, sex, BMI and green-channel inputs minus demographics comparator | 470 | 99 | +0.015 (0.000 to +0.030) |
| infrared off in some or all recordings | model minus demographics plus heart rate | 456 | 118 | −0.017 (−0.034 to +0.001) |
| infrared off in some or all recordings | demographics plus heart rate minus demographics comparator | 456 | 118 | +0.020 (+0.006 to +0.033) |
| infrared off in some or all recordings | model minus demographics plus two light levels | 456 | 118 | +0.019 (+0.003 to +0.035) |
| infrared off in some or all recordings | demographics plus two light levels minus demographics comparator | 456 | 118 | −0.016 (−0.042 to +0.011) |
| infrared off in some or all recordings | model with infrared inputs removed minus model | 456 | 118 | +0.010 (−0.009 to +0.028) |
| infrared off in some or all recordings | model with infrared and red inputs removed minus model | 456 | 118 | +0.012 (−0.005 to +0.029) |
| infrared off in some or all recordings | model with infrared and red inputs removed minus demographics comparator | 456 | 118 | +0.015 (+0.005 to +0.026) |
| infrared off in some or all recordings | age, sex, BMI and green-channel inputs minus demographics comparator | 456 | 118 | +0.016 (−0.002 to +0.033) |

Table S13. Families of the per-recording measures in the screen. Every measure belongs to one family. The names are those printed in Figure 4b. A measure is counted as associated with HbA1c at a false discovery rate below 5%, given age, sex and BMI. The definitions of the individual measures are proprietary.

| Family | What its measures describe | Light channels | Measures tested | Associated with HbA1c |
|:---|:---|:---|---:|---:|
| *Pulse measures* | | | | |
| Pulse contour | The averaged beat: the relative timing, heights, widths and areas of its parts | green, red, infrared | 65 | 11 |
| Pulse curvature | How sharply the beat bends, from its second derivative | green, red, infrared | 38 | 8 |
| Pulse decomposition | The beat written as a sum of component waves, with their sizes and timing | green, red, infrared | 36 | 4 |
| Pulse spectrum | How the power of the pulse is spread over the heart rate frequency and its harmonics | green, red, infrared | 16 | 5 |
| Amplitude modulation | Slow changes in the size of the pulse over a recording | green, red, infrared | 12 | 1 |

| Family | What its measures describe | Light channels | Measures tested | Associated with HbA1c |
| --- | --- | --- | ---: | ---: |
| Interval variability | Variation of the interval between beats within a recording | all channels together | 12 | 2 |
| Pulse upstroke | The rising limb of the beat: its slope and its share of the beat | green, red, infrared | 12 | 2 |
| Breathing modulation | Variation of the pulse with breathing, and the breathing rate estimated from it | all channels together | 10 | 1 |
| Pulse timing | Beat interval, heart rate, number of beats and the size of the pulse, from green light | green | 8 | 5 |
| Pulsatile amplitude | The size of the pulsatile part of each light signal, absolute and as a share of the steady level | green, red, infrared | 6 | 1 |
| *Recording measures* | | | | |
| Motion | Movement and orientation of the ring during the recording, from the accelerometer | all channels together | 68 | 2 |
| Signal quality | How clean each pulse signal is: signal-to-noise ratio and the share of usable beats | green, red, infrared | 54 | 16 |
| Signal level | The steady light level of each channel and its distribution within the recording | green, red, infrared | 51 | 0 |
| Cross-channel relations | Ratios, correlations and time lags between the light channels | green, red | 19 | 1 |
| Baseline drift | Slow drift of the light level over a recording | green, red, infrared | 9 | 0 |
| Sensor quality | Checks on the recording itself, such as its length and the number of working channels | green, red | 9 | 1 |
| Low-frequency spectrum | Low-frequency power of the raw light signals | green, red, infrared | 5 | 0 |

Table S14. Screen of per-recording measures against HbA1c, by family.

| Kind | Family | Measures | q below 0.05 | Largest absolute r |
| --- | --- | ---: | ---: | ---: |
| pulse | optical pulsatile amplitude | 6 | 1 | 0.127 |
| pulse | peripheral pulsatile amplitude modulation | 12 | 1 | 0.108 |
| pulse | pulse interval variability | 12 | 2 | 0.130 |
| pulse | pulse spectral shape | 16 | 5 | 0.119 |
| pulse | pulse timing and amplitude | 8 | 5 | 0.136 |
| pulse | pulse wave contour | 65 | 11 | 0.156 |
| pulse | pulse wave curvature | 38 | 8 | 0.158 |
| pulse | pulse wave decomposition | 36 | 4 | 0.156 |
| pulse | pulse wave upstroke | 12 | 2 | 0.164 |
| pulse | respiratory modulation | 10 | 1 | 0.107 |
| recording | cross wavelength optical relationship | 19 | 1 | 0.113 |
| recording | motion and sensor context | 68 | 2 | 0.108 |
| recording | raw optical low frequency spectrum | 5 | 0 | 0.077 |
| recording | sensor baseline drift | 9 | 0 | 0.091 |
| recording | sensor level and distribution | 51 | 0 | 0.093 |
| recording | sensor quality | 9 | 1 | 0.100 |
| recording | signal quality | 54 | 16 | 0.144 |

Table S15. Red and infrared light levels: rank partial correlation of each participant's mean light level, the model's PPG component and mean heart rate with BMI, given age and sex, and with three blood markers, given age, sex and BMI. Main-set rows use participants with infrared on in all recordings. Exploratory.

| People | Measure | Correlated with | n | Partial correlation (95% CI) |
| --- | ---: | ---: | ---: | ---: |
| Main set | Mean infrared level | BMI | 467 | −0.22 (−0.30 to −0.13) |
| Main set | Mean infrared level | HbA1c | 407 | −0.17 (−0.27 to −0.08) |
| Main set | Mean infrared level | Triglycerides | 385 | −0.13 (−0.23 to −0.03) |
| Main set | Mean infrared level | HDL cholesterol | 381 | +0.24 (+0.14 to +0.33) |
| Main set | Mean red level | BMI | 467 | −0.12 (−0.21 to −0.03) |
| Main set | Mean red level | HbA1c | 407 | −0.09 (−0.19 to 0.00) |
| Main set | Mean red level | Triglycerides | 385 | 0.00 (−0.10 to +0.10) |
| Main set | Mean red level | HDL cholesterol | 381 | +0.03 (−0.07 to +0.13) |
| Main set | PPG component | BMI | 467 | +0.24 (+0.15 to +0.32) |
| Main set | PPG component | HbA1c | 407 | +0.17 (+0.07 to +0.26) |
| Main set | PPG component | Triglycerides | 385 | +0.17 (+0.07 to +0.27) |
| Main set | PPG component | HDL cholesterol | 381 | −0.26 (−0.35 to −0.17) |
| Main set | Mean heart rate | BMI | 467 | +0.21 (+0.12 to +0.30) |
| Main set | Mean heart rate | HbA1c | 407 | +0.11 (+0.01 to +0.20) |
| Main set | Mean heart rate | Triglycerides | 385 | +0.21 (+0.12 to +0.31) |
| Main set | Mean heart rate | HDL cholesterol | 381 | −0.18 (−0.28 to −0.08) |
| Development holdout | Mean infrared level | BMI | 1,263 | −0.13 (−0.18 to −0.07) |
| Development holdout | Mean infrared level | HbA1c | 940 | −0.19 (−0.25 to −0.13) |
| Development holdout | Mean infrared level | Triglycerides | 1,062 | −0.16 (−0.22 to −0.10) |
| Development holdout | Mean infrared level | HDL cholesterol | 1,060 | +0.15 (+0.09 to +0.21) |
| Development holdout | Mean red level | BMI | 1,263 | −0.07 (−0.13 to −0.02) |
| Development holdout | Mean red level | HbA1c | 940 | −0.08 (−0.14 to −0.02) |
| Development holdout | Mean red level | Triglycerides | 1,062 | −0.08 (−0.14 to −0.02) |
| Development holdout | Mean red level | HDL cholesterol | 1,060 | +0.02 (−0.04 to +0.08) |
| Development holdout | PPG component | BMI | 1,263 | +0.15 (+0.09 to +0.20) |
| Development holdout | PPG component | HbA1c | 940 | +0.19 (+0.13 to +0.25) |
| Development holdout | PPG component | Triglycerides | 1,062 | +0.22 (+0.16 to +0.28) |
| Development holdout | PPG component | HDL cholesterol | 1,060 | −0.20 (−0.26 to −0.14) |
| Development holdout | Mean heart rate | BMI | 1,263 | +0.23 (+0.18 to +0.29) |
| Development holdout | Mean heart rate | HbA1c | 940 | +0.02 (−0.05 to +0.08) |
| Development holdout | Mean heart rate | Triglycerides | 1,062 | +0.15 (+0.09 to +0.21) |
| Development holdout | Mean heart rate | HDL cholesterol | 1,060 | −0.11 (−0.17 to −0.05) |

Table S16. The model's PPG component and six blood markers with the light levels held fixed: rank partial correlation of the component with each marker under three adjustments. The light levels are each participant's mean green, red and infrared level, and heart rate is the mean overnight heart rate. The last adjustment, in the development holdout only, replaces the light levels with the steady level and perfusion index of each channel from an independent implementation. Main-set rows use participants with infrared on in all recordings. Exploratory.

| People | Marker | Held fixed | n | Partial correlation (95% CI) |
|---|---|---|---|---|
| Development holdout | HbA1c | Age, sex and BMI | 940 | +0.19 (+0.13 to +0.25) |
| Development holdout | HbA1c | Age, sex, BMI and the three light levels | 940 | +0.06 (−0.01 to +0.12) |
| Development holdout | HbA1c | Age, sex, BMI, the three light levels and heart rate | 940 | +0.07 (+0.01 to +0.13) |
| Development holdout | HbA1c | Age, sex, BMI, and the steady levels and perfusion indices of the independent implementation | 940 | +0.07 (0.00 to +0.13) |
| Development holdout | Glucose, fasting or not | Age, sex and BMI | 1,184 | +0.08 (+0.02 to +0.13) |
| Development holdout | Glucose, fasting or not | Age, sex, BMI and the three light levels | 1,184 | +0.01 (−0.05 to +0.07) |
| Development holdout | Glucose, fasting or not | Age, sex, BMI, the three light levels and heart rate | 1,184 | −0.01 (−0.06 to +0.05) |
| Development holdout | Glucose, fasting or not | Age, sex, BMI, and the steady levels and perfusion indices of the independent implementation | 1,184 | 0.00 (−0.05 to +0.06) |
| Development holdout | Triglycerides | Age, sex and BMI | 1,062 | +0.22 (+0.16 to +0.28) |
| Development holdout | Triglycerides | Age, sex, BMI and the three light levels | 1,062 | +0.15 (+0.09 to +0.21) |
| Development holdout | Triglycerides | Age, sex, BMI, the three light levels and heart rate | 1,062 | +0.12 (+0.06 to +0.18) |
| Development holdout | Triglycerides | Age, sex, BMI, and the steady levels and perfusion indices of the independent implementation | 1,062 | +0.15 (+0.09 to +0.20) |
| Development holdout | HDL cholesterol | Age, sex and BMI | 1,060 | −0.20 (−0.26 to −0.14) |
| Development holdout | HDL cholesterol | Age, sex, BMI and the three light levels | 1,060 | −0.13 (−0.19 to −0.07) |
| Development holdout | HDL cholesterol | Age, sex, BMI, the three light levels and heart rate | 1,060 | −0.10 (−0.16 to −0.04) |
| Development holdout | HDL cholesterol | Age, sex, BMI, and the steady levels and perfusion indices of the independent implementation | 1,060 | −0.15 (−0.21 to −0.09) |
| Development holdout | LDL cholesterol | Age, sex and BMI | 1,064 | +0.04 (−0.02 to +0.10) |
| Development holdout | LDL cholesterol | Age, sex, BMI and the three light levels | 1,064 | +0.01 (−0.05 to +0.08) |
| Development holdout | LDL cholesterol | Age, sex, BMI, the three light levels and heart rate | 1,064 | +0.01 (−0.05 to +0.07) |
| Development holdout | LDL cholesterol | Age, sex, BMI, and the steady levels and perfusion indices of the independent implementation | 1,064 | +0.01 (−0.05 to +0.07) |
| Development holdout | Total cholesterol | Age, sex and BMI | 842 | 0.00 (−0.06 to +0.07) |
| Development holdout | Total cholesterol | Age, sex, BMI and the three light levels | 842 | +0.02 (−0.05 to +0.08) |
| Development holdout | Total cholesterol | Age, sex, BMI, the three light levels and heart rate | 842 | +0.02 (−0.05 to +0.08) |
| Development holdout | Total cholesterol | Age, sex, BMI, and the steady levels and perfusion indices of the independent implementation | 842 | +0.01 (−0.05 to +0.08) |
| Main set, infrared on in all recordings | HbA1c | Age, sex and BMI | 407 | +0.17 (+0.07 to +0.26) |
| Main set, infrared on in all recordings | HbA1c | Age, sex, BMI and the three light levels | 407 | +0.04 (−0.06 to +0.14) |
| Main set, infrared on in all recordings | HbA1c | Age, sex, BMI, the three light levels and heart rate | 407 | +0.01 (−0.09 to +0.11) |
| Main set, infrared on in all recordings | Fasting glucose | Age, sex and BMI | 278 | +0.08 (−0.03 to +0.20) |
| Main set, infrared on in all recordings | Fasting glucose | Age, sex, BMI and the three light levels | 278 | +0.01 (−0.11 to +0.13) |
| Main set, infrared on in all recordings | Fasting glucose | Age, sex, BMI, the three light levels and heart rate | 278 | −0.04 (−0.16 to +0.08) |
| Main set, infrared on in all recordings | Triglycerides | Age, sex and BMI | 385 | +0.17 (+0.07 to +0.27) |
| Main set, infrared on in all recordings | Triglycerides | Age, sex, BMI and the three light levels | 385 | +0.09 (−0.01 to +0.19) |
| Main set, infrared on in all recordings | Triglycerides | Age, sex, BMI, the three light levels and heart rate | 385 | −0.01 (−0.11 to +0.09) |
| Main set, infrared on in all recordings | HDL cholesterol | Age, sex and BMI | 381 | −0.26 (−0.35 to −0.17) |
| Main set, infrared on in all recordings | HDL cholesterol | Age, sex, BMI and the three light levels | 381 | −0.08 (−0.18 to +0.03) |

| People | Marker | Held fixed | n | Partial correlation (95% CI) |
|---|---|---|---|---|
| Main set, infrared on in all recordings | HDL cholesterol | Age, sex, BMI, the three light levels and heart rate | 381 | −0.03 (−0.13 to +0.07) |
| Main set, infrared on in all recordings | LDL cholesterol | Age, sex and BMI | 381 | −0.03 (−0.13 to +0.07) |
| Main set, infrared on in all recordings | LDL cholesterol | Age, sex, BMI and the three light levels | 381 | +0.02 (−0.08 to +0.12) |
| Main set, infrared on in all recordings | LDL cholesterol | Age, sex, BMI, the three light levels and heart rate | 381 | 0.00 (−0.11 to +0.10) |
| Main set, infrared on in all recordings | Total cholesterol | Age, sex and BMI | 388 | −0.04 (−0.14 to +0.06) |
| Main set, infrared on in all recordings | Total cholesterol | Age, sex, BMI and the three light levels | 388 | +0.04 (−0.06 to +0.14) |
| Main set, infrared on in all recordings | Total cholesterol | Age, sex, BMI, the three light levels and heart rate | 388 | +0.01 (−0.09 to +0.11) |

Table S17. Net benefit differences at the threshold probabilities examined.

| Comparison | Threshold | n | Raised | Net benefit difference | lower | upper | Per 1,000, more found |
|---|---|---|---|---|---|---|---|
| model minus demographics comparator | 0.050 | 932 | 218 | 0.000 | 0.000 | 0.000 | −0.056 |
| model minus demographics comparator | 0.100 | 932 | 218 | 0.000 | −0.001 | 0.001 | −0.238 |
| model minus demographics comparator | 0.150 | 932 | 218 | 0.007 | 0.002 | 0.011 | 7.006 |
| model minus demographics comparator | 0.200 | 932 | 218 | −0.003 | −0.009 | 0.004 | −2.951 |
| model minus guideline rule | 0.050 | 932 | 218 | 0.081 | 0.065 | 0.097 | 81.376 |
| model minus guideline rule | 0.100 | 932 | 218 | 0.050 | 0.033 | 0.065 | 49.714 |
| model minus guideline rule | 0.150 | 932 | 218 | 0.043 | 0.027 | 0.060 | 43.360 |
| model minus guideline rule | 0.200 | 932 | 218 | 0.017 | −0.001 | 0.035 | 17.167 |
| model recalibrated minus demographics comparator recalibrated | 0.050 | 932 | 218 | 0.000 | −0.001 | 0.000 | −0.113 |
| model recalibrated minus demographics comparator recalibrated | 0.100 | 932 | 218 | 0.002 | −0.003 | 0.007 | 1.669 |
| model recalibrated minus demographics comparator recalibrated | 0.150 | 932 | 218 | 0.004 | −0.002 | 0.010 | 3.598 |
| model recalibrated minus demographics comparator recalibrated | 0.200 | 932 | 218 | 0.005 | −0.004 | 0.013 | 4.560 |
| model recalibrated minus guideline rule | 0.050 | 932 | 218 | 0.082 | 0.066 | 0.097 | 81.714 |
| model recalibrated minus guideline rule | 0.100 | 932 | 218 | 0.067 | 0.050 | 0.082 | 66.643 |
| model recalibrated minus guideline rule | 0.150 | 932 | 218 | 0.048 | 0.031 | 0.065 | 48.031 |
| model recalibrated minus guideline rule | 0.200 | 932 | 218 | 0.036 | 0.017 | 0.054 | 35.944 |

Table S18. Subgroups. A group with fewer than 100 participants or 20 in either outcome class has no estimate.

| Group | Level | n | Raised | Model AUC | Demographics comparator AUC | Difference | O/E | O/E, updated |
|---|---|---|---|---|---|---|---|---|
| sex | men | 548 | 171 | 0.645 (0.598 to 0.690) | 0.646 (0.600 to 0.695) | −0.002 (−0.030 to +0.027) | 0.76 | 1.04 |
| sex | women | 384 | 47 | 0.829 (0.775 to 0.878) | 0.801 (0.741 to 0.857) | +0.028 (−0.005 to +0.063) | 0.59 | 0.87 |

| Group | Level | n | Raised | Model AUC | Demographics comparator AUC | Difference | O/E | O/E, updated |
|---|---|---|---|---|---|---|---|---|
| age | under 35 | 392 | 46 | 0.769 (0.710 to 0.830) | 0.783 (0.724 to 0.848) | −0.014 (−0.038 to +0.007) | 0.47 | 0.68 |
| age | 35 to 49 | 390 | 117 | 0.694 (0.640 to 0.747) | 0.643 (0.587 to 0.697) | +0.051 (+0.016 to +0.086) | 0.82 | 1.14 |
| age | 50 or more | 150 | 55 | 0.575 (0.472 to 0.664) | 0.579 (0.478 to 0.670) | −0.004 (−0.049 to +0.042) | 0.85 | 1.15 |
| BMI | under 25 | 419 | 66 | 0.769 (0.715 to 0.822) | 0.776 (0.721 to 0.830) | −0.007 (−0.034 to +0.020) | 0.61 | 0.89 |
| BMI | 25 to 29.9 | 344 | 94 | 0.694 (0.635 to 0.748) | 0.676 (0.615 to 0.735) | +0.018 (−0.019 to +0.052) | 0.77 | 1.08 |
| BMI | 30 or more | 160 | 56 | 0.678 (0.590 to 0.758) | 0.625 (0.536 to 0.706) | +0.053 (+0.009 to +0.098) | 0.78 | 1.03 |
| infrared | on in all recordings | 472 | 99 | 0.760 (0.711 to 0.806) | 0.735 (0.684 to 0.783) | +0.025 (0.000 to +0.049) | 0.65 | 0.91 |
| infrared | off in some | 237 | 63 | 0.765 (0.696 to 0.827) | 0.781 (0.714 to 0.842) | −0.016 (−0.052 to +0.019) | 0.79 | 1.09 |
| infrared | off in all | 223 | 56 | 0.677 (0.602 to 0.748) | 0.660 (0.584 to 0.732) | +0.017 (+0.002 to +0.033) | 0.78 | 1.09 |
| test | HbA1c only | 375 | 57 | 0.775 (0.716 to 0.829) | 0.739 (0.679 to 0.796) | +0.036 (+0.013 to +0.059) | 0.53 | 0.75 |
| test | fasting glucose only | 144 | 22 | 0.724 (0.621 to 0.815) | 0.773 (0.665 to 0.866) | −0.050 (−0.091 to −0.010) | 0.47 | 0.65 |
| test | both | 413 | 139 | 0.694 (0.642 to 0.743) | 0.703 (0.651 to 0.752) | −0.009 (−0.041 to +0.020) | 0.93 | 1.28 |
| days from draw | 0 to 30 | 211 | 50 | 0.750 (0.672 to 0.818) | 0.717 (0.641 to 0.789) | +0.033 (−0.006 to +0.074) | 0.72 | 1.01 |
| days from draw | 31 to 90 | 404 | 94 | 0.722 (0.671 to 0.773) | 0.701 (0.646 to 0.754) | +0.021 (−0.006 to +0.047) | 0.70 | 0.97 |
| days from draw | over 90 | 317 | 74 | 0.752 (0.697 to 0.806) | 0.772 (0.716 to 0.828) | −0.021 (−0.048 to +0.007) | 0.74 | 1.04 |
| reported prediabetes | yes | 156 | 99 | 0.652 (0.561 to 0.748) | 0.645 (0.545 to 0.742) | +0.007 (−0.041 to +0.054) | 1.58 | 2.15 |
| reported prediabetes | no | 683 | 81 | 0.742 (0.694 to 0.788) | 0.738 (0.690 to 0.785) | +0.004 (−0.019 to +0.029) | 0.38 | 0.54 |
| family history | yes | 489 | 124 | 0.727 (0.680 to 0.770) | 0.722 (0.677 to 0.768) | +0.005 (−0.020 to +0.028) | 0.77 | 1.07 |
| family history | no | 338 | 65 | 0.751 (0.690 to 0.806) | 0.745 (0.683 to 0.799) | +0.006 (−0.021 to +0.033) | 0.59 | 0.83 |

Table S19. Participants with a hemoglobin value.

| Set | Model | n | Raised | AUC (95% CI) | Difference |
|---|---|---|---|---|---|
| people with a hemoglobin value | Model | 804 | 194 | 0.735 (0.699 to 0.769) | +0.007 (−0.011 to +0.027) |
| people with a hemoglobin value | Demographics comparator | 804 | 194 | 0.728 (0.691 to 0.762) | |
| people with a hemoglobin value, hemoglobin added to both | Model with hemoglobin | 804 | 194 | 0.721 (0.685 to 0.757) | +0.003 (−0.015 to +0.022) |
| people with a hemoglobin value, hemoglobin added to both | Demographics comparator with hemoglobin | 804 | 194 | 0.718 (0.682 to 0.754) | |

Table S20. The main set by the infrared signal in each participant’s recordings.

| Characteristic | Main set | On in all | Off in some | Off in all |
|---|---|---|---|---|
| Participants | 932 | 472 | 237 | 223 |
| Age, years | 37.0 (30.0 to 44.0) | 36.0 (29.0 to 43.2) | 37.0 (31.0 to 44.0) | 38.0 (32.0 to 46.0) |
| Men | 548 (58.8%) | 254 (53.8%) | 152 (64.1%) | 142 (63.7%) |
| BMI, kg/m2 | 25.4 (23.0 to 28.4) | 25.3 (22.8 to 28.4) | 25.3 (23.1 to 28.2) | 25.7 (23.1 to 28.4) |

| Characteristic | Main set | On in all | Off in some | Off in all |
|---|---:|---:|---:|---:|
| Raised result | 218 (23.4%) | 99 (21.0%) | 63 (26.6%) | 56 (25.1%) |
| HbA1c available | 788 (84.5%) | 408 (86.4%) | 197 (83.1%) | 183 (82.1%) |
| HbA1c, % | 5.4 (5.1 to 5.6) | 5.3 (5.1 to 5.6) | 5.4 (5.2 to 5.6) | 5.4 (5.2 to 5.6) |
| Fasting glucose available | 557 (59.8%) | 284 (60.2%) | 144 (60.8%) | 129 (57.8%) |
| Fasting glucose, mg/dL | 89 (84 to 96) | 89 (83 to 95) | 90 (83 to 96) | 88 (84 to 97) |
| Days from blood draw to scoring | 64 (33 to 113) | 67 (33 to 114) | 72 (33 to 120) | 56 (29 to 100) |
| Blood drawn before joining | 675 (72.4%) | 347 (73.5%) | 163 (68.8%) | 165 (74.0%) |
| Reported prediabetes | 156 (16.7%) | 83 (17.6%) | 37 (15.6%) | 36 (16.1%) |
| Family history of diabetes | 489 (52.5%) | 262 (55.5%) | 116 (48.9%) | 111 (49.8%) |
| Usable nights | 28 (25 to 29) | 28 (26 to 29) | 28 (26 to 29) | 27 (20 to 29) |
| Recordings pooled | 60 (60 to 60) | 60 (60 to 60) | 60 (60 to 60) | 60 (60 to 60) |
| Infrared on in all recordings | 472 (50.6%) | 472 (100.0%) | 0 (0.0%) | 0 (0.0%) |
| Infrared off in some | 237 (25.4%) | 0 (0.0%) | 237 (100.0%) | 0 (0.0%) |
| Infrared off in all | 223 (23.9%) | 0 (0.0%) | 0 (0.0%) | 223 (100.0%) |
| Estimated probability of a raised result | 0.31 (0.21 to 0.42) | 0.31 (0.21 to 0.42) | 0.31 (0.23 to 0.42) | 0.31 (0.26 to 0.42) |

Values are counts (%) or medians (interquartile range). The last three columns split the main set by the infrared signal in each participant’s recordings.

Table S21. Recording-level models in participants with recordings: the model with empty channels treated as missing and read as zeros, the ablation models and the masking variants.

| Set | Model | n | Raised | AUC (95% CI) | Difference from the demographics comparator |
|---|---:|---:|---:|---:|---:|
| Main set, with recordings | Model, rescored | 926 | 217 | 0.746 (0.711 to 0.777) | +0.015 (−0.002 to +0.032) |
| Main set, with recordings | Model, empty channels read as zeros | 926 | 217 | 0.707 (0.672 to 0.742) | −0.024 (−0.054 to +0.006) |
| Main set, with recordings | Demographics comparator | 926 | 217 | 0.731 (0.696 to 0.765) | |
| Main set, with recordings | Flexible demographics comparator | 926 | 217 | 0.729 (0.694 to 0.764) | −0.002 (−0.005 to +0.002) |
| Main set, with recordings | Model, PPG inputs at training median | 926 | 217 | 0.731 (0.695 to 0.764) | 0.000 (−0.001 to +0.001) |
| Main set, with recordings | PPG inputs alone | 926 | 217 | 0.631 (0.591 to 0.667) | −0.100 (−0.147 to −0.051) |
| Main set, with recordings | Demographics plus heart rate | 926 | 217 | 0.746 (0.711 to 0.779) | +0.015 (+0.006 to +0.024) |
| Main set, with recordings | Demographics plus two light levels | 926 | 217 | 0.731 (0.694 to 0.764) | 0.000 (−0.022 to +0.021) |
| Main set, with recordings | Demographics plus inputs that are not signal levels | 926 | 217 | 0.749 (0.715 to 0.780) | +0.018 (+0.003 to +0.031) |
| Main set, with recordings | Demographics plus green-channel inputs | 926 | 217 | 0.745 (0.712 to 0.778) | +0.014 (+0.002 to +0.025) |
| Main set, with recordings | Model, infrared level at median | 926 | 217 | 0.743 (0.710 to 0.776) | +0.012 (+0.002 to +0.023) |
| Main set, with recordings | Model, infrared inputs at median | 926 | 217 | 0.742 (0.708 to 0.774) | +0.011 (+0.003 to +0.019) |
| Main set, with recordings | Model, red also read as missing | 926 | 217 | 0.745 (0.711 to 0.777) | +0.015 (−0.002 to +0.032) |
| Main set, with recordings | Model, infrared inputs removed | 926 | 217 | 0.742 (0.708 to 0.774) | +0.011 (+0.003 to +0.019) |
| Main set, with recordings | Model, infrared and red inputs removed | 926 | 217 | 0.743 (0.709 to 0.776) | +0.012 (+0.006 to +0.019) |
| Main set, with recordings | Model, first 14 nights | 926 | 217 | 0.743 (0.708 to 0.775) | +0.013 (−0.004 to +0.029) |
| Infrared on in all recordings (with recordings) | Model, rescored | 470 | 99 | 0.768 (0.723 to 0.814) | +0.031 (+0.008 to +0.056) |

| Set | Model | n | Raised | AUC (95% CI) | Difference from the demographics comparator |
| --- | ---: | ---: | ---: | ---: | ---: |
| Infrared on in all recordings (with recordings) | Model, empty channels read as zeros | 470 | 99 | 0.768 (0.723 to 0.814) | +0.031 (+0.008 to +0.056) |
| Infrared on in all recordings (with recordings) | Demographics comparator | 470 | 99 | 0.737 (0.689 to 0.786) | |
| Infrared on in all recordings (with recordings) | Flexible demographics comparator | 470 | 99 | 0.737 (0.690 to 0.787) | 0.000 (−0.005 to +0.005) |
| Infrared on in all recordings (with recordings) | Model, PPG inputs at training median | 470 | 99 | 0.736 (0.689 to 0.786) | 0.000 (−0.002 to +0.001) |
| Infrared on in all recordings (with recordings) | PPG inputs alone | 470 | 99 | 0.743 (0.691 to 0.792) | +0.006 (−0.059 to +0.071) |
| Infrared on in all recordings (with recordings) | Demographics plus heart rate | 470 | 99 | 0.746 (0.701 to 0.794) | +0.010 (−0.002 to +0.022) |
| Infrared on in all recordings (with recordings) | Demographics plus two light levels | 470 | 99 | 0.768 (0.723 to 0.814) | +0.031 (+0.008 to +0.056) |
| Infrared on in all recordings (with recordings) | Demographics plus inputs that are not signal levels | 470 | 99 | 0.759 (0.713 to 0.804) | +0.023 (+0.002 to +0.044) |
| Infrared on in all recordings (with recordings) | Demographics plus green-channel inputs | 470 | 99 | 0.752 (0.707 to 0.798) | +0.015 (0.000 to +0.030) |
| Infrared on in all recordings (with recordings) | Model, infrared level at median | 470 | 99 | 0.750 (0.705 to 0.798) | +0.014 (−0.001 to +0.029) |
| Infrared on in all recordings (with recordings) | Model, infrared inputs at median | 470 | 99 | 0.745 (0.699 to 0.792) | +0.008 (−0.002 to +0.019) |
| Infrared on in all recordings (with recordings) | Model, red also read as missing | 470 | 99 | 0.768 (0.723 to 0.814) | +0.031 (+0.008 to +0.056) |
| Infrared on in all recordings (with recordings) | Model, infrared inputs removed | 470 | 99 | 0.745 (0.699 to 0.792) | +0.008 (−0.002 to +0.019) |
| Infrared on in all recordings (with recordings) | Model, infrared and red inputs removed | 470 | 99 | 0.747 (0.701 to 0.794) | +0.010 (+0.001 to +0.019) |
| Infrared on in all recordings (with recordings) | Model, first 14 nights | 470 | 99 | 0.759 (0.712 to 0.805) | +0.022 (−0.001 to +0.048) |
| Infrared off in some recordings (with recordings) | Model, rescored | 233 | 62 | 0.773 (0.710 to 0.834) | −0.012 (−0.048 to +0.024) |
| Infrared off in some recordings (with recordings) | Model, empty channels read as zeros | 233 | 62 | 0.715 (0.642 to 0.785) | −0.069 (−0.128 to −0.010) |
| Infrared off in some recordings (with recordings) | Demographics comparator | 233 | 62 | 0.784 (0.721 to 0.844) | |
| Infrared off in some recordings (with recordings) | Flexible demographics comparator | 233 | 62 | 0.782 (0.718 to 0.842) | −0.002 (−0.009 to +0.006) |
| Infrared off in some recordings (with recordings) | Model, PPG inputs at training median | 233 | 62 | 0.784 (0.721 to 0.845) | 0.000 (−0.002 to +0.002) |
| Infrared off in some recordings (with recordings) | PPG inputs alone | 233 | 62 | 0.604 (0.527 to 0.681) | −0.180 (−0.269 to −0.093) |
| Infrared off in some recordings (with recordings) | Demographics plus heart rate | 233 | 62 | 0.796 (0.735 to 0.854) | +0.011 (−0.006 to +0.030) |
| Infrared off in some recordings (with recordings) | Demographics plus two light levels | 233 | 62 | 0.759 (0.694 to 0.822) | −0.025 (−0.063 to +0.013) |
| Infrared off in some recordings (with recordings) | Demographics plus inputs that are not signal levels | 233 | 62 | 0.782 (0.720 to 0.841) | −0.002 (−0.034 to +0.028) |
| Infrared off in some recordings (with recordings) | Demographics plus green-channel inputs | 233 | 62 | 0.790 (0.729 to 0.850) | +0.006 (−0.016 to +0.029) |
| Infrared off in some recordings (with recordings) | Model, infrared level at median | 233 | 62 | 0.786 (0.724 to 0.845) | +0.001 (−0.025 to +0.027) |
| Infrared off in some recordings (with recordings) | Model, infrared inputs at median | 233 | 62 | 0.791 (0.731 to 0.849) | +0.007 (−0.008 to +0.022) |
| Infrared off in some recordings (with recordings) | Model, red also read as missing | 233 | 62 | 0.769 (0.706 to 0.831) | −0.016 (−0.052 to +0.020) |
| Infrared off in some recordings (with recordings) | Model, infrared inputs removed | 233 | 62 | 0.791 (0.731 to 0.849) | +0.007 (−0.008 to +0.022) |
| Infrared off in some recordings (with recordings) | Model, infrared and red inputs removed | 233 | 62 | 0.795 (0.734 to 0.853) | +0.011 (−0.004 to +0.026) |
| Infrared off in some recordings (with recordings) | Model, first 14 nights | 233 | 62 | 0.781 (0.718 to 0.840) | −0.003 (−0.039 to +0.031) |
| Infrared off in all recordings (with recordings) | Model, rescored | 223 | 56 | 0.675 (0.599 to 0.746) | +0.016 (+0.001 to +0.032) |
| Infrared off in all recordings (with recordings) | Model, empty channels read as zeros | 223 | 56 | 0.675 (0.599 to 0.746) | +0.016 (+0.001 to +0.032) |
| Infrared off in all recordings (with recordings) | Demographics comparator | 223 | 56 | 0.660 (0.584 to 0.732) | |
| Infrared off in all recordings (with recordings) | Flexible demographics comparator | 223 | 56 | 0.651 (0.578 to 0.722) | −0.008 (−0.018 to 0.000) |
| Infrared off in all recordings (with recordings) | Model, PPG inputs at training median | 223 | 56 | 0.658 (0.583 to 0.730) | −0.001 (−0.004 to +0.001) |
| Infrared off in all recordings (with recordings) | PPG inputs alone | 223 | 56 | 0.563 (0.474 to 0.648) | −0.096 (−0.206 to +0.004) |
| Infrared off in all recordings (with recordings) | Demographics plus heart rate | 223 | 56 | 0.685 (0.609 to 0.758) | +0.025 (+0.005 to +0.047) |
| Infrared off in all recordings (with recordings) | Demographics plus two light levels | 223 | 56 | 0.660 (0.585 to 0.731) | +0.001 (−0.004 to +0.006) |
| Infrared off in all recordings (with recordings) | Demographics plus inputs that are not signal levels | 223 | 56 | 0.681 (0.605 to 0.753) | +0.021 (−0.001 to +0.044) |

| Set | Model | n | Raised | AUC (95% CI) | Difference from the demographics comparator |
|---|---|---|---|---|---|
| Infrared off in all recordings (with recordings) | Demographics plus green-channel inputs | 223 | 56 | 0.683 (0.604 to 0.754) | +0.024 (−0.002 to +0.048) |
| Infrared off in all recordings (with recordings) | Model, infrared level at median | 223 | 56 | 0.675 (0.599 to 0.746) | +0.016 (+0.001 to +0.032) |
| Infrared off in all recordings (with recordings) | Model, infrared inputs at median | 223 | 56 | 0.675 (0.599 to 0.746) | +0.016 (+0.001 to +0.032) |
| Infrared off in all recordings (with recordings) | Model, red also read as missing | 223 | 56 | 0.675 (0.599 to 0.746) | +0.016 (+0.001 to +0.032) |
| Infrared off in all recordings (with recordings) | Model, infrared inputs removed | 223 | 56 | 0.675 (0.599 to 0.746) | +0.016 (+0.001 to +0.032) |
| Infrared off in all recordings (with recordings) | Model, infrared and red inputs removed | 223 | 56 | 0.675 (0.599 to 0.746) | +0.016 (+0.001 to +0.032) |
| Infrared off in all recordings (with recordings) | Model, first 14 nights | 223 | 56 | 0.675 (0.599 to 0.746) | +0.015 (0.000 to +0.032) |
| men (with recordings) | Model, rescored | 545 | 170 | 0.655 (0.604 to 0.702) | +0.007 (−0.023 to +0.037) |
| men (with recordings) | Model, empty channels read as zeros | 545 | 170 | 0.631 (0.582 to 0.679) | −0.017 (−0.064 to +0.032) |
| men (with recordings) | Demographics comparator | 545 | 170 | 0.648 (0.599 to 0.695) | |
| men (with recordings) | Flexible demographics comparator | 545 | 170 | 0.648 (0.599 to 0.695) | 0.000 (−0.003 to +0.003) |
| men (with recordings) | Model, PPG inputs at training median | 545 | 170 | 0.648 (0.599 to 0.695) | 0.000 (−0.001 to +0.001) |
| men (with recordings) | PPG inputs alone | 545 | 170 | 0.591 (0.543 to 0.639) | −0.057 (−0.121 to +0.011) |
| men (with recordings) | Demographics plus heart rate | 545 | 170 | 0.666 (0.618 to 0.711) | +0.018 (+0.002 to +0.034) |
| men (with recordings) | Demographics plus two light levels | 545 | 170 | 0.628 (0.577 to 0.677) | −0.020 (−0.056 to +0.018) |
| men (with recordings) | Demographics plus inputs that are not signal levels | 545 | 170 | 0.662 (0.613 to 0.709) | +0.013 (−0.010 to +0.037) |
| men (with recordings) | Demographics plus green-channel inputs | 545 | 170 | 0.656 (0.608 to 0.703) | +0.008 (−0.011 to +0.028) |
| men (with recordings) | Model, infrared level at median | 545 | 170 | 0.663 (0.615 to 0.709) | +0.014 (−0.005 to +0.034) |
| men (with recordings) | Model, infrared inputs at median | 545 | 170 | 0.658 (0.609 to 0.704) | +0.010 (−0.003 to +0.023) |
| men (with recordings) | Model, red also read as missing | 545 | 170 | 0.654 (0.604 to 0.701) | +0.006 (−0.023 to +0.037) |
| men (with recordings) | Model, infrared inputs removed | 545 | 170 | 0.658 (0.609 to 0.704) | +0.010 (−0.003 to +0.023) |
| men (with recordings) | Model, infrared and red inputs removed | 545 | 170 | 0.661 (0.613 to 0.707) | +0.013 (+0.001 to +0.025) |
| women (with recordings) | Model, rescored | 381 | 47 | 0.834 (0.778 to 0.884) | +0.030 (0.000 to +0.061) |
| women (with recordings) | Model, empty channels read as zeros | 381 | 47 | 0.739 (0.675 to 0.795) | −0.065 (−0.123 to −0.009) |
| women (with recordings) | Demographics comparator | 381 | 47 | 0.804 (0.744 to 0.859) | |
| women (with recordings) | Flexible demographics comparator | 381 | 47 | 0.800 (0.741 to 0.856) | −0.004 (−0.012 to +0.004) |
| women (with recordings) | Model, PPG inputs at training median | 381 | 47 | 0.805 (0.744 to 0.859) | +0.001 (−0.001 to +0.002) |
| women (with recordings) | PPG inputs alone | 381 | 47 | 0.653 (0.583 to 0.718) | −0.151 (−0.236 to −0.065) |
| women (with recordings) | Demographics plus heart rate | 381 | 47 | 0.824 (0.765 to 0.876) | +0.020 (+0.001 to +0.039) |
| women (with recordings) | Demographics plus two light levels | 381 | 47 | 0.821 (0.760 to 0.876) | +0.017 (−0.020 to +0.057) |
| women (with recordings) | Demographics plus inputs that are not signal levels | 381 | 47 | 0.826 (0.763 to 0.880) | +0.022 (−0.007 to +0.050) |
| women (with recordings) | Demographics plus green-channel inputs | 381 | 47 | 0.828 (0.769 to 0.881) | +0.024 (+0.004 to +0.045) |
| women (with recordings) | Model, infrared level at median | 381 | 47 | 0.821 (0.763 to 0.873) | +0.017 (−0.005 to +0.039) |
| women (with recordings) | Model, infrared inputs at median | 381 | 47 | 0.822 (0.764 to 0.872) | +0.018 (+0.006 to +0.031) |
| women (with recordings) | Model, red also read as missing | 381 | 47 | 0.833 (0.777 to 0.883) | +0.029 (−0.001 to +0.060) |
| women (with recordings) | Model, infrared inputs removed | 381 | 47 | 0.822 (0.764 to 0.872) | +0.018 (+0.006 to +0.031) |
| women (with recordings) | Model, infrared and red inputs removed | 381 | 47 | 0.822 (0.763 to 0.873) | +0.018 (+0.006 to +0.031) |

Table S22. Participants recorded in both modes: the change in the estimate between recordings without and with infrared by which mode came first, and the change on the logit scale that each group of inputs carries.

| Scoring | Participants or input group | n | Change, without minus with infrared (95% CI) | Median days between the two modes |
| --- | ---: | ---: | ---: | ---: |
| Empty channels read as zeros | all | 918 | +0.262 (+0.257 to +0.268) | 15 |
| Empty channels read as zeros | recordings with infrared came first | 900 | +0.263 (+0.258 to +0.269) | 15 |
| Empty channels read as zeros | logit change from the infrared inputs | 918 | +0.772 (+0.370 to +1.044) | |
| Empty channels read as zeros | logit change from the red inputs | 918 | +0.013 (+0.007 to +0.020) | |
| Empty channels read as zeros | logit change from the green and other PPG inputs | 918 | −0.016 (−0.020 to −0.012) | |
| Empty channels treated as missing | all | 918 | −0.026 (−0.031 to −0.022) | 15 |
| Empty channels treated as missing | recordings with infrared came first | 900 | −0.025 (−0.030 to −0.021) | 15 |
| Empty channels treated as missing | logit change from the infrared inputs | 918 | −0.357 (−0.759 to −0.085) | |
| Empty channels treated as missing | logit change from the red inputs | 918 | +0.013 (+0.007 to +0.021) | |
| Empty channels treated as missing | logit change from the green and other PPG inputs | 918 | −0.016 (−0.020 to −0.012) | |

Table S23. Recording groups before and after balancing on age, sex, BMI, test type and days from the draw. The increment is the AUC of the model minus that of the demographics comparator.

| Analysis | Quantity | n | Raised | Estimate (95% CI) |
| --- | --- | ---: | ---: | ---: |
| unweighted | increment, infrared on in all recordings | 469 | 98 | +0.027 (+0.004 to +0.051) |
| unweighted | increment, infrared off in some or all | 454 | 118 | −0.001 (−0.022 to +0.021) |
| unweighted | difference between the groups | 923 | 216 | −0.027 (−0.060 to +0.004) |
| balanced | increment, infrared on in all recordings | 469 | 98 | +0.025 (+0.002 to +0.050) |
| balanced | increment, infrared off in some or all | 454 | 118 | −0.003 (−0.023 to +0.018) |
| balanced | difference between the groups | 923 | 216 | −0.028 (−0.061 to +0.003) |

Table S24. Shortcut checks that use no laboratory value, in the development cohort.

| Analysis | By or of | n | Value | Measure |
| --- | --- | ---: | ---: | ---: |
| share of the PPG component’s variance explained by | the two mean light levels | 6,366 | 0.771 | cross-fitted R squared |
| share of the PPG component’s variance explained by | age, sex and BMI | 6,366 | 0.099 | cross-fitted R squared |
| share of the PPG component’s variance explained by | light levels with age, sex and BMI | 6,366 | 0.776 | cross-fitted R squared |
| recovered from the 30 pulse inputs | age | 6,366 | 0.321 | cross-fitted R squared |
| recovered from the 30 pulse inputs | bmi | 6,366 | 0.123 | cross-fitted R squared |
| recovered from the 30 pulse inputs | sex | 6,366 | 0.801 | cross-fitted AUC |

Table S25. Results weighted for selection into testing. The interval resamples tested participants with the weights held fixed.

| Quantity | n | Raised | Estimate (95% CI) | Effective sample size |
|---|---:|---:|---:|---:|
| weighted AUC, model | 932 | 218 | 0.761 (0.724 to 0.796) | 771 |
| weighted AUC, demographics comparator | 932 | 218 | 0.751 (0.713 to 0.786) | 771 |
| weighted difference | 932 | 218 | 0.010 (−0.005 to 0.025) | 771 |

Table S26. Results weighted for selection into testing, with the selection model refitted in every bootstrap resample of tested and untested participants.

| Quantity | n | Raised | Estimate (95% CI) |
|---|---:|---:|---:|
| weighted AUC, model | 932 | 218 | 0.761 (0.726 to 0.795) |
| weighted AUC, demographics comparator | 932 | 218 | 0.751 (0.714 to 0.786) |
| weighted difference | 932 | 218 | 0.010 (−0.006 to 0.026) |

Table S27. Other comparators in the main set. The comparator without a penalty was fitted on the training participants. Waist band and family history of diabetes were added by cross-fitting in the main set, because the development cohort did not record them.

| Set | Model | n | Raised | AUC (95% CI) | Difference from the second model of the pair |
|---|---:|---:|---:|---:|---:|
| main set, comparator as specified | Model | 932 | 218 | 0.740 (0.706 to 0.773) | +0.011 (−0.006 to +0.027) |
| main set, comparator as specified | Demographics comparator | 932 | 218 | 0.729 (0.694 to 0.761) | |
| main set, comparator without a penalty | Model | 932 | 218 | 0.740 (0.706 to 0.773) | +0.010 (−0.006 to +0.027) |
| main set, comparator without a penalty | Demographics comparator without a penalty | 932 | 218 | 0.730 (0.695 to 0.762) | |
| main set, waist band and family history added to the comparator alone | Demographics comparator with waist and family history | 932 | 218 | 0.734 (0.698 to 0.768) | +0.005 (−0.012 to +0.023) |
| main set, waist band and family history added to the comparator alone | Demographics comparator | 932 | 218 | 0.729 (0.694 to 0.761) | |
| main set, waist band and family history added to both | Model with waist and family history | 932 | 218 | 0.743 (0.708 to 0.776) | +0.009 (−0.006 to +0.023) |
| main set, waist band and family history added to both | Demographics comparator with waist and family history | 932 | 218 | 0.734 (0.698 to 0.768) | |
| main set, model against the comparator with waist band and family history | Model | 932 | 218 | 0.740 (0.706 to 0.773) | +0.006 (−0.017 to +0.028) |
| main set, model against the comparator with waist band and family history | Demographics comparator with waist and family history | 932 | 218 | 0.734 (0.698 to 0.768) | |

Table S28. The reference standard with a wider window: the most recent result drawn from 183 days before to 90 days after the nominal scoring date, read from the laboratory results table.

| Set | Model | n | Raised | AUC (95% CI) | Difference from the second model of the pair |
| --- | ---: | ---: | ---: | ---: | ---: |
| results drawn from 183 days before to 90 days after the nominal scoring date | Model | 976 | 230 | 0.728 (0.693 to 0.761) | +0.006 (−0.010 to +0.023) |
| results drawn from 183 days before to 90 days after the nominal scoring date | Demographics comparator | 976 | 230 | 0.722 (0.689 to 0.755) | |
| participants whose most recent result was drawn after the nominal scoring date | Model | 112 | 31 | 0.687 (0.585 to 0.782) | −0.026 (−0.075 to +0.022) |
| participants whose most recent result was drawn after the nominal scoring date | Demographics comparator | 112 | 31 | 0.712 (0.610 to 0.802) | |
| participants whose most recent result was drawn within 30 days of the nominal scoring date, before or after | Model | 288 | 65 | 0.710 (0.642 to 0.776) | +0.007 (−0.026 to +0.041) |
| participants whose most recent result was drawn within 30 days of the nominal scoring date, before or after | Demographics comparator | 288 | 65 | 0.703 (0.634 to 0.768) | |

Table S29. Development members added back to the main set.

| Set | Model | n | Raised | AUC (95% CI) | Difference from the second model of the pair |
| --- | ---: | ---: | ---: | ---: | ---: |
| main set with development members added back | Model | 1,105 | 265 | 0.724 (0.692 to 0.754) | +0.011 (−0.004 to +0.026) |
| main set with development members added back | Demographics comparator | 1,105 | 265 | 0.713 (0.680 to 0.744) | |
| development members alone | Model | 173 | 47 | 0.647 (0.557 to 0.736) | +0.023 (−0.015 to +0.062) |
| development members alone | Demographics comparator | 173 | 47 | 0.624 (0.534 to 0.708) | |
| development training members alone | Model | 139 | 34 | 0.622 (0.513 to 0.726) | +0.021 (−0.023 to +0.065) |
| development training members alone | Demographics comparator | 139 | 34 | 0.601 (0.497 to 0.700) | |

Table S30. Added information of the PPG component over each comparator.

| Set | Reference | n | Raised | LR chi-square, reference | LR chi-square, with component | Adequacy | New information | OR per SD | lower | upper |
| --- | ---: | ---: | ---: | ---: | ---: | ---: | ---: | ---: | ---: | ---: |
| Main set | Demographics comparator | 932 | 218 | 108.982 | 127.459 | 0.855 | 0.145 | 1.421 | 1.211 | 1.667 |
| Main set | Flexible demographics comparator | 932 | 218 | 103.733 | 123.364 | 0.841 | 0.159 | 1.433 | 1.222 | 1.680 |
| Main set, with recordings | Demographics comparator | 926 | 217 | 109.568 | 132.973 | 0.824 | 0.176 | 1.482 | 1.263 | 1.739 |
| Main set, with recordings | Flexible demographics comparator | 926 | 217 | 104.286 | 128.814 | 0.810 | 0.190 | 1.493 | 1.273 | 1.751 |
| Infrared on in all recordings | Demographics comparator | 472 | 99 | 55.469 | 72.168 | 0.769 | 0.231 | 1.674 | 1.303 | 2.150 |
| Infrared on in all recordings | Flexible demographics comparator | 472 | 99 | 52.070 | 70.243 | 0.741 | 0.259 | 1.705 | 1.329 | 2.188 |

Table S31. Calibration by set and scoring, before and after recalibration.

| Set | Model | Update | n | Raised | Mean estimate | Raised share | Observed over expected | Intercept | Slope | ICI |
|---|---|---|---|---|---|---|---|---|---|---|
| Main set | Model | none | 932 | 218 | 0.326 | 0.234 | 0.72 (0.64 to 0.79) | −0.51 (−0.67 to −0.37) | 1.16 (0.91 to 1.45) | 0.092 |
| Main set | Demographics comparator | none | 932 | 218 | 0.330 | 0.234 | 0.71 (0.63 to 0.78) | −0.52 (−0.69 to −0.38) | 1.23 (1.01 to 1.49) | 0.096 |
| Main set | Flexible demographics comparator | none | 932 | 218 | 0.329 | 0.234 | 0.71 (0.63 to 0.79) | −0.52 (−0.68 to −0.37) | 1.24 (1.01 to 1.51) | 0.095 |
| Infrared on in all recordings | Model | none | 472 | 99 | 0.322 | 0.210 | 0.65 (0.55 to 0.76) | −0.65 (−0.89 to −0.43) | 1.36 (1.06 to 1.78) | 0.112 |
| Infrared on in all recordings (with recordings) | Model, empty channels read as zeros | none | 470 | 99 | 0.320 | 0.211 | 0.66 (0.55 to 0.77) | −0.63 (−0.87 to −0.41) | 1.43 (1.12 to 1.84) | 0.109 |
| Infrared on in all recordings (with recordings) | Model, rescored | none | 470 | 99 | 0.320 | 0.211 | 0.66 (0.55 to 0.77) | −0.63 (−0.87 to −0.41) | 1.43 (1.12 to 1.84) | 0.109 |
| Infrared off in some recordings | Model | none | 237 | 63 | 0.337 | 0.266 | 0.79 (0.63 to 0.94) | −0.38 (−0.70 to −0.10) | 1.14 (0.52 to 1.98) | 0.074 |
| Infrared off in some recordings (with recordings) | Model, empty channels read as zeros | none | 233 | 62 | 0.428 | 0.266 | 0.62 (0.51 to 0.74) | −0.86 (−1.16 to −0.56) | 0.88 (0.58 to 1.24) | 0.162 |
| Infrared off in some recordings (with recordings) | Model, rescored | none | 233 | 62 | 0.339 | 0.266 | 0.79 (0.64 to 0.94) | −0.39 (−0.68 to −0.09) | 1.19 (0.55 to 2.01) | 0.078 |
| Infrared off in all recordings | Model | none | 223 | 56 | 0.323 | 0.251 | 0.78 (0.61 to 0.95) | −0.38 (−0.74 to −0.08) | 0.83 (0.41 to 1.35) | 0.072 |
| Infrared off in all recordings (with recordings) | Model, empty channels read as zeros | none | 223 | 56 | 0.624 | 0.251 | 0.40 (0.31 to 0.49) | −1.81 (−2.17 to −1.49) | 0.74 (0.39 to 1.24) | 0.373 |
| Infrared off in all recordings (with recordings) | Model, rescored | none | 223 | 56 | 0.323 | 0.251 | 0.78 (0.61 to 0.95) | −0.38 (−0.74 to −0.08) | 0.83 (0.41 to 1.36) | 0.072 |
| men | Model | none | 548 | 171 | 0.408 | 0.312 | 0.76 (0.67 to 0.86) | −0.45 (−0.64 to −0.26) | 0.77 (0.37 to 1.25) | 0.096 |
| women | Model | none | 384 | 47 | 0.209 | 0.122 | 0.59 (0.44 to 0.74) | −0.68 (−1.02 to −0.40) | 1.84 (1.25 to 2.65) | 0.087 |
| Main set | Model | intercept | 932 | 218 | 0.234 | 0.234 | 1.00 (0.89 to 1.10) | 0.00 (−0.16 to 0.14) | 1.16 (0.91 to 1.45) | 0.047 |
| Main set | Model | intercept and slope | 932 | 218 | 0.234 | 0.234 | 1.00 (0.89 to 1.10) | 0.00 (−0.17 to 0.15) | 0.98 (0.77 to 1.23) | 0.044 |

Table S32. The fixed operating point, with 95% intervals.

| Rule | n | Raised | Sensitivity, % | Specificity, % | PPV, % | NPV, % | Flagged, % |
|---|---|---|---|---|---|---|---|
| model at the operating point | 932 | 218 | 60.1 (53.4 to 66.5) | 73.0 (69.9 to 76.2) | 40.4 (35.1 to 45.7) | 85.7 (83.0 to 88.3) | 34.8 |
| demographics comparator at the same training specificity | 932 | 218 | 61.5 (55.2 to 67.6) | 69.9 (66.6 to 73.3) | 38.4 (33.4 to 43.4) | 85.6 (82.7 to 88.4) | 37.4 |
| guideline rule | 932 | 218 | 52.8 (46.2 to 59.4) | 72.8 (69.8 to 76.2) | 37.2 (32.2 to 42.6) | 83.5 (80.6 to 86.3) | 33.2 |
| model at the operating point, men | 548 | 171 | 71.3 (64.4 to 78.3) | 52.3 (47.2 to 57.4) | 40.4 (35.0 to 46.0) | 80.1 (74.9 to 84.9) | 55.1 |
| model at the operating point, women | 384 | 47 | 19.1 (7.8 to 31.1) | 96.1 (93.9 to 98.2) | 40.9 (19.2 to 63.2) | 89.5 (86.1 to 92.5) | 5.7 |

Table S33. Repeatability between odd and even nights.

| Participants | Quantity | n | ICC(2,1) | Within-person SD | Between-person SD |
|---|---|---|---|---|---|
| at least 14 nights | calibrated estimate | 1,258 | 0.942 | 0.037 | 0.151 |
| at least 14 nights | PPG component (logit scale) | 1,258 | 0.695 | 0.146 | 0.243 |
| at least 14 nights, infrared on in all recordings | calibrated estimate | 618 | 0.955 | 0.033 | 0.154 |
| at least 14 nights, infrared on in all recordings | PPG component (logit scale) | 618 | 0.853 | 0.105 | 0.264 |

Table S34. Nights needed. Participants of the main set with recordings and at least 21 usable nights, rescored from nights drawn at random (20 draws). The difference is computed before rounding.

| Nights used | n | Raised | Model AUC, mean of draws | lowest draw | highest draw | Demographics comparator AUC | Model minus comparator | ICC of the PPG component with all nights | Share scored |
| --- | --- | --- | --- | --- | --- | --- | --- | --- | --- |
| all | 756 | 174 | 0.737 | | | 0.729 | +0.009 | 1.000 | 1.000 |
| 3 | 659 | 144 | 0.742 | 0.725 | 0.756 | 0.737 | +0.004 | 0.599 | 0.886 |
| 5 | 734 | 166 | 0.741 | 0.731 | 0.747 | 0.732 | +0.009 | 0.690 | 0.977 |
| 7 | 756 | 174 | 0.739 | 0.731 | 0.744 | 0.729 | +0.010 | 0.741 | 1.000 |
| 10 | 756 | 174 | 0.739 | 0.734 | 0.747 | 0.729 | +0.010 | 0.779 | 1.000 |
| 14 | 756 | 174 | 0.738 | 0.733 | 0.742 | 0.729 | +0.009 | 0.835 | 1.000 |
| 21 | 714 | 164 | 0.749 | 0.746 | 0.753 | 0.740 | +0.010 | 0.937 | 0.944 |
