## Supplementary material for "Incremental Value of Overnight Smart Ring Photoplethysmography Over Demographics for Cardiometabolic Blood Markers: Development and Evaluation Study": Multimedia Appendix 4: STROBE checklist

### Multimedia Appendix 4: STROBE checklist (cohort and cross-sectional items)

The evaluation is a cross-sectional comparison of a model’s estimate with a reference standard inside an observational cohort. TRIPOD+AI is the primary checklist. Locations are sections of the manuscript of 4 December 2026, in the format of the Journal of Medical Internet Research. Notes, figures and tables numbered with an S are in Multimedia Appendix 1. This checklist is Multimedia Appendix 4.

| Item | Topic | Where |
| --- | --- | --- |
| 1a | Design in the title or abstract | Title. Abstract, Methods |
| 1b | Informative abstract | Abstract |
| 2 | Background and rationale | Introduction, paragraphs 1 to 5 |
| 3 | Objectives | Introduction, paragraph 6. Abstract, Objective |
| 4 | Study design | Methods, Study Design. Figure 1 |
| 5 | Setting, locations and dates | Methods, Study Design. Participants |
| 6 | Eligibility and selection | Methods, Participants. Figure S1 |
| 7 | Variables: outcome, predictors, confounders | Methods, Reference Standard. Signal Processing and Model Inputs. Comparators. Note S1 |
| 8 | Data sources and measurement | Methods, Ring and Recordings. Reference Standard |
| 9 | Bias | Methods, Statistical Analysis: sex-adjusted AUC. Notes S1 and S6: weights for selection into testing. Note S4 and Table S24: shortcut checks. Discussion, Limitations |
| 10 | Study size | Methods, Missing Data, Precision and Software |
| 11 | Quantitative variables | Methods, Comparators. Notes S1 and S5 |
| 12a | Statistical methods | Methods, Statistical Analysis. Note S1 |
| 12b | Subgroups and interactions | Methods, Statistical Analysis. Note S1. Figure S4. Table S18 |
| 12c | Missing data | Methods, Missing Data, Precision and Software |
| 12d | Sampling or loss to follow-up | Not applicable: one estimate a participant |
| 12e | Sensitivity analyses | Note S6. Tables S7, S8, S19 and S25 to S30 |
| 13 | Participants at each stage, with reasons | Figure S1. Results, Participants |
| 14 | Descriptive data and missing values | Table 1. Table S4 |
| 15 | Outcome data | Results, Participants. Table 1. Table S5 |
| 16 | Main results with precision | Results, Discrimination of a Raised Glucose Marker. Figure 2. Table S7 |
| 17 | Other analyses | Results, Association of the PPG Component With Glycemic and Lipid Markers. Sources of the Signal. Calibration and Net Benefit. Subgroups, Repeatability and Recording Mode. Figures 3 and 4 |
| 18 | Key results | Discussion, Principal Findings, paragraph 1 |
| 19 | Limitations | Discussion, Limitations |
| 20 | Interpretation | Discussion, Principal Findings, paragraphs 2 to 7. Comparison With Prior Work. Conclusions |
| 21 | Generalisability | Discussion, Limitations |
| 22 | Funding and role of the funder | Funding. Conflicts of Interest |
