## Supplementary material for "Incremental Value of Overnight Smart Ring Photoplethysmography Over Demographics for Cardiometabolic Blood Markers: Development and Evaluation Study": Multimedia Appendix 5: TRIPOD+AI checklist

Development and evaluation of a prediction model. Locations are sections of the manuscript of 4 December 2026, in the format of the Journal of Medical Internet Research. Notes, figures and tables numbered with an S are in Multimedia Appendix 1. This checklist is Multimedia Appendix 5. Items marked open are not reported.

| Item | Topic | Where |
| --- | --- | --- |
| 1 | Title: development or evaluation, target population, outcome | Title. It names the measurement, the comparator and the outcome markers, and calls the study a development and evaluation study |
| 2 | Abstract | Abstract |
| 3a | Healthcare context and rationale | Introduction, paragraphs 1 and 2 |
| 3b | Target population and intended purpose of the model | Introduction, paragraphs 1 and 6. Discussion, Principal Findings, paragraph 7 |
| 3c | Known health inequalities | Discussion, Limitations, paragraph 1: skin tone and country of residence were recorded for too few participants to analyze. Introduction: open |
| 4 | Objectives | Introduction, paragraph 6. Abstract, Objective |
| 5a | Sources of data | Methods, Study Design. Participants |
| 5b | Dates of data collection | Methods, Participants. Note S8 for development |
| 6a | Study setting | Methods, Study Design. Ring and Recordings |
| 6b | Eligibility criteria | Methods, Participants. Figure S1 |
| 6c | Treatments received | Methods, Participants: reported diabetes treatment excluded, and users of a GLP-1 receptor agonist added back in a sensitivity analysis |
| 7 | Data preparation | Methods, Signal Processing and Model Inputs. Missing Data, Precision and Software. Note S1 |
| 8a | Outcome definition and assessment | Methods, Reference Standard. Note S3 |
| 8b | Outcome assessed without knowledge of the estimate | Methods, Reference Standard: the laboratory tests were the participants’ own |
| 8c | Number of outcome assessors | Not applicable: laboratory values |
| 9a | Predictors | Methods, Signal Processing and Model Inputs. Model and Scoring. Note S1. Table S1 |
| 9b | Predictors assessed without knowledge of the outcome | Methods, Study Design: laboratory values were not an input to the model |
| 9c | Number of predictor assessors | Not applicable |
| 10 | Sample size | Methods, Missing Data, Precision and Software: fixed by enrollment at the data cut, with no power calculation |
| 11 | Missing data | Methods, Missing Data, Precision and Software. Figure S1 |
| 12a | Analysis methods for the data | Methods, Statistical Analysis. Note S1 |
| 12b | Model type, building and internal validation | Methods, Model and Scoring. Note S8 |
| 12c | Heterogeneity across groups | Methods, Statistical Analysis: subgroups. Note S1. Figure S4 |
| 12d | Performance measures | Methods, Statistical Analysis. Note S1 |
| 12e | Model updating | Methods, Statistical Analysis, and Note S1: recalibration. Model and Scoring: the one change to the scoring made during enrollment. Note S4 |
| 12f | How predictions were calculated in the evaluation | Methods, Model and Scoring |
| 12g | Class imbalance methods | Methods, Comparators: balanced class weights |
| 13 | Fairness | Methods, Statistical Analysis: sex-adjusted AUC and subgroups. Discussion, Limitations, paragraph 1 |
| 14 | Model output | Methods, Model and Scoring: a calibrated estimate, and one operating point chosen in training. Table S32 |
| 15 | Differences between development | Table 1. Notes S2 and S3. Discussion, Principal Findings, paragraph 6 |

| Item | Topic | Where |
| --- | --- | --- |
| | and evaluation | |
| 16 | Ethical approval and consent | Methods, Ethical Considerations |
| 17a | Funding | Funding |
| 17b | Conflicts of interest | Conflicts of Interest |
| 17c | Protocol availability | Note S2: protocol and deviations. The protocol itself is not public |
| 17d | Registration | Methods, Ethical Considerations, and the Trial Registration line of the Abstract: CTRI/2026/08/115584 |
| 17e | Data sharing | Data Availability |
| 17f | Code sharing | Data Availability |
| 18 | Patient and public involvement | Open: none took place, and the manuscript does not say so |
| 19 | Participant flow | Results, Participants. Figure S1 |
| 20a | Participant characteristics | Table 1 |
| 20b | Comparison of development and evaluation data | Table 1. Note S8 |
| 20c | Participants and outcome events in each analysis | Every estimate is printed with its number of participants and of raised results |
| 21 | Full model | Not reported: the weights are withheld (Data Availability). Table S1 gives the inputs by family, and Note S5 gives the comparator in full |
| 22 | Model updating results | Results, Calibration and Net Benefit. Table S31 |
| 23a | Performance with intervals | Results, Discrimination of a Raised Glucose Marker. Figure 2. Table S7 |
| 23b | Heterogeneity in performance | Results, Subgroups, Repeatability and Recording Mode. Figure S4. Tables S6 and S18 |
| 24 | Results of model updating | As item 22 |
| 25 | Interpretation | Discussion, Principal Findings. Comparison With Prior Work |
| 26 | Limitations | Discussion, Limitations |
| 27a | Poor-quality or unavailable input data | Results, Subgroups, Repeatability and Recording Mode. Note S4 |
| 27b | User interaction and expertise needed | Methods, Ring and Recordings: the ring records during detected sleep, and an estimate needs 14 usable nights. The expertise needed to use the estimate is not stated: open |
| 27c | Next steps and generalisability | Discussion, Conclusions |
